# A multimodal case-control study characterizing the immune-brain axis in myalgic encephalomyelitis/chronic fatigue syndrome

**DOI:** 10.64898/2026.12.06.26369760

**Authors:** Ynse Dooms, Lixin Qiu, Iris Coppieters, Elfi Vergaelen, Stephan Claes, Melina Hehl, Koen Cuypers, Harald Engler, Kirsten Dombrowski, Kristin Verbeke, Omer Van den Bergh, Sabine Deprez, Donatienne Van Weehaeghe, Koen Van Laere, Patrick Dupont, Katleen Bogaerts, Lukas Van Oudenhove, Maaike Van Den Houte

## Abstract

**Background:** Myalgic encephalomyelitis/chronic fatigue syndrome (ME/CFS) features profound fatigue and post-exertional malaise, yet its pathophysiology remains elusive, and multisystem alterations are rarely studied jointly. We aimed to examine these alterations together in one deeply phenotyped cohort.

**Methods:** This case-control study compared 117 ME/CFS and 56 healthy participants on daily-life fatigue and stress, standardized cognitive and physical fatigue challenges, and immune, endocrine, autonomic, and brain measures, including stress-related and resting-state functional MRI, ^18^F-DPA-714 PET (subsample), and magnetic resonance spectroscopy (MRS). Analyses included univariate and multivariate models.

**Results:** Compared with healthy participants, ME/CFS participants reported greater daily-life fatigue and perceived stress, and showed steeper fatigue increases and impaired recovery up to 24 hours after fatigue challenges (ηp² ≥ 0.19). They had altered baseline cytokine profiles and lower parasympathetic tone, whereas stress-induced cortisol responses did not differ. Centrally, multivariate analyses identified stronger resting-state connectivity of the right posterior insula with default mode network hubs and altered stress-related brain patterns associated with higher negative affect. Plasma-to-brain tracer influx (PET-derived K_1_) was globally lower in ME/CFS, but translocator protein (TSPO) availability, a proxy for neuroinflammation, was not elevated. Similarly, MRS showed no group differences in neuroinflammatory markers. Exploratory analyses showed positive associations between C-reactive protein and MRS and TSPO PET neuroinflammation markers in ME/CFS.

**Conclusion:** ME/CFS involves alterations across peripheral immune, autonomic, and brain functions, although neuroinflammation was not evident at the group level, motivating future data-driven identification of pathophysiological subgroups within this cohort.

## Introduction

Individuals with myalgic encephalomyelitis/chronic fatigue syndrome (ME/CFS) suffer from severe fatigue, post-exertional malaise (PEM), and additional symptoms, such as orthostatic intolerance and memory impairment (1). Repeated healthcare visits and significant functional impairment contribute to a substantial burden (2), underscoring the need for mechanistic understanding of ME/CFS pathophysiology to optimize treatment. Emerging evidence supports a multifactorial origin of ME/CFS, but studies integrating multidisciplinary findings are sparse.

Among the diverse pathophysiological processes implicated, immune dysregulation has received particular attention due to similarities between ME/CFS symptoms and viral infections, and the frequent post-infectious onset (3, 4). Systematic reviews and meta-analyses suggest low-grade immune activation (5–8), but cytokine findings are inconsistent, with both up- and downregulation of pro-and anti-inflammatory cytokines and TGF-β.

Beyond immune abnormalities, functional differences in the hypothalamic-pituitary-adrenal (HPA) axis and clinical parallels to conditions such as Addison’s disease suggest neuroendocrine dysregulation, with hypocortisolism being the most consistently reported abnormality (9, 10). Furthermore, deviant results on upright tilt testing, sympathetic skin response tests, and heart rate variability (HRV) analyses suggest autonomic dysfunction in ME/CFS, particularly sympathetic predominance (4, 11, 12). Sustained systemic immune activation may promote neuroinflammation via the immune-brain axis (13). Neuroinflammation is consistent with the symptom profile of ME/CFS and may offer a mechanistic basis for the diagnostic term “encephalomyelitis”, although current in vivo evidence remains insufficient to substantiate this label. The current benchmark for quantifying neuroinflammation in humans is 18-kDa translocator protein (TSPO) PET, which measures availability of TSPO, expressed by, among others, microglia, reactive astrocytes, and infiltrating monocytes/macrophages (14, 15). The two small-sample prior TSPO PET studies in ME/CFS using the low-sensitivity ligand ^11^C-PK11195 yielded mixed findings: one found neuroinflammation and associations with symptom severity, while the other did not (16, 17).

Single-voxel and whole-brain magnetic resonance spectroscopy (MRS) studies have observed elevated levels of choline and decreased levels of myo-inositol in the anterior cingulate cortex (ACC) of ME/CFS participants (18, 19). These metabolites are associated with, albeit not specifically, microglia and astrocyte activation, respectively, consistent with neuroinflammation (20).

Functional MRI (fMRI) studies further corroborate central nervous system involvement in ME/CFS. Evidence indicates disrupted functional connectivity (FC) in regions such as the ACC and in canonical resting-state networks (21). Further, task-based fMRI has shown that ME/CFS participants have higher engagement of brain regions involved in attention, working memory, and executive control processes during fatiguing cognitive tasks than healthy participants (HP), while showing worse cognitive performance (22).

Despite recent progress, knowledge of ME/CFS pathophysiology remains fragmented. Abnormalities reported across immunology, neuroendocrinology, and neuroimaging suggest a multifactorial, multisystem condition involving potentially interacting peripheral and central mechanisms, highlighting the need for multimodal approaches in large, well-defined cohorts. Moreover, fatigue is typically assessed using unidimensional retrospective scales. The present study therefore employs a multimodal approach integrating neuroimaging, neuroendocrine, autonomic, and immunological measures with multidimensional fatigue assessment, in a large, well-defined sample of ME/CFS and HPs. Here, we report baseline case-control comparisons across all measures from a longitudinal mechanistic study (23) (Supplemental Figure 1), to identify key alterations across bodily systems and examine immune-brain coupling in ME/CFS.

## Methods

### Experimental design

This study focuses on the cross-sectional component of a mechanistic longitudinal study in ME/CFS and HP, comprising a clinical assessment visit (T1), a brain imaging visit (T2), a laboratory-based testing visit (T3), and home assessments (Supplemental Figure 1). Recruitment and data collection took place between 2023 and 2025. Measurements were conducted identically in both groups at University Hospitals Leuven or at participants’ homes. More details on the protocol, methods, and analysis techniques have been published in a dedicated protocol paper (23).

### Recruitment and screening

One hundred and seventeen ME/CFS participants were recruited after comprehensive assessment by internists and psychiatrists with specialized expertise in fatigue evaluation. Diagnosis predominantly (88.9%) took place at the Multidisciplinary Diagnostic Center (MDC) for ME/CFS of the University Hospitals Leuven, the only multidisciplinary center for ME/CFS recognized by the Belgian National Institute for Health and Invalidity Insurance (RIZIV/INAMI). Participants met the 1994 CDC criteria (1). Participants diagnosed outside the MDC were considered for inclusion only if their diagnostic procedure was comparable to that employed at the MDC. Fifty-six HP were recruited such that their sex, age, and educational degree distributions were comparable to those of the ME/CFS participants.

The sample size was guided by practical considerations, but a sensitivity power analysis indicated 80% power to detect group differences of f² = 0.09–0.23 in ANOVAs and MANOVAs, conservatively assuming Holm correction (Supplemental Methods).

### Measurements

#### Participant characterization

Psychiatric comorbidities were identified using the semi-structured interview Mini International Neuropsychiatric Interview Simplified (MINI-S) for the Diagnostic and Statistical Manual of Mental Disorders 5 (DSM-5) (24). Demographic, lifestyle, medication, and clinical data were collected. Participants completed questionnaires screening for the 1994 CDC criteria (1) and 2015 IOM criteria for ME/CFS (2), the 2010 American College of Rheumatology criteria for fibromyalgia (25), and the Rome IV diagnostic criteria for IBS (26). PEM frequency and intensity were derived from the IOM criteria items. Several symptom and health questionnaires were administered (23).

#### Cognitive and physical fatigue and fatigability

##### Laboratory-based

Increases in and recovery from cognitive fatigue were evaluated during and following a modified version of the PASAT. This working memory retrieval task has been shown to significantly increase cognitive fatigue in ME/CFS participants (22). Physical fatigue was assessed during and following a 25-min cycling task on an arm-leg cycling ergometer (27). A Dutch version of the Fatigue and Energy Scale (FES), a validated scale capturing the post-exertional aggravation of physical and cognitive fatigue after participating in laboratory or real-life activities, was used to score state cognitive and physical fatigue (27) prior to the task, during the task, post-task, and 1h, 4h and 24h after finishing the task.

##### Ecological ambulatory assessment

Ambulatory self-reported cognitive and physical fatigue data were collected during seven days by experience sampling method (ESM) executed with the <u>m-Path</u> smartphone application. Questions were scored with a numeric rating scale (NRS) ranging from 0 ‘none’ to 10 ‘absolute maximum’. Ambulatory cognitive and physical fatigue scores were obtained by averaging all relevant items across surveys to obtain one physical and one cognitive fatigue score per day (items listed in Supplemental Methods).

#### Blood readouts

##### Inflammatory markers

Serum cytokines (TNF-α, IL-1β, IL-4, IL-6, IL-8, IL-10, IFN-γ, TGF-β) were quantified by multiplex electrochemiluminescence immunoassays, and hsCRP by immunoturbidimetry. General health biomarkers included complete blood counts, a lipid profile, and metabolic, liver, and renal panels (Supplemental Methods).

#### Self-reported, autonomic, and endocrine stress markers

##### Laboratory-based

ECG was recorded for ten minutes at rest, and during the PASAT (22). HRV was quantified as root mean square of successive differences (RMSSD) using ARTiiFACT software v2.13 (28). The MAST was applied to evaluate salivary cortisol and self-reported stress responses to psychosocial stress (29). Eight saliva samples were analyzed by ELISA, and self-reported stressfulness, painfulness, and unpleasantness were rated on a 0-10 visual analogue scale (VAS; details in Supplemental Methods).

##### Ecological ambulatory assessment

Ambulatory self-reported stress and nervousness data were collected for seven consecutive days by ESM executed with the m-Path smartphone application. Questions were scored with an NRS ranging from 0 ‘not at all’ to 100 ‘absolute maximum’. Relevant items were averaged across surveys into one stress score per day (items listed in Supplemental Methods).

#### Neuroimaging: acquisition

##### MRI scan

Methodological details are provided in the protocol paper (23). MRI data were obtained on a 3T Philips Achieva DStream device with a 32-channel head coil. 1H-MRS data were acquired using a Point Resolved Spectroscopy (PRESS) sequence (Echo Time [TE]: 35 ms, Number of Averaged Spectra: 128) to quantify levels of MI, tCho and other exploratory brain metabolites non-invasively. Single-voxel MRS was performed in the pACC. Afterwards, neural responses to psychosocial stress were measured using the MIST (30) during an fMRI scan (blood oxygen level dependent [BOLD]) conducted with a Gradient Echo (EPI - Echo Planar Imaging) acquisition sequence. The MIST consists of four runs in which three conditions (rest, control, and experimental [i.e., stress]) were alternated in a block design. NA ratings (1–10) were obtained before and after each MIST run, rather than stress ratings, to avoid revealing the task’s induction aim. Finally, functional connectivity was assessed with a resting-state fMRI scan obtained after the MIST stress task, using a Gradient Echo (EPI) acquisition sequence. For fMRI analyses, data from nine HP, recruited between 2022 and 2023 as part of a parallel study in the same laboratory using identical inclusion criteria and scanning procedures, were added to increase the statistical power (Qiu et al., manuscript in preparation).

##### ^18^F-DPA-714 PET/MR scan

A subset of the participants (N = 30 ME/CFS participants, N = 2 HP) underwent simultaneous MRI and PET scanning with a General Electric (GE, Milwaukee, WI, USA) Signa PET/MR, equipped with time-of-flight (TOF) PET and a 3T MRI system. MRI sequences mirrored the Philips protocol, with MRS acquired using Probe-P (JPRESS). Owing to an in-scanner display failure, only five ME/CFS participants completed the MIST on the PET/MR (Figure 1). Simultaneously, dynamic 3D PET scans were obtained for 60 min after a bolus intravenous injection of 120-150 MBq ^18^F-DPA-714. Arterial blood samples were collected during the scan to allow for kinetic modeling with metabolite determination. TSPO binding affinity was determined by rs6971 genotyping. Only high- or medium-affinity binders (HAB, MAB) were included for PET. Nineteen healthy historical participants, scanned on the same scanner at the same facility (Department of Nuclear Medicine, University Hospitals Leuven/KU Leuven) using an identical scan protocol, were added to increase the statistical power of case-control comparisons of PET measures (31, 32). Pocock’s acceptability criteria for the use of historical participants were met, and sensitivity analyses revealed no cohort effects on V_T_, K1, or diagnosis-invariant measures of the arterial input function (Supplemental Methods, Supplemental Tables 1-2, Supplemental Figure 2).

**Figure 1.**
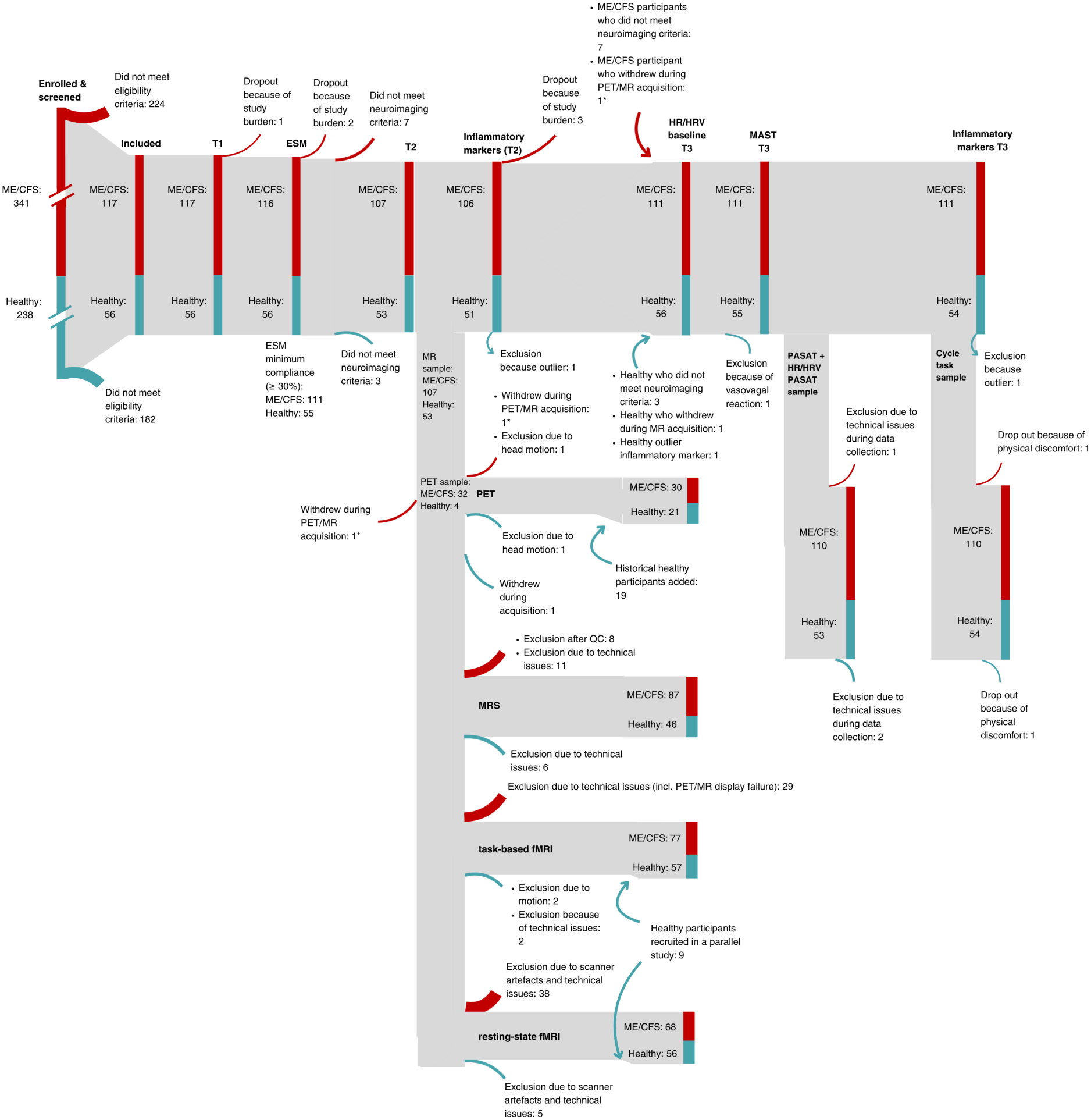
Study design and participant flow of ME/CFS and age-, education-, and sex-distribution-matched healthy participants in this cross-sectional case-control study. The number of included participants per measure is shown. *Same participant. ESM, experience sampling method; fMRI, functional MRI; HR/HRV, heart rate/heart rate variability; MAST, Maastricht Acute Stress Test; MRS, magnetic resonance spectroscopy; PASAT, Paced Auditory Serial Addition Test; PET/MR, positron emission tomography/magnetic resonance imaging; QC, quality control; T1, clinical assessment visit; T2, brain imaging visit; T3, laboratory-based testing visit.

#### Neuroimaging: preprocessing

(f)MRI data were converted to Brain Imaging Data Structure (BIDS)-Neuroimaging Informatics Technology Initiative (NIfTI) format. Preprocessing was performed with fMRIPrep 20.2.6 (33).

After preprocessing of the PET data, average V_T_ and K_1_ were estimated in each ROI using a plasma-input based 2 tissue 4K (2T4K) model with blood and irreversible endothelial binding components (34, 35).

After preprocessing of the MRS, tCho and MI were quantified as markers of neuroinflammation, using Osprey v.2.9.0. tNAA and Glx concentrations were obtained exploratorily. Metabolite concentrations (institutional units [I.U.]) were tissue-corrected and water-scaled using unsuppressed water as a reference signal. Supplemental Table 3 provides an overview of the MRS quality metrics.

An overview of the ROIs included in the task-based fMRI, resting-state fMRI and PET analyses is provided in Supplemental Figure 3.

## Statistical analysis

Frequentist analyses were performed in SAS 9.4 and JMP Student Edition 19.

Physiologically implausible values were excluded, and statistical outliers were inspected. Systemic inflammatory concentrations below the detection limit were replaced with the lowest calculated concentration per plate/batch divided by two (36). Blood variables with more than 25% of the data below detection limit were excluded from analysis (37) - this was the case for IL-1β (38.0%), and IL-4 (26.4%). One HP with extreme T2 and T3 cytokine levels was excluded from those analyses only, as the outlying values were specific for these measurements.

In line with previous ESM research (e.g., 38), a minimum compliance rate of 30% was used for inclusion in the analysis. A total of 111 ME/CFS participants and 55 HP met this threshold (average compliance: ME/CFS: 81.5%, HP: 83.2%).

Missing data (4% overall; Supplemental Table 4) were imputed using low-rank matrix approximation (details in Supplemental Methods). Missing physical activity levels (7.5%) were replaced by the sample median. Because 41.9% of the ME/CFS participants (and 16.1% of the HP) reported no physical activity, the physical activity (h/week) variable was converted into an ordinal variable with four bins. All participants reporting no physical activity were grouped into the first bin, while the remaining participants were divided equally across three bins corresponding to 1-2.5, 3-5.5, and 6-40 h/week (Table 1). No other continuous variables were categorized. Data distributions were assessed for normality and transformed where appropriate prior to group comparison. Details are in Supplemental Methods.

**Table 1.** Demographic and clinical characteristics of ME/CFS and healthy participants.

| Variable | ME/CFS participants (n = 117) | Healthy participants (n = 56) | Statistic | P | Effect size |
|---|---|---|---|---|---|
| Age, years, mean (SD) | 41.36 (12.20) | 41.50 (11.90) | F<sub>1,171</sub> = 0.06 | 0.80 | η<sub>p</sub><sup>2</sup> = 0.0004 |
| BMI, kg/m<sup>2</sup>, mean (SD) | 26.11 (4.89) | 24.08 (3.16) | F<sub>1,171</sub> = 6.15 | **0.014** | η<sub>p</sub><sup>2</sup> = 0.035 |
| Female, n (%) | 100 (85.47) | 46 (82.14) | χ<sup>2</sup> = 0.31 | 0.58 | Φ = 0.043 |
| Higher education, n (%) | 67 (57.26) | 40 (71.43) | χ<sup>2</sup> = 3.30 | 0.070 | Φ = 0.14 |
| Working status, n (%) |  |  | χ<sup>2</sup> = 40.26 | **< 0.00001** | V = 0.50 |
| Working | 41 (37.61) | 45 (81.82) |  |  |  |
| Not working | 59 (54.13) | 4 (7.27) |  |  |  |
| Full-time student | 5 (4.59) | 3 (5.45) |  |  |  |
| Retired | 4 (3.67) | 3 (5.45) |  |  |  |
| Current smokers, n (%) | 15 (14.15) | 7 (13.21) | χ<sup>2</sup> = 0.03 | 0.87 | Φ = 0.013 |
| Does intentional physical activity (self-reported), n (%) | 60 (55.05) | 46 (83.64) | χ<sup>2</sup> = 14.08 | **< 0.001** | Φ = 0.29 |
| Physical activity (self-reported), h/week, mean (SD) | 3.48 (6.29) | 6.45 (7.47) | F<sub>1,171</sub> = 16.98 | **< 0.0001** | η<sub>p</sub><sup>2</sup> = 0.090 |
| Physical activity (self-reported, categorical), n (%) |  |  |  |  |  |
| 0 h/week | 49 (41.88) | 9 (16.07) |  |  |  |
| 1–2.5 h/week | 29 (24.79) | 9 (16.07) |  |  |  |
| 3–5.5 h/week | 22 (18.80) | 16 (28.57) |  |  |  |
| 6–40 h/week | 17 (14.53) | 22 (39.29) |  |  |  |
| Sitting down (self-reported), h/day, mean (SD) | 5.87 (2.98) | 5.45 (2.81) | F<sub>1,156</sub> = 0.72 | 0.40 | η<sub>p</sub><sup>2</sup> = 0.005 |
| Lying down (self-reported), h/day, mean (SD) | 2.80 (2.57) | 0.74 (0.97) | F<sub>1,161</sub> = 56.20 | **< 0.0001** | η<sub>p</sub><sup>2</sup> = 0.26 |
| Fibromyalgia (2010 ACR criteria), n (%) | 55 (51.40) | 0 (0) |  |  |  |
| IBS (Rome IV criteria), n (%) | 32 (29.09) | 1 (1.89) |  |  |  |
| CFS (1994 CDC criteria), n (%) | 117 (100) | 0 (0) |  |  |  |
| ME/CFS/SEID (2015 IOM criteria), n (%) | 39 (36.45) | 0 (0) |  |  |  |
| ME/CFS cases in family (self-reported), n (%) | 13 (12.15) | 3 (5.66) |  |  |  |
| Onset of ME/CFS symptoms in general, months ago, mean (SD) | 97.92 (91.17) | – |  |  |  |
| Onset of ME/CFS fatigue, months ago, mean (SD) | 103.72 (103.28) | – |  |  |  |
| PEM frequency, n (%) |  |  |  |  |  |
| No PEM | 11 (10.28) | – |  |  |  |
| Less than 3 times/month | 8 (7.48) | – |  |  |  |
| At least 3 times/month | 3 (2.80) | – |  |  |  |
| Less than 1 day/week | 6 (5.61) | – |  |  |  |
| 1 or 2 days/week | 24 (22.43) | – |  |  |  |
| At least 3 days/week | 23 (21.50) | – |  |  |  |
| Every day | 26 (24.30) | – |  |  |  |
| Does not know | 6 (5.61) | – |  |  |  |
| PEM average intensity in the last month, n (%) |  |  |  |  |  |
| No PEM | 11 (10.28) | – |  |  |  |
| Low | 3 (2.80) | – |  |  |  |
| Moderate | 19 (17.76) | – |  |  |  |
| Substantial | 52 (48.60) | – |  |  |  |
| Severe | 22 (20.56) | – |  |  |  |
| ME/CFS symptom initiation, n (%) |  |  |  |  |  |
| Gradual | 80 (74.77) | – |  |  |  |
| Acute | 18 (16.82) | – |  |  |  |
| Does not remember | 9 (8.41) | – |  |  |  |

Data are presented as untransformed mean (SD) or n (%). Percentages were calculated based on participants with available data for each variable. Subscripts of F indicate degrees of freedom. –, not applicable (assessed in ME/CFS participants only). ACR, American College of Rheumatology; IBS, irritable bowel syndrome; IOM, Institute of Medicine; ME/ CFS, myalgic encephalomyelitis/chronic fatigue syndrome; PEM, post-exertional malaise; SEID, systemic exertion intolerance disease; η<sub>p</sub><sup>2</sup>, partial eta squared; Φ, phi coefficient; V, Cramér’s V.

### Analysis hierarchy

The protocol paper did not designate primary and secondary analysis techniques. To aid interpretation, we distinguished between primary (hypothesis-driven group comparisons of the main variables of each domain) and secondary analyses (descriptive or data-driven analyses) (Supplemental Table 5). Supplemental Table 5 also maps each analysis to the corresponding element of the published protocol.

### Covariate handling

Variables unrelated to ME/CFS status but potentially influencing the outcome measures, namely TSPO binding affinity (TSPO PET) and scanner type (MIST, fMRI and MRS), were included as covariates of no interest in the relevant analyses. BMI and physical activity differed between groups but were not included as covariates in the primary models, because they are plausibly consequences rather than confounders of ME/CFS. Adjusting for such possible mediators would remove part of the disease effect under study. They were therefore adjusted for in additional models where possible, testing whether the observed group differences are statistically accounted for by them. Results of these adjusted models are reported in case of significant case-control differences in the main models. Medication use and psychiatric comorbidity were not modelled because of sparse categories. Because physical activity data were not available for the 19 historical HP (see ‘18F-DPA-714 PET/MR scan’) and the 9 parallel study HP (see ’MRI scan’), only BMI was used as a covariate in the additional TSPO PET and resting-state analyses.

### Participant characterization

Descriptive group differences for categorical demographic data were explored with Pearson Chi^2^ (or Fisher’s exact test when more than 20% of cells had expected frequencies < 5). Continuous demographic and symptom and health questionnaire data were analyzed with ANOVAs. The Childhood Trauma Questionnaire (CTQ) subscores were analyzed with Wilcoxon Rank Sum tests as transformations to normality failed.

### Behavioral analyses and biological readouts

Systemic inflammatory measures and general health blood measures were analyzed using separate one-way MANOVAs per category. Follow-up ANOVAs were implemented to test group differences for each variable separately. Unstimulated HR and HRV were analyzed with separate one-way ANOVAs. FDR corrections were applied to account for multiple comparisons (see ‘Correction for multiple testing’).

Laboratory and ambulatory data measured repeatedly over time were analyzed with “marginal” linear mixed model analyses (i.e., “covariance pattern models”). This included the salivary cortisol and self-reported stress responses during the MAST, the cognitive and physical fatigue scores obtained throughout and following the PASAT and the cycling task, the HR and HRV measured during the PASAT, the ambulatory stress, cognitive and physical fatigue ratings (averages per day for 7 consecutive days), and the NA score during the MIST. Variable, sometimes lengthy intervals between visits precluded such models for the repeatedly measured inflammatory variables. “Group” (ME/CFS participants vs. HP) was entered as a between-subject factor and “timepoint” (point of measurement within each task) as a within-subject factor. Models used an unstructured covariance matrix for the repeated measures, and denominator degrees of freedom were estimated with the Kenward-Roger method. Significant interactions (p < 0.05) were followed by planned contrasts between and within groups at specific time intervals. Planned contrasts for fatigue scores compared baseline with post-task timepoints and consecutive post-task timepoints with each other. FDR corrections for multiple comparisons were applied to the contrasts (see ‘Correction for multiple testing’).

### Neuroimaging data

Brain activation during the MIST was calculated as the “stress minus control” contrast at the participant level, which was then carried forward to second-level analysis comparing ME/CFS and HP. A whole-brain voxel-wise mass univariate GLM with a threshold of voxel-wise q_FDR_ < 0.05 was complemented by a MANOVA and follow-up ANOVAs on the 8 ROIs with FDR correction (see ‘Correction for multiple testing’). Furthermore, MVPA, specifically a 5-fold cross-validated SVM classification algorithm, was implemented within The Decoding Toolbox (39). A whole-brain decoder was applied within the gray matter. Classification performance was evaluated using AUC; statistical significance was estimated with 10000 permutations, preserving group distribution in each fold during the label shuffling. Finally, the multivariate mediation method PDM was applied to identify brain patterns (stress-control contrast, M variable) associated with case-control differences (X variable) in self-reported NA during the MIST (Y variable). Analyses were performed using the CANlab mediation toolbox and were voxel-wise thresholded at q_FDR_ < 0.05. We retained B = 20 components before estimating PDMs and path coefficients. All task-based fMRI analyses were corrected for scanner type (MR vs. PET/MR) as a fixed effect, even though its distribution was balanced between cases and controls (PET/MR: ME/CFS, n = 5[6.5%]; HP, n = 3[5.3%], 2 retained after PET quality control; p = 0.77).

Resting-state functional connectivity was computed via ROI-to-ROI connectivity analysis with multivariate GLMs as implemented in the CONN toolbox (RRID:SCR_009550) release 22.v2407 (40). Results were thresholded using a connection level p_unc_ < 0.01, ROI-level threshold of p_FDR_ < 0.05 (ROI mass/intensity). Graph theoretical analysis was conducted based on denoised time series extracted from predefined ROIs. Group differences for the graph measures were evaluated with MANOVAs (with group as the independent factor and network density as the repeated factor) and corrected for multiple testing using FDR (see ‘Correction for multiple testing’). Furthermore, fc-MVPA was performed to distinguish ME/CFS and HP based on their whole-brain voxel-wise functional connectivity. Non-parametric tests on TFCE statistics were used (p_FWE_ < 0.05) for significance testing. A post hoc seed-based analysis was performed to explore the directions of the functional connectivity for each significant cluster with the rest of the brain.

ROI-based analyses for PET-derived V_T_ and K_1_ were performed with MANOVA, with TSPO binding affinity as a nuisance covariate. Follow-up ANOVAs were performed for each ROI separately and were corrected for multiple comparisons using FDR correction (see ‘Correction for multiple testing’). Frequentist ANOVAs were complemented by their Bayesian equivalent, performed in JASP (0.98.1), using default priors. BF_10_ between 1 and 3, 3 and 10, and > 10 were interpreted as anecdotal, moderate and strong evidence for a group difference, respectively, and BF_10_ between 1 and 0.33, 0.33 and 0.10, and 0.10 and 0.033 as anecdotal, moderate, and strong evidence for the null. Furthermore, PLS-DA was used as a secondary, exploratory analysis of group discrimination, not as a diagnostic classifier (no external validation). Repeated nested cross-validation (4 inner- and 4 outer-fold) determined the number of LVs and evaluated classification performance (AUC, sensitivity, specificity, permutation-based p < 0.05; 5000 permutations). VIP scores and standardized weights identified the most important ROIs. Details are in Supplemental Methods.

Group differences for brain metabolite concentrations (tCho, MI, tNAA, and Glx) in the pACC were analyzed using one-way ANOVAs with scanner type (MR vs. PET/MR) as a nuisance covariate and FDR correction for multiple comparisons (see ‘Correction for multiple testing’). Frequentist ANOVAs were complemented by Bayesian equivalents (JASP, default priors; BF_10_ thresholds as in PET analysis).

### Peripheral inflammatory markers - neuroinflammation coupling

Separate linear regression models exploratorily examined group differences in associations between the pro-inflammatory markers IFN-γ, IL-6, TNF-α, and hsCRP measured at T2 and the concentrations of tCho and MI, with the neuroinflammatory marker as the dependent variable, and group, peripheral marker, and their interaction as independent variables. All models were adjusted for scanner type (MR vs. PET/MR). Significant interactions were followed by within-group analyses.

As peripheral data were unavailable for the historical HP, associations between peripheral markers and V_T_ and K_1_ were analyzed in the ME/CFS subsample only. Dimensionality of V_T_ and K_1_ across ROIs was reduced using factor analysis (maximum likelihood, varimax rotation; Supplemental Methods) yielding LCs. Associations between IFN-γ, IL-6, TNF-α, and hsCRP assessed at T2 and the LCs were analyzed with linear regression models adjusted for TSPO binding affinity.

### Correction for multiple testing

Multiple comparison corrections were applied within each test family (Supplemental Table 5) using Storey’s positive FDR (41). For ROI-to-ROI analyses, the Benjamini-Hochberg FDR procedure (42) was used as implemented in CONN. Corrected p-values were reported as q_FDR_ (Storey) or p_FDR_ (Benjamini-Hochberg). Corrected p-values are bounded below by the raw p-values. In fc-MVPA, FWE-corrected permutation-based p-values from TFCE statistics were used, as in Nieto-Castanon (43). Supplemental Table 5 lists the correction per analysis.

### Sensitivity analyses

To assess whether diagnostic heterogeneity within the ME/CFS cohort influenced the findings, sensitivity analyses compared ME/CFS participants who met the IOM criteria (n = 39) with those who did not meet the IOM criteria (n = 68). Ten ME/CFS participants without IOM data were excluded from these analyses. As in the ME/CFS vs. HP analyses, neuroimaging analyses were performed in participants with available neuroimaging data (Supplemental Results).

Bayesian analyses were considered the primary inference method, as they quantify evidence for the null. Analyses were restricted to the primary analyses and supplemented with descriptive analyses (Supplemental Table 5). BF_10_ were calculated using Bayesian (repeated-measures) ANOVAs in JASP (0.98.1) using default prior settings and interpreted using the same thresholds as described in ‘Neuroimaging data’. Except for the whole-brain neural responses to stress, additional frequentist analyses were performed using the same tests and multiple-comparison corrections as the ME/CFS vs. HP comparisons (see ‘Correction for multiple testing’; significance threshold p < 0.05). Whole-brain voxel-wise robust GLMs (q_FDR_ < 0.05, k ≥ 15) were converted to Bayes factor maps using the CANlab function *estimateBayesFactor*.

### Study approval

Ethical approval was obtained from the Ethics Committee Research UZ/KU Leuven (Ref. S66452). All participants provided written informed consent prior to participation.

## Results

### Description of sample (Table 1) and variables

Between February 2023 and January 2025, 117 ME/CFS and 56 HP were enrolled. Study discontinuation and measure-specific exclusions resulted in variable sample sizes across analyses (Figure 1, Supplemental Table 4).

Distributions of sex, age, and education degree did not significantly differ between groups. However, ME/CFS participants had a higher BMI than HP (p = 0.014) and lower physical activity levels (h/week) (p < 0.0001). BMI and physical activity-adjusted analyses are reported in Supplement (see ‘covariate handling’ in Methods for rationale). All analyses were classified as primary or secondary in Supplemental Table 5 (see ’Analysis hierarchy’ in Methods).

All ME/CFS participants met the 1994 CDC criteria for CFS. Although only 36.5% met the full 2015 Institute of Medicine (IOM) criteria (2), which require PEM as a core feature, PEM was common across the broader ME/CFS sample: 68.2% reported experiencing PEM at least one to two days/week, and 69.2% rated PEM intensity as substantial or severe.

Data on SARS-CoV-2 infection, substance use, medication, psychiatric comorbidity, and validated questionnaires are in Supplemental Results, Supplemental Table 6-9, and Supplemental Figure 4.

### Cognitive and physical fatigue is elevated and prolonged in ME/CFS

#### Laboratory-based cognitive fatigue measures

ME/CFS participants experienced greater cognitive fatigue throughout the Paced Auditory Serial Addition Test (PASAT) than HP (F_1,161_ = 198.93, p < 0.0001, ηp² = 0.55). A significant group-by-time interaction (F_7,155_ = 5.50, p < 0.0001, ηp² = 0.20) indicated group differences in fatigue evolution over time. Planned contrasts demonstrated a steeper fatigue increase (’fatigability’) in ME/CFS participants compared to HP, as well as impaired recovery characterized by immediate and persistent fatigue reduction in HP, but only a temporary, slight reduction followed by fatigue exacerbation in ME/CFS participants (Figure 2a, Supplemental Table 10).

**Figure 2.**
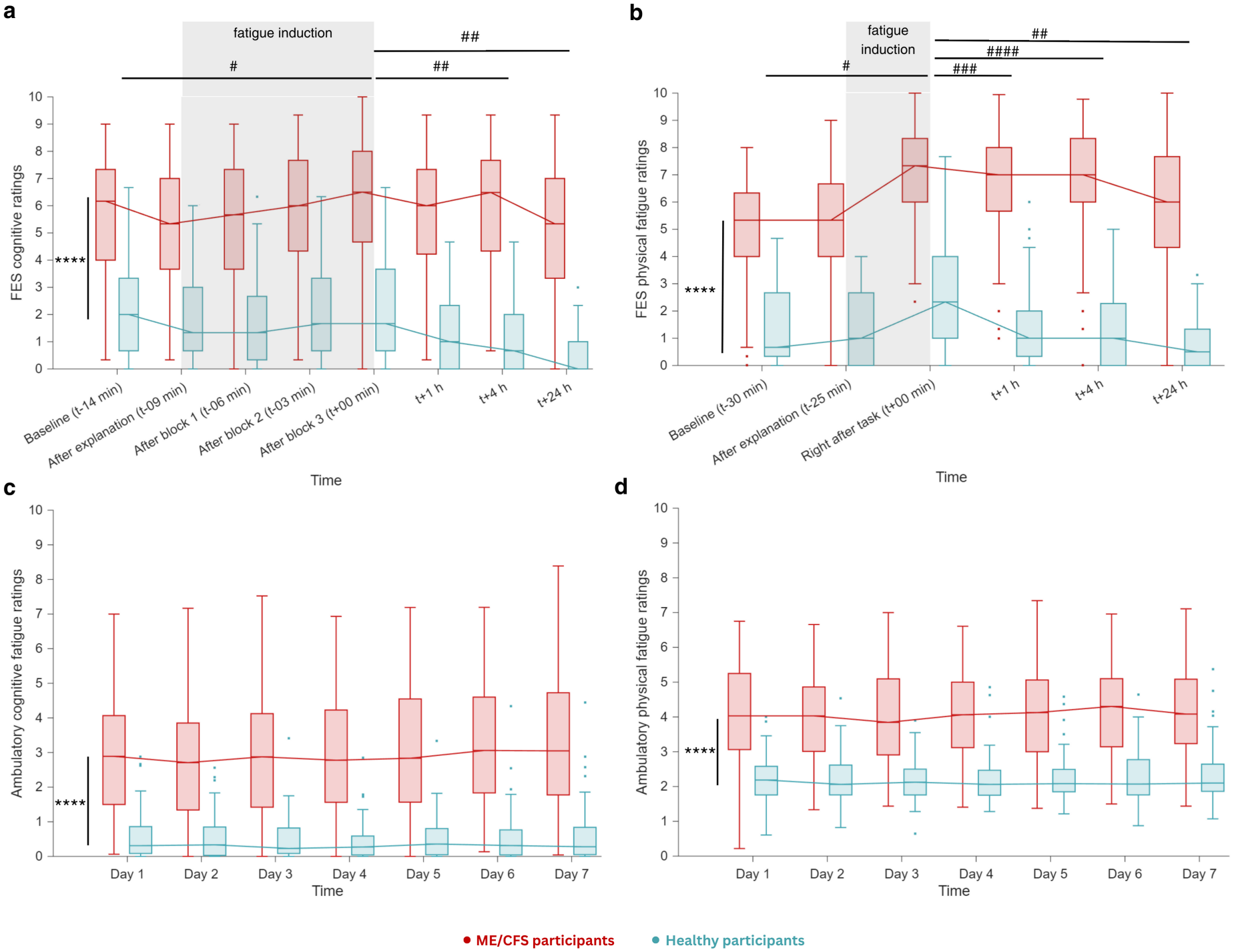
Self-reported cognitive and physical fatigue responses. Laboratory fatigue was scored using a Dutch version of the Fatigue and Energy Scale (FES), ranging from 0 to 10. Ambulatory fatigue was scored with a numeric rating scale (NRS) ranging from 0 to 10. The graphs show untransformed observed data, whereas statistical analyses were performed on transformed data to reduce the influence of statistical outliers (see Methods). Boxes indicate the IQR, center lines the median, whiskers the most extreme values within 1.5× IQR, and dots values beyond the whiskers. Lines connect group medians across timepoints. Shaded areas indicate periods of fatigue induction. A significant main effect of group is indicated by ****p < 0.0001. Planned between-group contrasts for the indicated time intervals are indicated by #q_FDR_ < 0.05, ##q_FDR_ < 0.01, ###q_FDR_ < 0.001, and ####q_FDR_ < 0.0001. **a.** Laboratory-based cognitive fatigue ratings before, during, and after the Paced Auditory Serial Addition Test (PASAT) in ME/CFS (n = 110) and healthy participants (HP) (n = 53). **b.** Laboratory-based physical fatigue results before, during, and after the cycle task in ME/CFS (n = 110) and HP (n = 54). **c.** Self-reported cognitive fatigue levels throughout a 7-day ambulatory period in ME/CFS (n = 111) and HP (n = 55). **d.** Self-reported physical fatigue ratings throughout a 7-day ambulatory period in ME/CFS (n = 111) and HP (n = 55).

#### Laboratory-based physical fatigue measures

Similarly, ME/CFS participants reported greater physical fatigue throughout the cycle task than HP (F_1,162_ = 359.99, p < 0.0001, ηp² = 0.69), with a significant group-by-time interaction (F_5,158_ = 10.33, p < 0.0001, ηp² = 0.25). ME/CFS participants demonstrated a steeper fatigue increase (‘fatigability’) compared to HP, as well as impaired recovery, with fatigue levels showing an immediate and persistent reduction in HP but remaining elevated for 24h in ME/CFS participants (Figure 2b, Supplemental Table 10).

#### Ecological ambulatory fatigue assessment

Corroborating the laboratory findings, ME/CFS participants reported higher ambulatory cognitive (p < 0.0001) and physical (p < 0.0001) fatigue, sustained across the entire ambulatory period (Figure 2c-d, Supplemental Table 10).

All fatigue differences were robust to BMI and physical activity adjustment (Supplemental Table 10).

### (Baseline) inflammatory markers are altered in ME/CFS

#### Cytokines

Case-control differences in inflammatory variables depended on the day of collection (T1, T2, or T3, Supplemental Figure 1).

#### T1 - clinical assessment visit

One-way Multivariate Analysis of Variance (MANOVA), assessing the group differences across all cytokines and high-sensitivity C-reactive protein (hsCRP), revealed a significant omnibus group effect (F_7,165_ = 5.87 p < 0.0001, ηp² = 0.20). This inflammatory profile was driven by significantly higher hsCRP, IL-6, IL-8, and TNF-α, and lower IFN-γ levels in ME/CFS than in HP (Figure 3). The omnibus effect and group differences for hsCRP, IL-6, TNF-α, and IFN-γ remained significant after correcting for BMI and physical activity (Supplemental Table 11).

**Figure 3.**
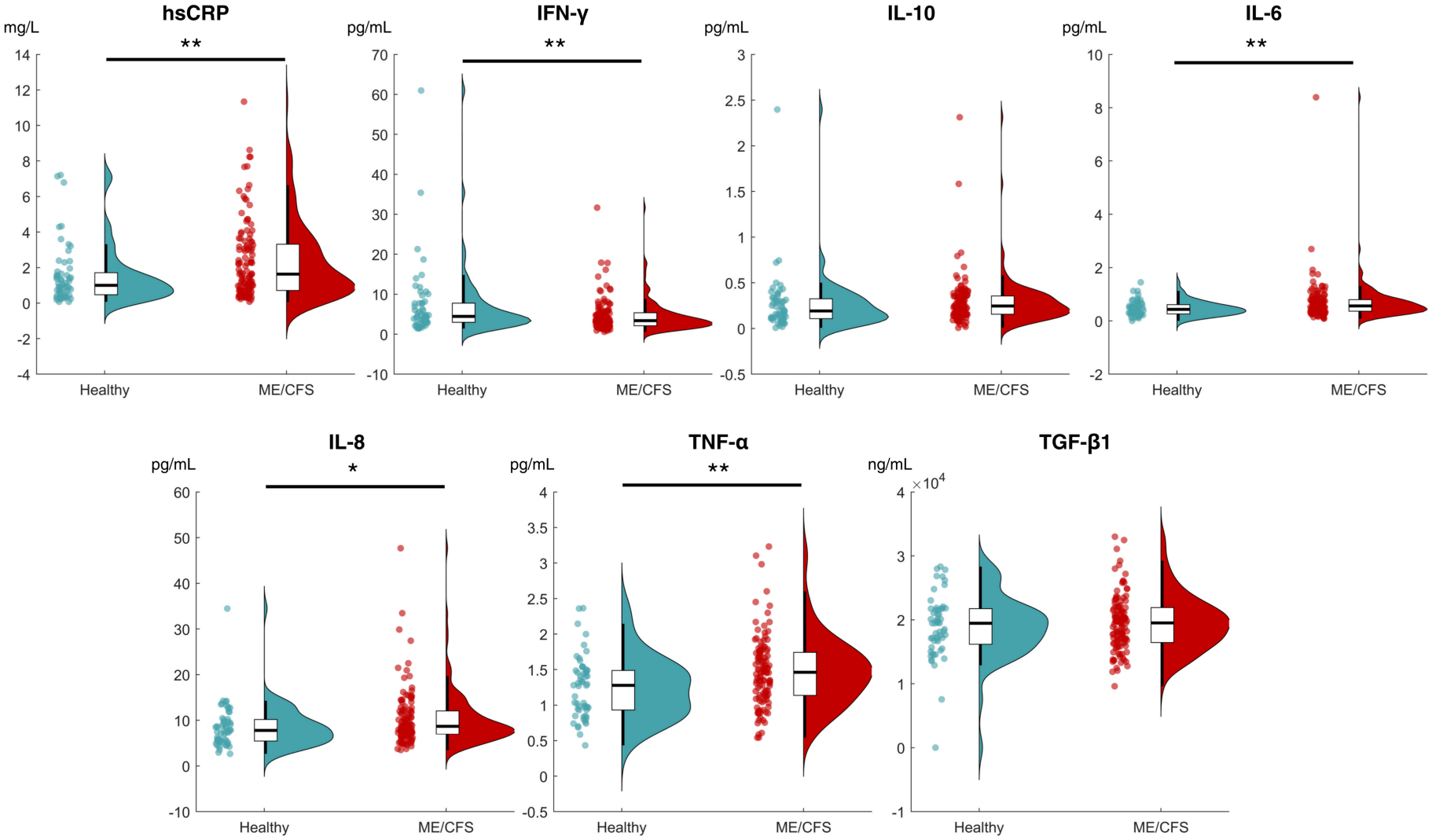
Raincloud plots of case-control differences in inflammatory variables at baseline (T1) in ME/CFS (*n* = 117) and healthy participants (*n* = 56). Graphs show untransformed observed data, whereas statistical analyses were performed on transformed data to reduce the influence of statistical outliers (see Methods). Boxes indicate the IQR and median. Whiskers extend to the most extreme values within 1.5×IQR. Individual data points are shown. Significant group differences are indicated by *q_FDR_ < 0.05 and **q_FDR_ < 0.01. hsCRP, high-sensitivity C-reactive protein.

#### T2 - neuroimaging visit

On the neuroimaging visit (T2), a significant omnibus MANOVA group effect (F_7,149_ = 2.77, p = 0.009, ηp² = 0.12) was found, although no individual outcome differed significantly in the follow-up ANOVAs after multiple testing correction (Supplemental Figure 5). The omnibus effect did not remain significant after adjusting for BMI and physical activity (Supplemental Table 11).

#### T3 - laboratory-based testing visit

On T3, a significant omnibus MANOVA group effect (F_7,157_ = 2.52, p = 0.017, ηp² = 0.10) was driven by higher hsCRP, IL-6, and TNF-α levels in ME/CFS participants (Supplemental Figure 6). No effects remained significant after adjusting for BMI and physical activity (Supplemental Table 11).

### General health markers

The omnibus MANOVA was not significant (F_31,134_ = 0.99, p = 0.50). Exploratory follow-up analyses showed higher erythrocyte sedimentation rates, alpha-2 globulin levels, and plateletcrit in ME/CFS participants (all q_FDR_ = 0.046) (Supplemental Figure 7). No differences remained significant after adjusting for BMI and physical activity (Supplemental Table 11).

### Self-reported stress and heart rate are higher and heart rate variability is lower, but cortisol is unchanged in ME/CFS

#### Self-reported and endocrine stress markers during the Maastricht Acute Stress Test (MAST)

Self-reported stress, including the pre-stress baseline, was higher in ME/CFS participants throughout the MAST (F_1,164_ = 37.30, p < 0.0001, ηp² = 0.19), but there was no significant group-by-time interaction (F_3,162_ = 2.58, p = 0.056) (Figure 4a, Supplemental Table 12). Pain and discomfort scores are reported in Supplemental Results and in Supplemental Figure 8.

**Figure 4.**
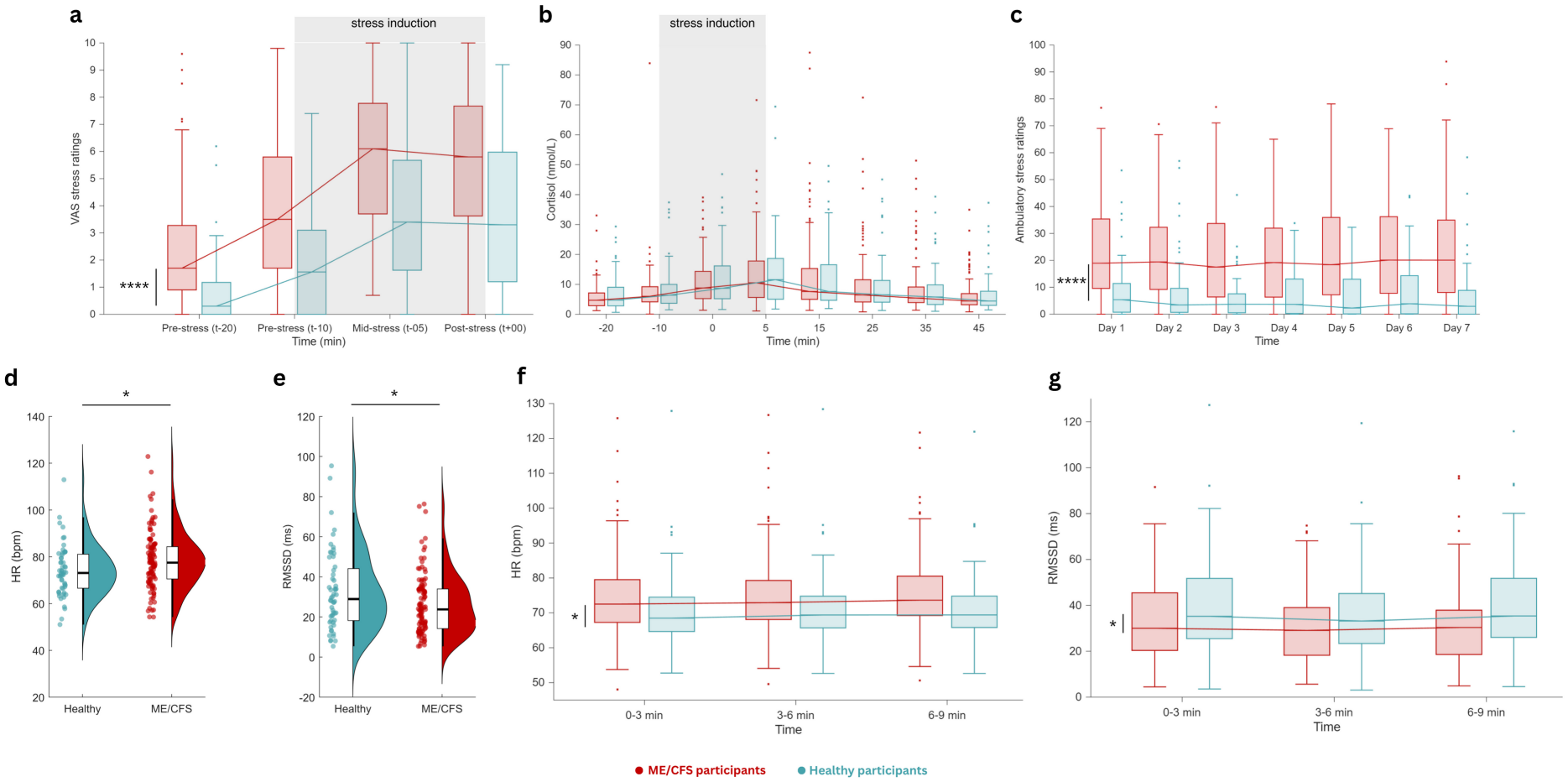
Physiological and self-reported stress responses in ME/CFS vs. healthy participants (HP). Graphs show untransformed observed data, whereas statistical analyses were performed on transformed data to reduce the influence of statistical outliers (see Methods). In all panels, boxes indicate the IQR and median. Whiskers extend to the most extreme values within 1.5×IQR. In a–c, f, and g, values beyond the whiskers are shown as dots and lines connect group means across time points; in d and e, all individual data points are shown. Significant main effects of group (a–c, f, and g) are indicated by *p < 0.05 and ****p < 0.0001. Significant ANOVA results, corrected for multiple comparisons (d and e), are indicated by *q_FDR_ < 0.05. **a-c.** ME/CFS (n = 111), HP (n = 55). Shaded areas indicate periods of stress induction. **a.** Self-reported stress responses before and during acute stress induction by the Maastricht Acute Stress Test (MAST), assessed with a visual analog scale (0–10). **b**. Salivary cortisol responses to acute stress exposure (MAST). **c.** Ambulatory stress throughout a 7-day ambulatory period, assessed with a numeric rating scale (0–100). **d, e.** ME/CFS (n = 111) and HP (n = 56). **d.** Heart rate (HR) at rest (baseline). **e.** Heart rate variability (HRV) at rest (baseline). **f, g.** ME/CFS (n = 110) and HP (n = 53). **f.** HR in response to the Paced Auditory Serial Addition Test (PASAT). **g.** HRV in response to the PASAT. RMSSD, root mean square of successive differences.

In contrast, ME/CFS and HP exhibited similar salivary cortisol responses to the MAST, reflected by non-significant group (F_1,164_ = 0.09, p = 0.77) and group-by-time interaction effects (F_7,158_ = 0.32, p = 0.95) (Figure 4b).

### Self-reported ambulatory stress findings

In keeping with the self-reported MAST findings, ME/CFS participants reported significantly higher ambulatory stress scores than HP, sustained across the entire ambulatory period (main effect of group: F_1,163_ = 53.63, p < 0.0001, ηp^2^ = 0.25) (Figure 4c).

### Autonomic stress markers

At rest, ME/CFS participants showed higher heart rate (HR) (F_1,165_ = 4.98, q_FDR_ = 0.027, ηp^2^ = 0.029) and lower HRV (F_1,165_ = 4.82, q_FDR_ = 0.030, ηp^2^ = 0.028) than HP. Similarly, during the PASAT, ME/CFS participants had higher HR (F_1,161_ = 5.16, p = 0.024, ηp^2^ = 0.031) and lower HRV (F_1,161_ = 4.82, p = 0.030, ηp^2^ = 0.029). Group x time interaction effects were absent (HR: F_2,160_ = 1.60, p = 0.21, HRV: F_2,160_ = 0.80, p = 0.45) (Figure 4d-g).

Group differences in HR and HRV were no longer significant after adjusting for BMI and physical activity. Other stress-related results remained unchanged (Supplemental Table 12).

### No univariate differences, but multivariate brain response patterns are associated with higher stress-induced negative affect in ME/CFS

fMRI during the Montreal Imaging Stress Task (MIST) was collected in 77 ME/CFS and 57 HP (including 9 HP recruited in a parallel study with identical criteria and scanning procedures; see Supplemental Results).

#### Univariate comparisons

Whole-brain, voxel-wise general linear model (GLM) analysis of the stress-related brain activity during the MIST revealed no significant group differences across all gray matter voxels (voxel-wise q_FDR_ > 0.05). Likewise, no group differences were found for neural stress responses within the regions of interest (ROIs) after multiple testing corrections (Supplemental Table 13).

#### Multivariate pattern classification

A whole-brain support vector machine (SVM) decoder could not reliably distinguish ME/CFS from HP based on stress-response patterns (AUC = 0.52, p_perm_ = 0.38).

#### Brain patterns accounting for higher negative affect

Negative affect (NA) ratings were available for 72 ME/CFS and 56 HP. ME/CFS participants reported significantly higher NA than HP during the MIST (F_1,125_ = 20.47, p < 0.0001, ηp^2^ = 0.14), but the rate of increase did not differ between groups (group-by-time interaction effect: F_4,123_ = 1.50, p = 0.21) (Supplemental Figure 9).

We examined which stress-related brain response patterns statistically accounted for case-control differences in average NA during the MIST using whole-brain principal directions of mediation (PDM) (44), a multivariate approach (Figure 5a, Supplemental Table 14). PDMs represent indirect effects rather than mediation, given the lack of temporal ordering. The first two PDMs explained 92.6% of the cumulative total absolute indirect effect.

**Figure 5.**
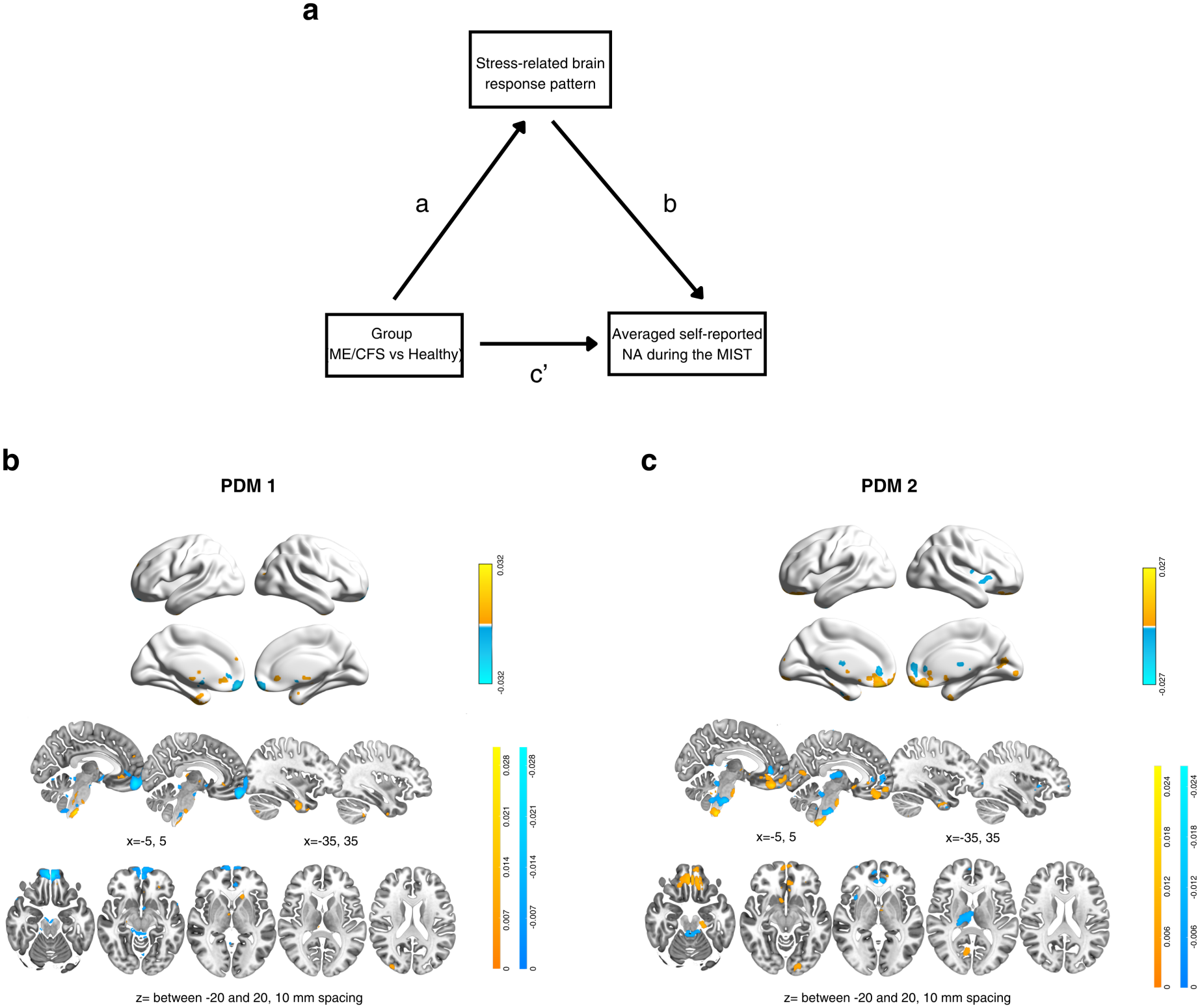
Multivariate model of case-control differences in self-reported negative affect (NA) during the Montreal Imaging Stress Task (MIST) and associated brain patterns assessed with principal directions of mediation (PDM). **a.** Representations of path coefficients a and b. **b, c.** Weight maps of the 2 distinct stress-related brain response patterns identified by PDM, statistically accounting for case-control differences in average NA during the MIST in ME/CFS (n = 72) and healthy participants (HP) (n = 56). Color bars indicate voxel weights reflecting the contribution of each brain region to the indirect-effect pattern, with positive (warm colors) and negative (cool colors) weights indicating the direction of contribution. PDM 1, pattern negatively associated with higher NA in ME/CFS vs. HP; PDM 2, pattern positively associated with higher NA in ME/CFS vs. HP. Maps were voxel-wise thresholded at q_FDR_ < 0.05.

*PDM1* was negatively associated with higher NA levels in ME/CFS participants (path ab1 = -1.52, Figure 5b), accounting for 61.8% of the total absolute indirect effect. This effect was characterized by hyperactivation in, among others, the temporal pole, ventromedial prefrontal cortex (vmPFC), pons, medulla, perirhinal cortex, and multiple cerebellar lobes, and hypoactivation in, among others, cerebellar vermis VI, caudal midbrain, striatum, and orbitofrontal cortex (OFC; Brodmann area [BA] 10).

In contrast, *PDM2* was positively associated with higher NA levels (path ab2 = 0.76, Figure 5c), explaining 30.8% of the total absolute indirect effect, characterized by elevated responses in regions including the medulla, pons, OFC, perirhinal cortex, subgenual cingulate cortex (sgACC), and nucleus accumbens, and hypoactivation in regions including the vmPFC, mid-insula, mediodorsal thalamus, pons, perirhinal cortex, and the cerebellar anterior lobe. Peak coordinates and cluster information of the PDM analysis are reported in Supplemental Table 15.

The results of NA ratings and PDM1-2 were robust to adjustments for BMI and physical activity levels (Supplemental Results, Supplemental Tables 12, 14, and 15).

### Altered resting-state connectivity in somatosensory regions in ME/CFS

Resting-state functional connectivity was evaluated in 68 ME/CFS participants and 56 HP (including the 9 parallel-study HP described above; see Supplemental Results).

A hypothesis-driven ROI analysis estimated ROI-to-ROI connectivity (RRC) matrices representing functional connectivity between each pair of regions. A priori ROIs were justified previously (23). No significant results were found (Supplemental Results, Supplemental Figure 10). Graph theoretical analyses of the same RRCs, which quantitatively characterize neural networks, did not indicate significant group differences after q_FDR_ correction, in keeping with the RRC results (Supplemental Results, Supplemental Table 16).

Next, complementary data-driven Functional Connectivity Multivariate Pattern Analysis (fc-MVPA) identified areas across the whole brain in which connectivity with the rest of the brain differed between groups. Ten distinct clusters were identified (Figure 6a and Supplemental Figure 11). The largest cluster was centered in the right posterior insula (pINS) and extended into the somatomotor opercular cortex (area PFcm and area 43; peak Montreal Neurological Institute [MNI] coordinates [x, y, z] = [38, -20, 4]; k = 1315 voxels; threshold-free cluster enhancement [TFCE] = 197.09; P_FWE_ = 0.018). The altered functional connectome pattern of this cluster was characterized by stronger connectivity with medial and lateral (pre)frontal, inferior temporal, posterior cingulate, precuneus, and inferior parietal areas in ME/CFS participants (Figure 6b). After BMI adjustment, the right pINS cluster remained significant with a similar connectivity pattern, other right-hemisphere clusters persisted in smaller form, and small left-hemisphere clusters did not survive correction (Supplemental Figures 12 and 13).

**Figure 6.**
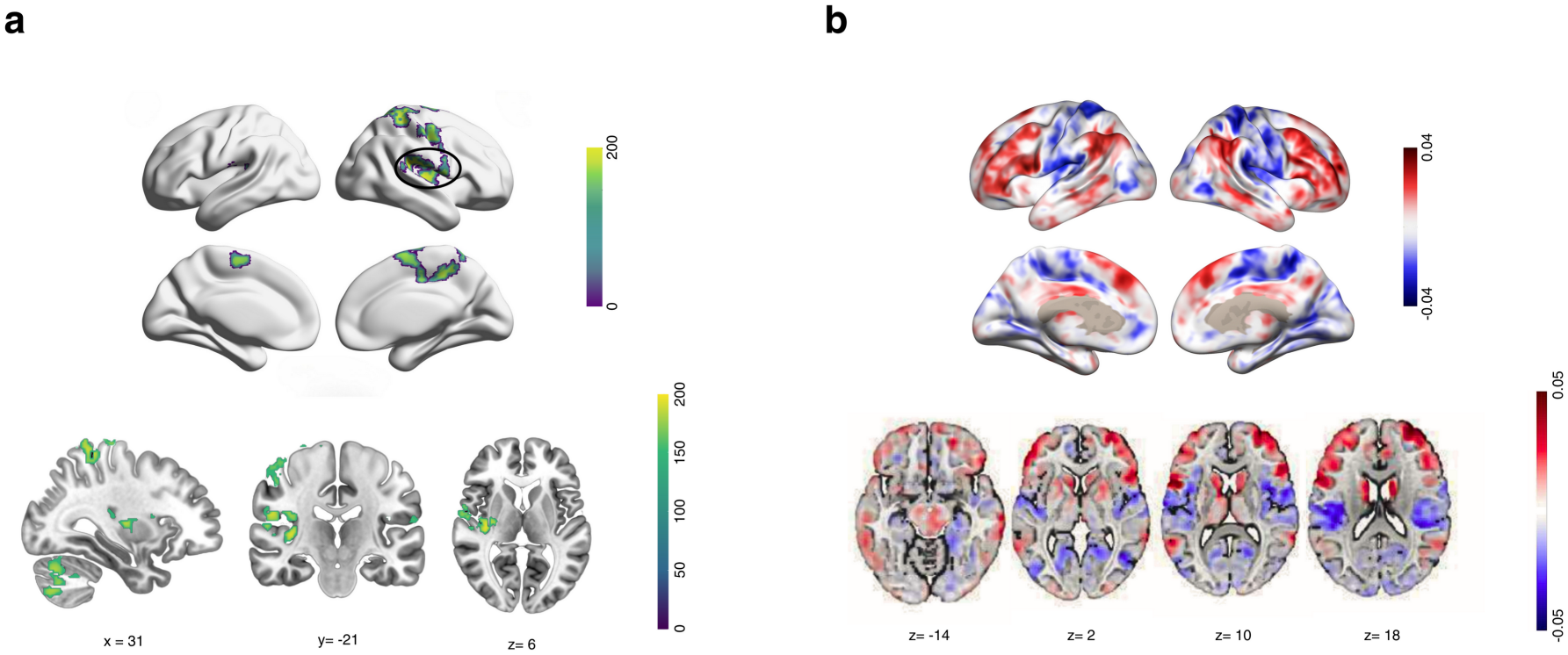
Functional connectivity multivariate pattern analysis (fc-MVPA) as a data-driven approach in ME/CFS (n = 68) and healthy participants (n = 56). Results were thresholded at p_FWE_ < 0.05. **a.** Ten distinct fc-MVPA clusters. The largest cluster is indicated by the black circle (right posterior insula [pINS] and somatomotor opercular cortex; peak Montreal Neurological Institute [MNI] coordinates [x, y, z] = [38, -20, 4]). Other clusters were located in the right cerebellar crus I, right superior parietal lobule, right primary somatomotor cortex, right supplementary motor area extending to the left, left somatomotor opercular cortex (3 clusters), left pINS, and left early auditory area. Color bars indicate threshold-free cluster enhancement (TFCE) scores. **b.** Post hoc seed-based analyses indicated that between-group differences were characterized by stronger connectivity between the right pINS cluster and medial and lateral (pre)frontal, inferior temporal, posterior cingulate, precuneus, and inferior parietal areas in ME/CFS participants (red), and by weaker connectivity with the left pINS, bilateral parietal operculum, superior parietal lobule extending to the precuneus, pre- extending to postcentral gyrus, the supplementary motor areas extending to the midcingulate cortex, and occipital areas (blue). Color bars indicate Fisher-transformed correlation coefficients.

### Lower plasma-to-brain tracer influx (K_1_) but no elevated TSPO availability in ME/CFS participants

Total distribution volume (V_T_) and K_1_ were derived from kinetic modeling of dynamic ^18^F-DPA-714 TSPO PET data to index inflammatory cell-associated TSPO availability in brain tissue (a proxy for neuroinflammation) and plasma-to-brain tracer influx (determined by a combination of cerebral blood flow [CBF] and blood-brain barrier [BBB] permeability), respectively. Outcomes were assessed in seven bilateral a priori defined ROIs (anterior insula, pINS, thalamus, hippocampus, primary somatosensory cortex [S1], anterior midcingulate cortex [aMCC], and sgACC) (23) in 30 ME/CFS and 21 HP (Supplemental Results).

#### ^18^F-DPA-714 PET V_T_ outcomes

A one-way MANOVA model assessing group differences across ROIs did not demonstrate a significant omnibus effect (F_14,35_ = 1.82, p = 0.076). Exploratory ANOVAs demonstrated significantly lower V_T_ in the left pINS (q_FDR_ = 0.039) in ME/CFS participants compared to HP (Supplemental Table 17, Supplemental Figure 14). Results did not change after adjustment for BMI (physical activity data were not available for all HP, see ‘Covariate handling’ in Methods; Supplemental Table 17).

Additionally, partial least squares-discriminant analysis (PLS-DA) on V_T_ across the 14 ROIs discriminated groups above chance, albeit with low specificity (AUC = 0.70, p_perm_ = 0.049, sensitivity = 0.72, specificity = 0.53). Of three latent variables (LVs) selected by cross-validation, the second explained the most variance in Y (19.7%) and loaded highest on the left aMCC, left thalamus, and right hippocampus. ROIs with variable importance in prediction (VIP) scores ≥ 1 were bilateral pINS, bilateral thalami, and left S1 (Figure 7a-d, Supplemental Table 18). The model was no longer significant after adjusting for BMI (Supplemental Results).

**Figure 7.**
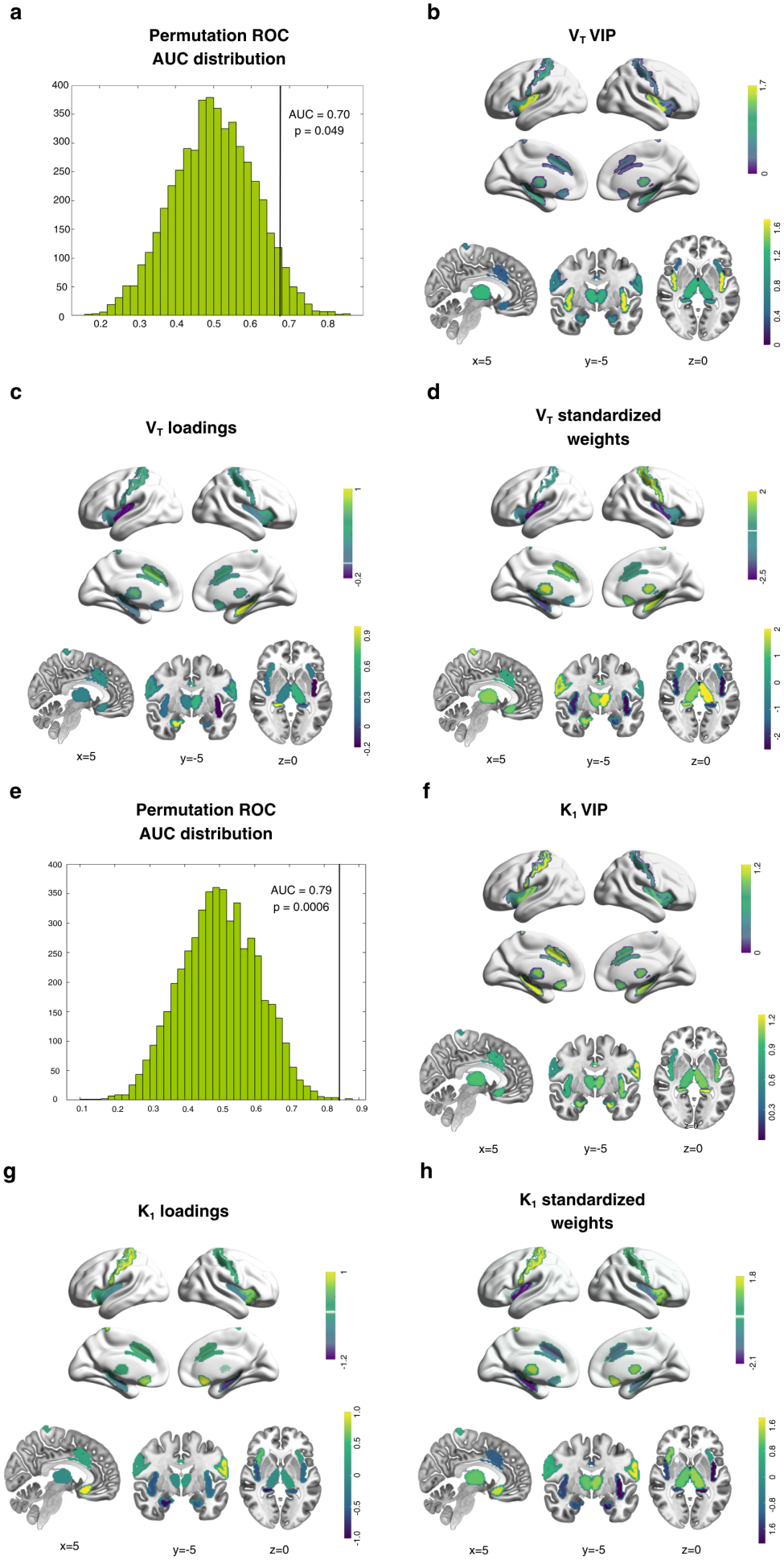
Partial least squares-discriminant analysis (PLS-DA) models, adjusted for translocator protein (TSPO) binding affinity, classifying ME/CFS (n = 30) and healthy participants (n = 21) based on region of interest (ROI)-based V_T_ and K_1_ estimates. **a.** V_T_ classification performance, expressed as the area under the curve (AUC), and permutation distribution, **b.** V_T_ variable importance in prediction (VIP) scores, **c.** V_T_ X loadings of the second latent variable, normalized to the maximum absolute loading, **d.** V_T_ standardized model weights. **e.** K_1_ classification performance, expressed as the AUC, and permutation distribution, **f.** K_1_ VIP scores, **g.** K_1_ X loadings of the second latent variable, normalized to the maximum absolute loading, **h.** K_1_ standardized model weights. V_T_, total distribution volume (index of neuroinflammation), K_1_, plasma-to-brain tracer influx (determined by a combination of cerebral blood flow and blood-brain barrier permeability)

#### ^18^F-DPA-714 PET K_1_ outcomes

A significant one-way MANOVA omnibus effect (F_14,35_ = 2.84, p = 0.006) was driven by significantly lower K_1_ in ME/CFS in all ROIs except the right sgACC (Supplemental Figure 15, Supplemental Table 17).

In addition, PLS-DA on K_1_ estimates across the 14 ROIs discriminated groups above chance, albeit with low specificity (AUC = 0.79, p_perm_ = 0.0006, sensitivity = 0.83, specificity = 0.57). Of three LVs selected, the second explained the most variance in Y (26.1%) and loaded highest on the right sgACC, right hippocampus, and left S1.

ROIs with VIP scores ≥ 1 and high standardized weights were the left pINS, left thalamus, bilateral hippocampi, left S1, left aMCC, and left sgACC (Figure 7e-h, Supplemental Table 18).

Both K_1_ models remained significant after adjustment for BMI (Supplemental Results, Supplemental Tables 17 and 18).

### No alterations in brain choline and myo-inositol concentrations

Eighty-seven ME/CFS participants and 46 HP were compared across MRS-derived neurometabolites of interest (Supplemental Results).

Groups did not differ in concentrations of myo-inositol (MI) and total choline (tCho), non-specific markers for neuroinflammation, or of the exploratory metabolites total N-acetylaspartate (tNAA), a proxy for neuronal health, and Glx, a composite measure of the excitatory neurotransmitter glutamate and glutamine (Supplemental Figure 16, Supplemental Table 19).

### Exploratory coupling between peripheral inflammatory and neuroinflammatory markers

Linear regression analyses showed a significant, exploratory, group-by-hsCRP interaction for MI (F_1,128_ = 4.11, β = -0.18, p = 0.045): hsCRP was positively associated with MI in ME/CFS (β = 0.30, p = 0.003), but not in HP (β = -0.033, p = 0.83) (Figure 8a). In the ME/CFS TSPO PET subsample, factor analysis of ROI V_T_ and K_1_ values yielded two and one latent constructs (LCs), respectively (Supplemental Results, Supplemental Figure 17). hsCRP was positively associated with the V_T_ LC, mainly characterized by a high positive loading of bilateral S1 (β = 0.54, p = 0.006) (Figure 8b). No other associations were found (Supplemental Table 20). Only the associations of hsCRP with MI and V_T_ LC within ME/CFS participants remained significant after covariate adjustment (Supplemental Table 20).

**Figure 8.**
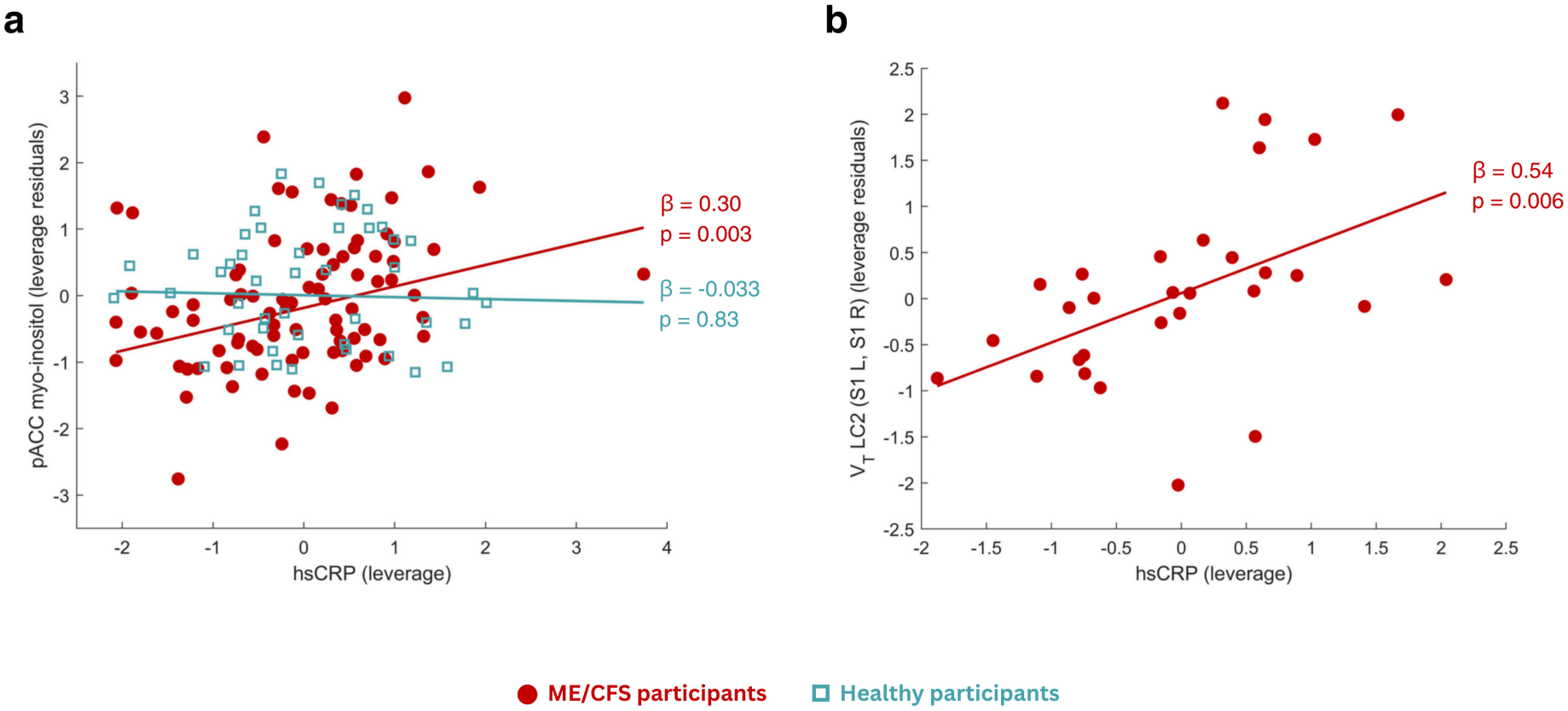
Leverage plots (partial regression plots) of the associations between peripheral inflammatory and neuroinflammatory markers in ME/CFS (magnetic resonance spectroscopy [MRS], *n* = 87; translocator protein [TSPO] PET, *n* = 30) and healthy participants (HP) (MRS, *n* = 46). Axes show residuals after adjustment for scanner type in a and for TSPO binding affinity in b. **a.** High-sensitivity C-reactive protein (hsCRP) at the brain imaging visit (T2) and myo-inositol:water in the pregenual anterior cingulate cortex. A positive association was observed in ME/CFS but not in HP. **b.** hsCRP (T2) and the total distribution volume (V_T_) latent construct (LC), predominantly driven by the primary somatosensory cortex (S1), in ME/CFS participants. β, standardized regression coefficient.

### Sensitivity analysis: IOM subgroup comparison

Frequentist analyses showed very few nominally significant physiological differences between ME/CFS participants meeting and not meeting the 2015 IOM criteria, none of which survived multiple testing correction (Supplemental Tables 21-31, Supplemental Results). Bayesian analyses provided evidence for the null in most physiological outcomes, with moderate evidence (Bayes factors [BF_10_] between 0.10 and 0.33) for 58% of these outcomes (not counting the voxel-wise whole-brain fMRI analyses). Differences in self-reported fatigue outcomes are expected given that the IOM criteria require PEM.

## Discussion

In this deeply phenotyped case-control study, ME/CFS participants showed higher and sustained cognitive and physical fatigue and self-reported stress in the laboratory and daily life, accompanied by peripheral alterations, including a pro-inflammatory cytokine profile, albeit inconsistently, and lower parasympathetic tone. Centrally, univariate analyses showed no group differences in neural stress responses, yet in ME/CFS, multivariate neural stress-response patterns accounted for increased NA, and whole-brain resting-state functional connectivity was altered. Neither MRS nor TSPO PET indicated neuroinflammation, but hsCRP was related to neuroinflammation markers in ME/CFS. Instead, ME/CFS participants showed lower plasma-to-brain tracer influx (K_1_), possibly reflecting decreased BBB permeability, although perfusion effects cannot be excluded. These findings suggest coupled peripheral and central alterations along the immune-brain axis in ME/CFS.

Consistent with core ME/CFS features (2), ME/CFS participants reported significantly greater physical and cognitive fatigue and increased task-induced fatigability than HP. Physical and cognitive fatigue rose from moderate levels at baseline to higher levels following exertion, closely matching Keech et al. (27), and remained elevated for 24 hours in ME/CFS, whereas HP returned to baseline shortly after the tasks. These prolonged fatigue responses align with the fatigue component of PEM. The pronounced cognitive and physical fatigue was corroborated by ecological measures, consistent with the limited existing evidence (45).

At T1 and T3, ME/CFS participants showed elevated concentrations of the pro-inflammatory cytokines IL-6 and TNF-α and the acute phase protein hsCRP. The granulocyte chemoattractant IL-8 was elevated at T1 only. In contrast, IFN-γ was lower than in HP at T1, an unanticipated finding that nonetheless aligns with earlier reports of reduced or unchanged IFN-γ in ME/CFS (7). Such reductions have been linked to disease severity and duration, with milder severities and longer illness durations (> 3 years) often falling below or at the lower end of healthy levels (46, 47). Our study’s high experimental burden likely precluded bed-bound or severely affected patients and, together with the long mean illness duration (103.72 months), may explain this IFN-γ profile. Together with exploratory elevations in erythrocyte sedimentation rate, alpha-2 globulin, and plateletcrit, the absence of upregulated IL-10 and TGF-β may suggest an unresolved pro-inflammatory state (48–51).

Group differences were more pronounced at T1, attenuated at T2, and re-emerged at T3. Because sampling times differed between visits and only single samples were taken, conclusions on stability or dynamics cannot be drawn.

Consistent with previously reported sympathetic predominance and reduced parasympathetic tone during rest and cognitive challenges in ME/CFS (11, 12, 52), we found elevated HR and reduced HRV at rest and during the cognitive task (PASAT), suggesting autonomic dysregulation in ME/CFS.

ME/CFS has repeatedly been associated with HPA-axis hypofunction, with a diminished cortisol awakening response being the most consistent dynamic finding (10), whereas findings on responses to laboratory stressors are mixed (9). Here, salivary cortisol responses to the MAST did not differ between groups, consistent with prior null findings for acute cortisol reactivity (10, 53, 54). Nevertheless, ME/CFS participants reported higher stress in daily life and during stress induction, corroborating evidence of elevated self-reported stress reactivity (55). Such discrepancies are common and may reflect more effective coping in HP (e.g., reappraisal, suppression), lowering self-reported stress (56).

Whole-brain univariate, ROI-based, and Multivoxel Pattern Analysis (MVPA) analyses revealed no significant group differences in stress-related brain activity during the MIST. This contrasts with prior findings of increased vmPFC and BA47 recruitment alongside elevated anxiety in ME/CFS (57), although under different task conditions. Nevertheless, higher NA in ME/CFS participants motivated an exploratory PDM analysis of the brain patterns accounting for this difference.

Two main patterns emerged. Neural stress-response pattern PDM2 was positively associated with higher NA levels in ME/CFS via stronger stress-induced activity in regions implicated in threat appraisal and contextual processing (OFC, perirhinal cortex), affective valuation and mood regulation (sgACC, nucleus accumbens), and neuroendocrine and autonomic arousal regulation (sgACC, medulla, pons). This coincided with reduced activity in regions associated with emotion regulation (vmPFC), interoception (mid-insula), contextual processing (mediodorsal thalamus, perirhinal cortex), and autonomic modulation (pons), which may reflect exhausted or disengaged regulation, allowing NA to rise further. PDM1 was negatively associated with higher NA levels in ME/CFS and showed stronger activity in parasympathetic (medulla, pons) and emotion-regulatory regions (vmPFC), alongside weaker activity in regions implicated in threat appraisal and contextual processing (OFC), affective valuation and mood regulation (striatum), and autonomic arousal modulation (caudal midbrain, cerebellar vermis VI), compatible with regulatory negative-feedback processes.

RRC and graph theoretical resting-state functional connectivity analyses showed no group differences. Although our ROIs were literature-based, these ROI-dependent approaches may miss spatially localized or distributed effects (43). In contrast, data-driven whole-brain fc-MVPA demonstrated that the functional connectivity between somatosensory/interoceptive areas and default mode network (DMN) hubs (posterior cingulate, precuneus, medial prefrontal [mPFC], and inferior parietal regions) was increased in ME/CFS, suggesting heightened internal sensory monitoring in ME/CFS, consistent with findings in chronic somatic pain and experimental pain paradigms (58, 59). Enhanced functional connectivity between the pINS and the lateral prefrontal cortex further suggests stronger interactions between somatosensory-interoceptive processing and regions involved in top-down modulation of sensory and nociceptive information (60).

Neuroinflammation was assessed using two complementary approaches.

First, previously reported, albeit inconsistent, alterations in ACC tCho and MI levels in ME/CFS (18, 19) were not replicated in our pregenual anterior cingulate cortex (pACC) voxel. Bayesian analyses presented anecdotal to moderate evidence for the null hypothesis. Although not conclusive, this is more consistent with absent than with undetected effects. Together with the heterogeneous literature, this does not suggest a globally homogeneous neuroinflammatory metabolic phenotype in ME/CFS (18, 61). Prior studies commonly used creatine rather than water as a reference baseline, assuming constant creatine concentrations, which may not hold in ME/CFS. By using water referencing in a much larger sample, our study provides a more reliable assessment. However, the single voxel and the lower sensitivity and specificity of MRS compared with TSPO PET in the context of neuroinflammation (62) limit interpretability.

The second approach, TSPO PET imaging, which more specifically targets microglial and other inflammatory cells, likewise showed no evidence of neuroinflammation in ME/CFS. As for MRS, Bayesian analyses mostly provided anecdotal to moderate evidence for the null hypothesis. The exception was the bilateral pINS, with strong evidence for lower V_T_ in ME/CFS (significant in the left pINS only). This finding aligns with the most recent ME/CFS ^11^C-PK11195 PET study, which reported numerically, although not significantly, lower TSPO availability than in HP (17).

Although we found no evidence of elevated neuroinflammation in ME/CFS, higher hsCRP was associated with higher MI in ME/CFS participants only, and with V_T_ in S1 in the PET subsample. These associations suggest that immune-brain communication may be altered in ME/CFS despite the absence of a group-level elevation in neuroinflammation markers.

Our findings extend prior TSPO PET studies in ME/CFS through use of a second-generation TSPO tracer with higher signal-to-noise ratio (61), arterial input-based kinetic modeling, and a considerably larger sample. By contrast, Nakatomi et al. (16) relied on an anatomical pseudo-reference region approach known to inflate effect estimates (62), which may explain their positive findings. However, TSPO availability, although currently still the best PET tracer for neuroinflammation, lacks specificity for (activated) microglia (63, 64), so the absence of elevated binding in ME/CFS does not exclude the presence of neuroinflammation.

The lower V_T_ found in our sample may partly reflect lower K_1_, as residual K_1_-V_T_ dependence cannot be excluded in kinetic modeling. The reduced plasma-to-brain tracer influx (K_1_) in ME/CFS participants aligns with reduced TSPO-tracer delivery during peripheral inflammation in other populations (34, 65). Higher CRP has been associated with lower K1 in a mixed sample of HP and participants with depression or schizophrenia (66), consistent with reduced tracer-delivery at higher CRP in depression and after an IFN-α challenge in HP, in which the BBB leakage marker S100β did not change (65). This was interpreted as protective downregulation of barrier permeability rather than classical barrier breakdown (65, 67). As K_1_ depends on both CBF and barrier permeability (65, 66), reduced K_1_ in ME/CFS may reflect decreased BBB permeability, reduced CBF, or both. In our sample, however, K_1_ was not associated with hsCRP (BF_10_ = 0.21; Supplemental Table 20) or pro-inflammatory cytokine levels, although with n=30 statistical power to detect a correlation of the magnitude found in Barzon et al. (66) was limited (51%). Chronic inflammation has been suggested to cause structural barrier changes that persist even after peripheral immune markers decrease (67), which could explain this dissociation, albeit other (inflammatory) factors may also play a role. Although possibly transiently protective, chronic reductions in BBB permeability could disrupt homeostasis by preventing the passage of solutes (e.g., nutrients, metabolites) needed for neuronal function and could impede drug penetration into the brain (65, 67).

Sensitivity analyses adjusting for BMI and physical activity (BMI only for the TSPO PET and resting-state analyses) reduced effect sizes but left most significant case-control differences and the within-group hsCRP-V_T_ and hsCRP-MI associations intact. Exceptions were T1 IL-8, the T2 and T3 cytokine omnibus effect, T3 hsCRP, IL-6, and TNF-α, erythrocyte sedimentation rate, alpha-2 globulin, plateletcrit, HR, HRV, and the V_T_ PLS-DA, which were no longer significant. Many of these markers are indeed known to covary with adiposity and fitness (68, 69). This does not make these differences less relevant, as these factors are common in ME/CFS and may themselves be considered part of the disease process.

Strengths include the large, deeply phenotyped sample and the multimodal integration of laboratory, ambulatory, neuroimaging, and arterial input-based PET measures. However, several limitations apply. *First*, the HP in the TSPO PET subsample were mostly historical (19 of 21). Although scanners and protocols were identical, and sensitivity analyses showed no significant cohort effect (Supplemental Methods), group and cohort remain largely confounded, and a residual cohort effect cannot be excluded. *Second*, the case definition was broad. All participants met the 1994 CDC criteria, but only 36.5% also met the IOM criteria. Sensitivity analyses showed robust evidence that IOM status was not associated with the physiological outcomes, although the reduced sample size limits their power. Comorbid irritable bowel syndrome (IBS) (29.1%) and fibromyalgia (51.4%) were common, reflecting the well-documented diagnostic overlap between functional somatic syndromes rather than a source of confounding (70). Moreover, diagnostic assessment by internists and psychiatrists ensured ME/CFS as the primary diagnosis, with fatigue rather than pain or gastrointestinal symptoms as the main complaint. *Third*, the demanding multi-day protocol may have excluded severely affected individuals, limiting generalizability to the more severe end of the ME/CFS spectrum. However, symptom severity was only marginally lower than in a larger ME/CFS sample from the same center (71), suggesting only a modest skew towards less severely affected participants. *Fourth*, multiple testing corrections were applied within, not across, analyses. *Fifth*, the cross-sectional design precludes conclusions about directionality, and mechanisms are unlikely to be uniform across the heterogeneous ME/CFS population.

Overall, our findings suggest that ME/CFS is a multifactorial disorder with concurrent peripheral, blood-brain interface, and central alterations that may be linked along the immune-brain axis. Together with the absence of evidence for neuroinflammation, this points to a more subtle pathophysiology than a classical peripheral inflammation-neuroinflammatory model and underscores the need to move beyond approaches focusing on singular mechanisms. These outcomes will inform future analyses in this cohort aiming to identify pathophysiological subgroups and treatment targets in this heterogeneous and debilitating condition.

## Data availability

All analysis code is publicly available at https://gin.g-node.org/labgas/proj_cfs-code/src/paper-1-case-control-2026-12-04 (Git tag paper-1-case-control-2026-12-04). README_paper1_JCI.md at the repository root maps every main and supplemental figure and table to the script that produced it. Resting-state analyses were run in the CONN and GraphVar graphical interfaces and JMP and have no scripts beyond the preparation steps; an example JMP script is included. Due to the sensitive nature of the health data, ethical approval conditions (Ethics Committee UZ/KU Leuven, S66452), and the EU General Data Protection Regulation (GDPR), individual-level raw data are not publicly available. Pseudonymized data and analysis outputs are available to qualified researchers for non-commercial research under a data transfer agreement with KU Leuven (contact), held at the same tag in two private DataLad datasets on GIN: labgas/proj_cfs-secondlevel (task fMRI, PET, MRS) and labgas/proj_cfs-rsfmri (resting-state fMRI).

## Author Contributions

Conceptualization: EV, SC, OVdB, KB, LVO, MVDH. Methodology: YD, LQ, IC, KB, LVO, MVDH. Investigation: YD, IC, SD, DVW, KVL, MVDH. Formal analysis: YD, LQ, MH, KC, HE, KD, KV, PD, LVO, MVDH. Data curation: YD, LQ, LVO, MVDH. Resources: EV, SC, KB, LVO, MVDH. Funding acquisition: KB, LVO. Supervision: MVDH. Project administration: YD. Visualization: YD, LQ. Writing – original draft: YD, LQ. Writing – review and editing: IC, EV, SC, MH, KC, HE, KV, OVdB, SD, DVW, KVL, PD, KB, LVO, MVDH.

## AI disclosure

Claude Sonnet 5.5 (Anthropic) was used between January and October 2026 for language editing and formatting, and Claude Opus 5.5 between August and December 2026 to check analysis code and reported statistics, document code, and edit for conciseness. The authors evaluated all output and assume full responsibility for ensuring the integrity and accuracy of AI output presented in this article.

## Conflict-of-interest statement

The authors have declared that no conflict of interest exists.

## Funding

This study was funded by a research project from the Research Foundation - Flanders [FWO, G057921N] to LVO, KB. The study was additionally supported by the Research Foundation - Flanders [FWO SRN W001325N and G026725N]. MVDH is a senior postdoctoral research fellow of the Research Foundation – Flanders [12A7U26N] and funded by Research Fund KU Leuven, Belgium [C14/24/128]. LQ is funded by China Scholarship Council [CSC, No. 202306750011]. The funders had no role in the design, conduct, or reporting of this study.

## Acknowledgements

We thank Greet Vandermeulen, Sophie Wieczorek, Marta Walentynowicz, and Master students Julie Stegen, Silvana Sokolji, Ditte Coopmans, Emily Van der Schueren, Bente Ponsaerts, Karim Tahri, and Caressa Haerts.

## Notes

### Competing Interest Statement

The authors have declared no competing interest.

