## Supplemental material for "A multimodal case-control study characterizing the immune-brain axis in myalgic encephalomyelitis/chronic fatigue syndrome"

### <u>Supplemental Methods</u>

#### Recruitment and screening

The sample size was guided by practical considerations (recruitment and funding). However, a sensitivity power analysis indicated 80% power to detect group differences with small effect sizes ($f^2 = 0.09$) for up to 100 variables in one-way ANOVAs with Holm correction, as well as small effects ($f^2 = 0.13$) for 10 response variables and medium effects ($f^2 = 0.23$) for up to 50 variables by MANOVAs with Holm correction.

#### Measurements

##### *Cognitive and physical fatigue and fatigability*

###### <u>Ecological ambulatory assessment</u>

Ambulatory self-reported cognitive fatigue data were collected by scoring the questions “At the moment I experience brain fog”, “At the moment I experience concentration problems”, “At the moment I feel disoriented”, “At the moment I feel mentally drained”, “At the moment I feel mentally tired”, and “At the moment I experience memory problems” on a NRS ranging from 0 “none” to 10 “absolute maximum”. (1)

Ambulatory self-reported physical fatigue data were collected by scoring the questions “At the moment I feel physically drained”, “At the moment I feel physically tired”, “At the moment I feel heaviness in the legs”, and “My physical energy is” on a NRS ranging from 0 “none” to 10 “absolute maximum”. (1)

##### *Blood readouts*

###### <u>Inflammatory markers</u>

Serum cytokines were quantified on a MESO QuickPlex SQ 120MM instrument (all from Meso Scale Diagnostics, Rockville, MD, USA). Additionally, hsCRP was measured using a latex-enhanced immunoturbidimetry test (COBAS 8000, Hitachi, Tokyo, Japan/Roche Diagnostics, IN, USA).

General health biomarkers included albumin, creatine kinase (CK), hemoglobin, triglycerides, urea, and LDL-, HDL-, and non-HDL-cholesterol analyzed via colorimetry (COBAS 8000, Hitachi, Tokyo, Japan/Roche Diagnostics, IN, USA and XN-1000/XN-2000, Sysmex, Kobe, Hyogo, Japan), ferritin and vitamin B12 analyzed via immunoassays (COBAS 8000, Hitachi, Tokyo, Japan/Roche Diagnostics, IN, USA), hematocrit and plateletcrit measured with XN-1000 and XN-2000 (Sysmex, Kobe, Hyogo, Japan), erythrocyte sedimentation rate (ESR) via aggregation capacity of the erythrocyte measured with capillary photometry (Test1 SDL, Alifax, Polverara, Italy), neutrophil granular intensity (NEUT-GI), neutrophil reactive intensity (NEUT-RI), white blood cell differential, and white blood cell count analyzed with specific lysis, light scattering, and fluorescence (XN-1000 and XN-2000, Sysmex, Kobe, Hyogo, Japan), fasting blood glucose determined with a glucometer (GlucoMen areo, Menarini Diagnostics, Florence, Italy), and proteins after electrophoresis (alpha 1-globulin, alpha 2-globulin, beta-globulin, gamma-globulin) analyzed with capillary zone electrophoresis (Capillarys 3 Octa, Sebia, Lisses, France).

##### *Self-reported, autonomic, and endocrine stress markers*

###### <u>Laboratory-based</u>

Two-channel electrocardiogram (ECG) monitors (Firstbeat Bodyguard 3, Firstbeat Technologies Oy, Jyväskylä, Finland). Extracted interbeat intervals were visually inspected and processed offline using ARTiiFACT software v2.13 (2). Time-domain HRV was quantified as the root mean square of successive RR interval differences (RMSSD). Further, the MAST was applied to evaluate salivary cortisol and self-reported stress responses to psychosocial stress. The MAST is a task using a combination of cold-water hand immersion, mental arithmetic, and social evaluation to induce psychosocial stress (3). Eight saliva samples were collected with commercial collection devices (Salivette Cortisol, Sarstedt Nümbrecht, Germany) and cortisol concentrations were analyzed using an enzyme-linked immunosorbent assay (Cortisol Saliva ELISA, TECAN/IBL International, Hamburg, Germany). Self-reported stress was rated by scoring the stressfulness, painfulness and unpleasantness of the test on a VAS ranging from 0: not at all, to 10: extremely.

##### Ecological ambulatory assessment

Ambulatory self-reported stress and nervousness data were collected by scoring the questions “At the moment, I feel stressed” and “At the moment, I feel nervous” (4, 5). Both questions were scored via an NRS ranging from 0 ‘not at all’ to 100 ‘absolute maximum’.

#### *Neuroimaging: acquisition*

##### $^{18}F$-DPA-714 PET/MR scan

To limit the risk of bias due to non-exchangeability between the historical and current HP, we evaluated Pocock's criteria (6) for the use of historical controls, here applied to historical HP. Our study used 30 ME/CFS participants, 2 current HP, and 19 historical HP from three earlier studies (amyotrophic lateral sclerosis study (n = 4) (7), 22q11 deletion syndrome study (n = 5; unpublished), and early-stage breast cancer study (n = 10) (8)).

The *first criterion* requires that historical controls be HP recruited under the same definition of health as the current HP. This criterion was met. As in the current study, historical HP had no contraindications for PET/MR, i.e., they were not pregnant or lactating, were not claustrophobic, had no back problems, had no condition or implant interfering with MRI, had not been exposed to more than 1 mSv of ionizing radiation in the past 12 months, were not allergic to the radioactive tracer, and were not low-affinity binders of the TSPO radiotracer. All participants were between 18 and 66 years old and had no severe medical or psychiatric conditions and no neurological abnormalities. Powerful anti-inflammatory drugs, like corticosteroids, were exclusion criteria in all studies. All studies obtained ethical approval, and all participants provided written informed consent.

The *second criterion* states that data from historical controls should be collected recently and under the same eligibility requirements. The eligibility criteria were identical across studies, as described above, and the data were collected over a period of approximately seven years. The PET data collection of the current study took place in 2023-2024, and historical HP were assessed between June 2017 and May 2018 (n = 5, 22q11 deletion syndrome study, unpublished), between September 2017 and July 2019 (n = 4) (7), and between May 2019 and August 2020 (n = 10) (8). Because the scanner, the protocol used, and the data processing were identical (Criterion 3), and because there was no link between scan year and the outcomes (Criterion 6), the time span is unlikely to have biased the results.

The *third criterion* requires that the methods of evaluation be the same, which was the case. In all studies, 18-kDa TSPO PET was performed with $^{18}F$-DPA-714 tracer on the same General Electric (GE, Milwaukee, WI, USA) Signa PET/MR, equipped with time-of-flight (TOF) PET and a 3T MRI system, at the same facility (Department of Nuclear Medicine, University Hospitals Leuven/KU Leuven). Sixty-minute dynamic 3D PET scans were acquired simultaneously with MR scanning, including a 3D volumetric T1-weighted BRAVO scan for co-registration. Arterial blood samples were collected during each scan to determine the plasma input function and metabolites, allowing full kinetic modeling. Radioactivity in these samples was assessed with a gamma counter cross-calibrated with the PET/MR scanner. TSPO binding affinity was determined by genotyping the rs6971 polymorphism, and only participants with a high-affinity binder (HAB) or medium-affinity binder (MAB) profile were included in the PET procedure. To ensure that exactly the same procedures were applied, PET data from historical HP were reprocessed from the raw DICOM files for the current study.

The *fourth criterion* concerns the comparability of important characteristics between historical controls and current participants. As in the rest of our study, HP (including historical HP, selected from an existing pool of HP scanned in previous studies) were matched to ME/CFS participants as closely as possible on age, sex, BMI, and TSPO binding affinity. The ME/CFS and HP included in the PET analysis did not differ in age ($F_{1,49} = 1.16$, $p = 0.29$, $BF_{10} = 0.46$; ME/CFS: $M = 43.07$, $SD = 13.27$, healthy: $M = 39.81$, $SD = 13.46$), sex ($\chi^2 = 0.919$, $p = 0.34$, $BF_{10} = 0.41$), or TSPO binding affinity (56.67% HAB in ME/CFS participants vs. 42.86% HAB in HP; $\chi^2 = 0.945$, $p = 0.33$, $BF_{10} = 0.41$). However, like in the full study sample, ME/CFS participants had, on average, a higher BMI ($F_{1,49} = 9.27$, $p = 0.004$, $\eta p^2 = 0.16$, $BF_{10} = 10.52$; ME/CFS: $M = 26.38$, $SD = 4.51$, healthy: $M = 22.90$, $SD = 2.88$). We therefore performed analyses corrected for BMI, which did not alter our conclusions (Supplemental Tables 17 & 18). This criterion was thus largely met.

The *fifth criterion* requires that the studies be conducted within the same organization by largely the same researchers, which was the case. All TSPO PET scans, of both ME/CFS participants and (historical) HP, were performed on the same PET/MR scanner at the UZ/KU Leuven Nuclear Medicine facility by the same technicians. For all studies, DNA extraction from blood samples was performed at the Center for Human Genetics of UZ Leuven, and genetic sequencing at the Genomics Core of UZ Leuven. Moreover, SD, DVW, KVL, and EV, who were investigators of the research projects in which the historical HP were assessed, contributed to the conceptualization, resources, and review and editing of the current study, and KVL was part of the research team of all four studies.

The *sixth criterion* requires that there be no other indications to expect different results, which was the case. Regression analyses of $V_T$ and $K_1$ outcomes on time since scan acquisition (in months), adjusting for TSPO binding affinity, revealed no significant associations (Supplemental Table 1), indicating no evidence of gradual drift over the scanner period. To address the possibility of an abrupt step change between groups, we additionally compared diagnosis-invariant measures of the arterial input function between the ME/CFS participants and the HP (including the historical HP), adjusting for TSPO binding affinity (Supplemental Table 2, Supplemental Figure 2). These included the parent fraction curve parameters (Hill P1, Hill P2, the fitted parent fraction at 50 min, and the goodness of fit of the Hill function [$R^2$, RMSE]), peak concentration, time to peak, concentration at 50 min and area under the curve (0–60 min) of the plasma and whole-blood input curves, with concentrations normalized to the injected dose. Frequentist analyses showed no significant epoch differences for any of these measures (all $p_{unc} > 0.05$ and $q_{FDR} > 0.05$), and Bayesian analyses provided moderate evidence for the absence of a group effect ($BF_{10}$ between 0.10 and 0.33).

Taken together, five criteria were fully met and the fourth was largely met. In line with the full sample, ME/CFS participants had a higher BMI than the HP, which was accounted for in secondary analyses. We therefore considered the historical HP to be exchangeable with the current HP.

#### Statistical analysis

Missing data for the GAD-7, PHQ-9, PHQ-15, CTQ, TEC, CIS-20, FMPS, ISAQ, SF-36, and NCP-Q were imputed with low-rank matrix approximation which strives to factorize an m x n matrix A into matrix B (m x k) and matrix C (k x n), with $k << n$, such that $A \approx BC$. Missing physical activity levels (7.5%) were replaced by the sample median. Data on hsCRP, cytokines, and general health markers were imputed only when participants took part in the entire corresponding test day. Missing data for MIST NA scores, HR and HRV in rest and during the PASAT, laboratory-based cognitive and physical fatigue outcomes, cortisol, and food diary were imputed only when participants completed the respective task. No imputations were performed for any other variable (Supplemental Table 4). Data were evaluated for normality using histogram plots, quantile-quantile plots (Q-Q plots), and the Shapiro-Wilk and Anderson-Darling tests. We tested square root, logarithmic, Box-Cox, Johnson, and SHASH transformations for each variable that deviated from normality and retained the one that best normalized its distribution.

##### *Neuroimaging data*

PLS-DA, a supervised algorithm used for dimensionality reduction and group discrimination, was used for predictive modeling with $V_T$ and $K_1$ as X variables, and group (ME/CFS vs. healthy) as Y variable. X variables were residualized for covariates (binding affinity in the main PLS-DA; binding affinity and BMI in the additional sensitivity analysis) within training folds. Repeated (50x) nested (4 inner- and 4 outer-fold) cross-validation was performed. Model performance was evaluated using AUC as the primary accuracy metric. Sensitivity, specificity, and permutation-based p-value were also reported (5000 permutations). VIP scores ($\geq 1$ considered important), loadings on the latent variable explaining most variance in Y, and standardized weights (mean $\beta$ /SD $\beta$ of the PLS regression coefficients across cross-validation runs and repeats) were used to identify the most important ROIs in the model.

##### *Peripheral inflammatory markers - neuroinflammation coupling*

To reduce the dimensionality of the $V_T$ and $K_1$ data, exploratory factor analysis was performed separately for each outcome, yielding LCs. Bartlett’s test of sphericity was used to assess the sphericity assumption, and the Kaiser-Meyer-Olkin (KMO) test was used to assess sampling adequacy. The number of LCs to retain was based on visual inspection of the eigenvalues (> 1), scree plot, and the cumulative variance criterion (> 65%), obtained via principal component analysis (PCA) on the correlation matrix of the z-scored data. LCs were extracted using maximum likelihood estimation and orthogonally rotated using varimax.

### Supplemental Results

#### Description of sample (Table 1) and variables

ME/CFS and healthy participants (HP) did not differ significantly in prior SARS-CoV-2 infection status (yes/no). However, the experience of residual symptoms related to the infection was significantly higher in ME/CFS ($p = 0.003$, $V = 0.31$). Among previously infected participants, 24.10% of ME/CFS participants reported persistent COVID-related symptoms at the time of study participation, compared with 2.63% of HP. This finding was consistent with the greater self-reported severity of the first SARS-CoV-2 infection observed in the ME/CFS participants ($p = 0.020$, $V = 0.29$) (Supplemental Table 6).

Antidepressants were the most frequently used medication in ME/CFS participants. Selective serotonin reuptake inhibitors (SSRIs) were used by 22.2%, while 17.1% used non-selective antidepressants. Participants were excluded if they used more than one antidepressant type or more than two antidepressants at low doses, assessed on a case-by-case basis. Analgesic use was primarily characterized by non-opioid analgesics-antipyretics, such as paracetamol (18.8%), followed by non-steroidal anti-inflammatory drugs (NSAIDs) (17.1%) and opioids (9.4%). As several medications may affect stress physiology (e.g. corticoids, beta-blockers, opiates, NSAIDs), inclusion required approval from a health-care provider to discontinue or switch medication during the study (Supplemental Table 7).

The following psychiatric comorbidities were observed among ME/CFS participants.
A total of 24.4% met the MINI-S criteria for single depressive episodes in the past, and 22.6% for recurrent depressive episodes in the past. Two participants met the criteria for a current depressive episode. However, these participants were assessed by psychiatrists with specialized expertise in fatigue evaluation at the Multidisciplinary Diagnostic Center for ME/CFS at the University Hospitals Leuven. Based on this assessment, their symptoms were not attributed to major depressive disorder, in accordance with the 1994 Fukuda criteria used for their ME/CFS diagnosis, and they were therefore retained in the analyses. Furthermore, 7.8% met the criteria for panic attacks without panic disorder, and 10.4% for generalized anxiety disorder (details in Supplemental Table 8).

Symptom and health questionnaire data demonstrated significantly higher scores in ME/CFS participants on measures of severity of anxiety ($p < 0.0001$, $\eta p^2 = 0.27$) (9), depressive symptoms ($p < 0.0001$, $\eta p^2 = 0.54$) (10), and somatic symptoms ($p < 0.0001$, $\eta p^2 = 0.57$) (11), (childhood) trauma (Childhood Trauma Questionnaire (CTQ) total: $p = 0.006$, $\eta p^2 = 0.04$; Trauma score: $p < 0.0001$, $\eta p^2 = 0.15$; Trauma impact: $p < 0.0001$, $\eta p^2 = 0.15$) (12, 13), negative affectivity ($p < 0.0001$, $\eta p^2 = 0.22$) (14), perfectionism ($p = 0.004$, $\eta p^2 = 0.05$) (15), fatigue and related behavioral aspects ($p < 0.0001$, $\eta p^2 = 0.63$) (16), and need for controllability and predictability ($p = 0.0001$, $\eta p^2 = 0.083$) (17), alongside lower positive affectivity ($p < 0.0001$, $\eta p^2 = 0.24$) (14), and poorer physical ($p < 0.0001$, $\eta p^2 = 0.73$) and emotional health-related quality of life ($p < 0.0001$, $\eta p^2 = 0.51$) (18, 19). No group differences were found for the Interoceptive Sensitivity and Attention Questionnaire (ISAQ) F1 ($p = 0.55$), assessing sensitivity to neutral bodily sensations, and F2 ($p = 0.63$), evaluating attention to unpleasant bodily sensations (20) (details in Supplemental Table 9 and Supplemental Figure 4).

#### Self-reported stress and heart rate are higher and heart rate variability is lower, but cortisol is unchanged in ME/CFS

##### *Self-reported and endocrine stress markers during the Maastricht Acute Stress Test (MAST)*

We found substantially higher self-reported pain ($F_{1,164} = 65.54$, $p < 0.0001$, $\eta p^2 = 0.29$) and discomfort levels ($F_{1,164} = 30.78$, $p < 0.0001$, $\eta p^2 = 0.16$) in ME/CFS participants compared to HP throughout the Maastricht Acute Stress Test (MAST), including pre-stress baseline (Supplemental Figure 8). The trajectory for pain and discomfort levels throughout the MAST showed differences between groups (group-by-time interaction effect pain: $F_{3,162} = 7.38$, $p = 0.0001$, $\eta p^2 = 0.12$; group-by-time interaction effect discomfort: $F_{3,162} = 3.23$, $p = 0.024$, $\eta p^2 = 0.056$). Planned contrasts revealed a steeper increase in pain and discomfort from pre- to mid-stress in HP compared to ME/CFS participants (t-10 vs. t-05: pain: $t_{164} = 4.48$, $q_{FDR} = 0.0002$; discomfort: $t_{164} = 2.39$, $q_{FDR} = 0.035$).

#### No univariate differences, but multivariate brain response patterns are associated with higher stress-induced negative affect in ME/CFS

fMRI during the Montreal Imaging Stress Task (MIST) was collected in 77 ME/CFS and 57 HP. This included nine HP, recruited between 2022 and 2023 as part of a parallel study in the same laboratory using identical inclusion criteria and scanning procedures, who were added to increase the statistical power (Qiu et al., manuscript in preparation).

Demographic distributions showed no significant differences for age ($F_{1,132} = 0.003$, $p = 0.96$), BMI ($F_{1,132} = 3.34$, $p = 0.070$), and sex ($\chi^2 = 1.12$, $p = 0.29$) between groups in this subsample.

##### *Brain patterns accounting for higher negative affect*

In the analysis additionally adjusted for BMI and physical activity levels, the first two PDMs explained 94% of the cumulative total absolute indirect effect.

*PDM1* was negatively associated with higher negative affect (NA) levels in ME/CFS participants (path ab1 = -1.44), accounting for 67.6% of the total absolute indirect effect (Supplemental Table 14). This effect was driven by hyperactivation in, among others, the temporal pole, ventromedial prefrontal cortex (vmPFC), pons, medulla, perirhinal cortex, and multiple cerebellar lobes, and hypoactivation in, among others, the striatum (nucleus accumbens), pons, and orbitofrontal cortex (OFC) (BA10).

In contrast, *PDM2* was positively associated with higher NA levels (path ab2 = 0.56), explaining 26.4% of the total absolute indirect effect, via elevated responses in regions including the medulla, OFC, perirhinal cortex, and pons, and decreased responses in regions including the vmPFC, mediodorsal thalamus, pons, and the cerebellar anterior lobe. Peak coordinates and cluster information of the PDM analysis are reported in Supplemental Table 15.

#### Altered whole-brain resting-state connectivity, but no univariate differences, in ME/CFS participants

The functional connectome state in ME/CFS was evaluated using various analytical approaches in 68 ME/CFS and 56 HP. This included nine HP, recruited between 2022 and 2023 as part of a parallel study in the same laboratory using identical inclusion criteria and scanning procedures, who were added to increase the statistical power (Qiu et al., manuscript in preparation).

Demographic distributions showed no significant differences for age ($F_{1,122} = 0.20$, $p = 0.66$), BMI ($F_{1,122} = 2.49$, $p = 0.12$), and sex ($\chi^2 = 0.081$, $p = 0.78$) between groups in this subsample. Because physical activity data were unavailable for the 9 HP recruited in the parallel study, fMRI analyses were adjusted for BMI only.

ME/CFS participants demonstrated a nominally stronger connectome centered in the right posterior insula (pINS), although results did not survive FDR corrections (ROI mass = 46.59, $p_{unc} = 0.009$, $p_{FDR} = 0.30$). Case-control differences in connectivity for the right posterior insula were driven by stronger connectivity with the bilateral inferior parietal lobes, right caudate, left middle temporal gyrus, and right dorsolateral prefrontal cortex in ME/CFS compared with HP (Supplemental Figure 10).

For between-group analysis in nodal graph measures, ME/CFS participants demonstrated a nominally higher betweenness centrality in the left anterior midcingulate cortex (aMCC), and a nominally lower betweenness centrality in the right caudate (a measure of how often a node is located along the shortest paths between other nodes, indicating its importance in network traffic (21, 22)). No group differences were demonstrated for clustering coefficient (assessing local segregation), average path length (a measure of local integration), or local efficiency (a measure of how well the node’s neighbors exchange information (21, 22)). None of these effects survived corrections for multiple testing. Case-control differences in the global graph measures were not significant. Results are reported in Supplemental Table 16.

#### Lower plasma-to-brain tracer influx ($K_1$) but no elevated TSPO availability in ME/CFS participants

Total distribution volume ($V_T$) and $K_1$ were assessed in 30 ME/CFS and 21 HP, including 19 historical HP. The historical HP were scanned on the same scanner at the same facility (UZ/KU Leuven Nuclear

Medicine) using an identical scan protocol and were added to increase the statistical power of case-control comparisons of PET measures. Pocock's acceptability criteria for the use of historical participants were met, and sensitivity analyses revealed no cohort effects on $V_T$, $K_1$, or diagnosis-invariant measures of the arterial input function (Supplemental Methods, Supplemental Figure 2).

The groups in this PET subsample did not differ in age ($F_{1,49} = 1.16$, $p = 0.29$), sex ($\chi^2 = 0.919$, $p = 0.34$), and TSPO binding affinity (56.67% HAB (ME/CFS participants) vs. 42.86% HAB (HP), $\chi^2 = 0.945$, $p = 0.33$). However, ME/CFS participants had, on average, a higher BMI ($F_{1,49} = 9.27$, $p = 0.004$, $\eta p^2 = 0.16$).

##### *$^{18}F$-DPA-714 PET $V_T$ outcomes*

PLS-DA, residualized in-fold for BMI in addition to TSPO binding affinity, was applied to evaluate whether $V_T$ across the 14 regions of interest (ROIs) could reliably discriminate groups. The model did however not significantly differentiate ME/CFS from HP (AUC = 0.67, $p_{perm} = 0.091$, sensitivity = 0.71, specificity = 0.50).

##### *$^{18}F$-DPA-714 PET $K_1$ outcomes*

PLS-DA, residualized in-fold for BMI in addition to TSPO binding affinity, was applied to evaluate the predictive value of $K_1$ across the 14 ROIs for group discrimination. The model discriminated groups above chance (AUC = 0.76, $p_{perm} = 0.007$, sensitivity = 0.80, specificity = 0.54). The inner cross-validation loop selected a model with three latent variables (LVs). The first LV explained 82.7% of the variance in X and 14.6% of the variance in Y, the second LV explained 2.6% of the variance in X and 23.4% of the variance in Y, and the third LV explained 2.8% of the variance in X and 5.9% of the variance in Y. The second LV explained the largest variance in Y and showed the highest loadings for the right subgenual cingulate cortex (sgACC), left primary somatosensory cortex (S1), and right hippocampus. ROIs with a Variable Importance in Prediction (VIP) score $\geq 1$ and high standardized weights were the left pINS, bilateral thalami (left: VIP = 0.99), bilateral hippocampi, left S1, bilateral aMCC, and left sgACC, which contributed most to the model (Supplemental Table 18).

#### No alterations in brain choline and myo-inositol concentrations

There were no group differences in age ($F_{1,131} = 0.37$, $p = 0.54$), BMI ($F_{1,131} = 3.04$, $p = 0.084$), sex ($\chi^2 = 2.097$, $p = 0.15$), and education degree ($\chi^2 = 0.76$, $p = 0.38$) in this subsample.

#### Exploratory coupling between peripheral inflammatory and neuroinflammatory markers

Exploratory factor analysis was performed on the $V_T$ values of the 14 ROIs. The suitability of the dataset was confirmed by Bartlett's test of sphericity ($p < 0.0001$) and Kaiser-Meyer-Olkin (KMO) test, with a value of 0.84, aligning with meritorious sampling.

The first two latent constructs (LCs) were retained (eigenvalues: LC1 = 7.79, LC2 = 1.81) and cumulatively accounted for 68.62% of the total variance (LC1: 55.66%, LC2: 12.96%) (Supplemental Figure 17a). The bilateral thalami, bilateral pINS, bilateral anterior insula (aINS), bilateral sgACC, bilateral aMCC, and left hippocampus loaded most strongly on LC1, whereas the bilateral S1 and right hippocampus loaded most strongly on LC2 (Supplemental Figure 17b).

Exploratory factor analysis was performed on the $K_1$ values of the 14 ROIs. The suitability of the dataset was confirmed by Bartlett's test of sphericity ($p < 0.0001$) and KMO test, with a value of 0.94, aligning with marvelous sampling.

One LCs was retained (eigenvalue = 11.43) and accounted for 81.63% of the total variance, with high loadings for all ROIs (0.75-0.96).

#### Sensitivity analysis: IOM subgroup comparison

fMRI during the MIST was collected in 23 ME/CFS participants who met the 2015 IOM criteria and in 47 ME/CFS participants who did not meet the IOM criteria.

ROI analyses of stress-related brain activity during the MIST did not find significant group differences between ME/CFS participants who met and those who did not meet the 2015 IOM criteria. Bayesian analyses indicated evidence in support of the null for all ROIs, with moderate evidence ($BF_{10}$ between 0.10 and 0.33) in 75% of the ROIs (Supplemental Table 28).

Similarly, a whole-brain, voxel-wise general linear model (GLM) analysis across all gray matter voxels showed no significant differences with frequentist statistics ($q_{FDR} < 0.05$). Bayesian statistics, however, identified a few small, scattered clusters with strong evidence for a group difference ($BF_{10} > 10$) (Supplemental Table 29). Nevertheless, $BF_{10}$ was < 1 in 95.9% of gray matter voxels, indicating evidence for the null hypothesis, with moderate evidence for the null ($BF_{10}$ between 0.10 and 0.33) in 83.4 % of the voxels. Strong evidence for the null hypothesis ($BF_{10} < 0.10$) could not be obtained, because $BF_{10}$ with the standard JZS (Cauchy) prior is bound to a floor determined by sample size, in this case 0.131, which is just above the cutoff for strong evidence.

The resting-state connectivity was collected in 21 ME/CFS participants who met the 2015 IOM criteria and in 42 ME/CFS participants who did not meet the IOM criteria. No ROI-to-ROI connectivity results survived FDR corrections.

TSPO PET analyses were performed in 12 ME/CFS participants who met the IOM criteria and 18 ME/CFS participants who did not meet the IOM criteria. No significant group differences between ME/CFS participants who met and who did not meet the 2015 IOM criteria were found in any ROI for $V_T$ and $K_1$. Bayesian analyses showed anecdotal to moderate evidence for the null hypothesis in all ROIs, except the right aMCC, where there was anecdotal evidence for higher $V_T$ in ME/CFS participants who met the IOM criteria ($BF_{10} = 1.72$) (Supplemental Table 30).

MRS analyses were performed in 29 ME/CFS participants who met the IOM criteria and 53 ME/CFS participants who did not meet the IOM criteria. No significant group differences were found. Bayesian statistics showed anecdotal to moderate evidence for the null for all metabolites (Supplemental Table 31).

### Supplemental Figures

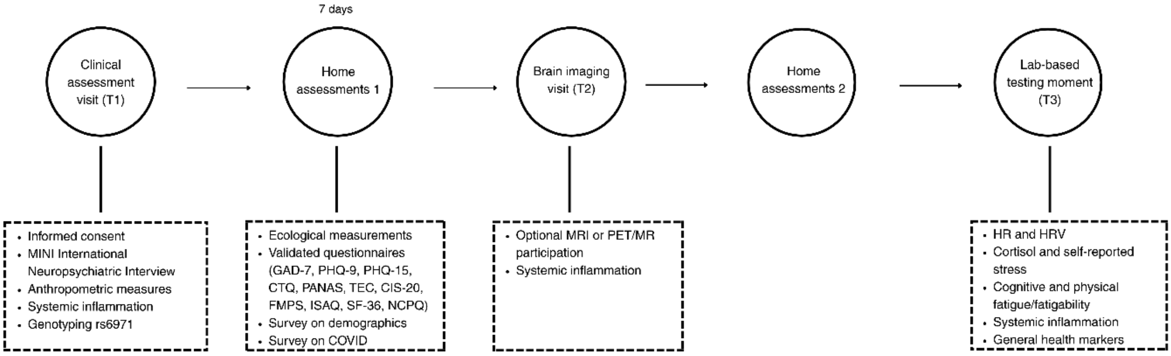


**Supplemental Figure 1. Overview of study design, previously published in Dooms et al. (23) CIS-20 = Checklist Individual Strength-20, CTQ = Childhood Trauma Questionnaire, FMPS = Frost Multidimensional Perfectionism Scale, GAD-7 = Generalized Anxiety Disorder-7, HR = heart rate, HRV = heart rate variability, ISAQ = Interoceptive Sensitivity and Attention Questionnaire, MRI = magnetic resonance imaging, NCP-Q = Need for Controllability and Predictability questionnaire, PANAS = Positive and Negative Affect Schedule, PET/MR = positron emission tomography/magnetic resonance, PHQ-9 = Patient Health Questionnaire-9, PHQ-15 = Patient Health Questionnaire-15, SF-36 = 36-Item Short Form Health Survey, TEC = Traumatic Experience Checklist**

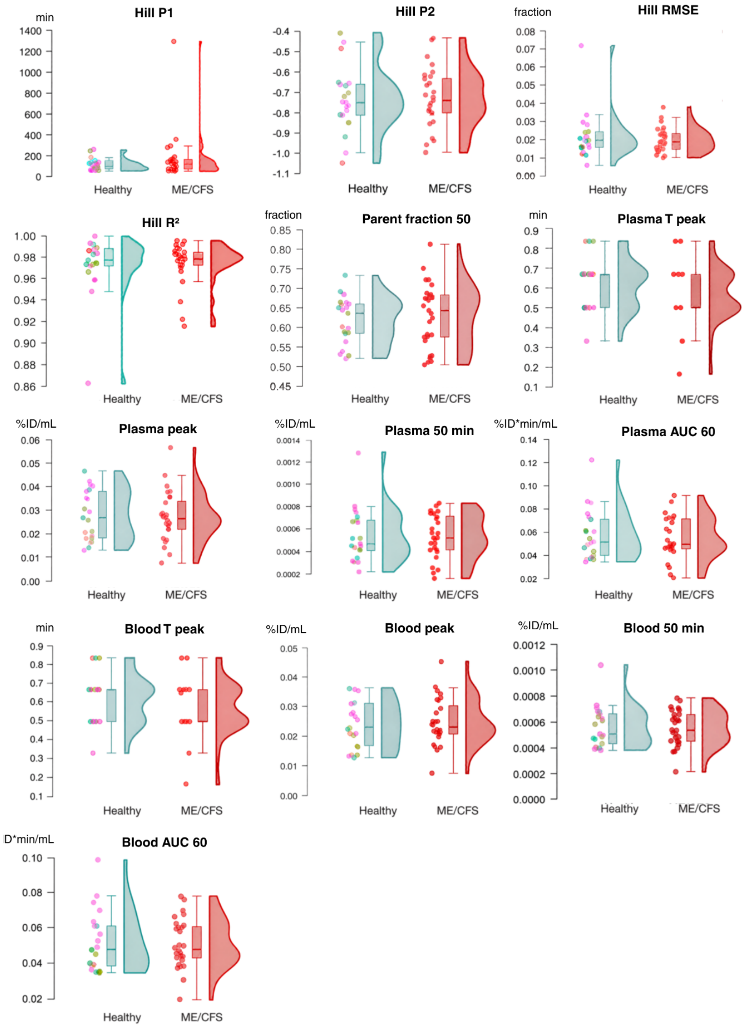


**Supplemental Figure 2. Raincloud plots of the case-control differences for arterial input function measures derived from 18F-DPA-714 PET data in ME/CFS participants and healthy participants (HP).** Panels show the parameters of the Hill function fitted to the parent fraction, $f(t) = 1/(1 + (P1/t)^{P2})$ (P1: time to 50% intact tracer, P2: slope), the goodness of fit (RMSE, $R^2$), the fitted parent fraction at 50 min, and the peak concentration, time to peak, concentration at 50 min and area under the curve (AUC, 0-60 min) of the plasma and whole-blood input curves. Concentrations were normalized to the injected dose and are expressed as percentage of injected dose per mL (%ID/mL, AUC: %ID·min/mL). Each graph shows untransformed observed data, whereas statistical significance was derived from transformed data. The boxplot whiskers extend to values within the Q1 - 1.5 x IQR and Q3 + 1.5 x IQR. The density plots extend to the minimum and maximum values. Dots represent individual data points. ME/CFS participants are shown in red. HP are color-coded by study. Pink, historical HP from the early-stage breast cancer study (8), orange, HP collected in this ME/CFS study, olive, HP from the 22q11 deletion syndrome study (unpublished), and turquoise from the amyotrophic lateral sclerosis study (7). Statistical significance was evaluated with Analyses of Variance (ANOVAs), except for plasma and blood time to peak, which were analyzed with ordinal logistic regression because of their discrete distribution (limited by blood sampling times). Bayesian ANOVAs were performed as complementary analyses (for all variables except time to peak). All analyses were adjusted for TSPO binding affinity, and frequentist results were corrected for multiple comparisons with Storey’s positive FDR. Healthy = healthy participants, ME/CFS = Myalgic Encephalomyelitis/Chronic Fatigue Syndrome participants

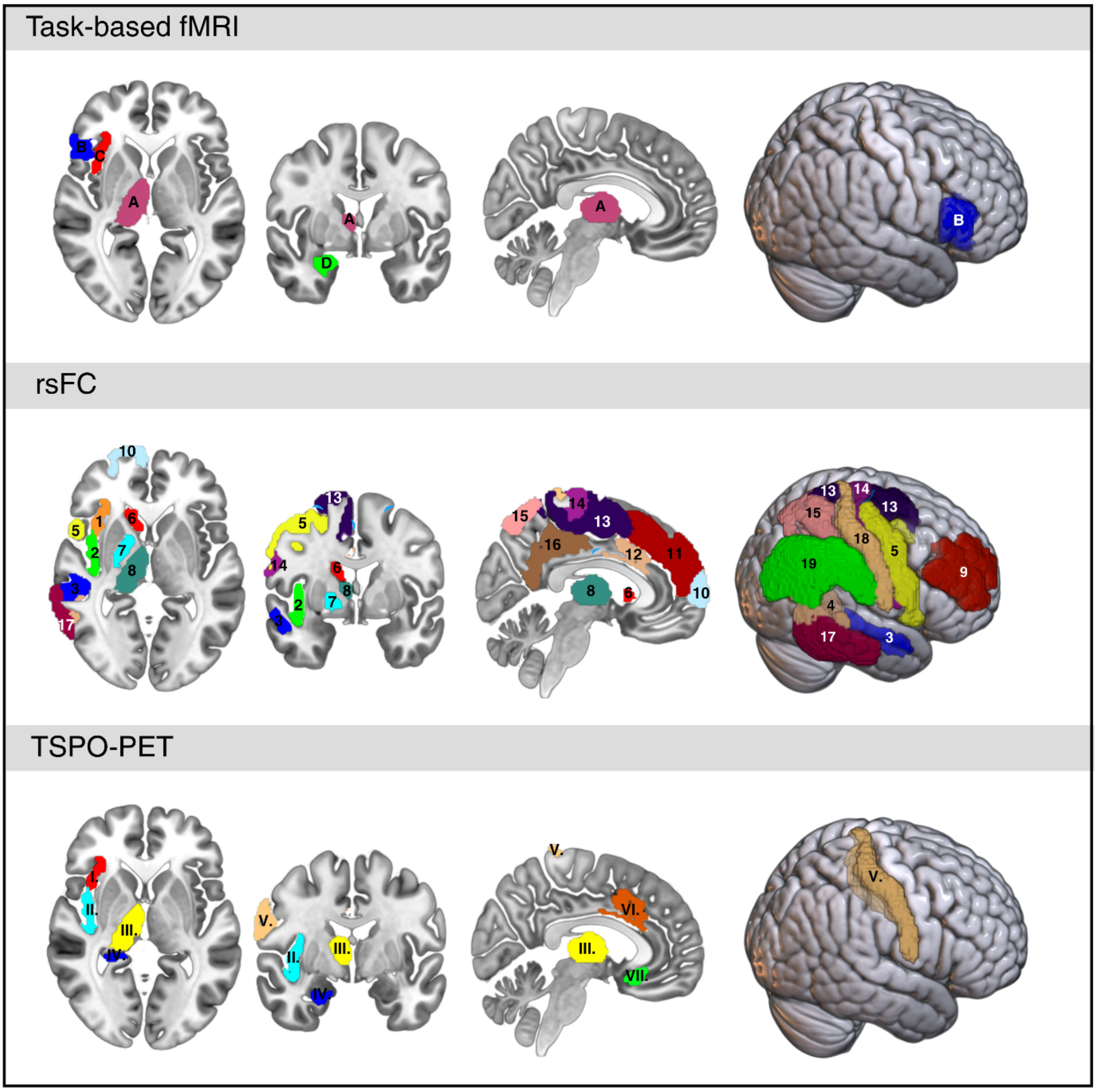


**Supplemental Figure 3. Overview of the regions of interest (ROIs) included in the neuroimaging analyses.** Each ROI is shown unilaterally, although all ROIs were defined bilaterally. ROIs for functional magnetic resonance imaging (fMRI) during the Montreal Imaging Stress Task (MIST): A = thalamus, B = inferior frontal gyrus, C = anterior insula (aINS), D = amygdala. ROIs for resting-state fMRI (rsfMRI): 1 = aINS, 2 = pINS, 3 = auditory association cortex, 4 = temporal parietal occipital junction (TPOJ), 5 = premotor cortex, 6 = caudate, 7 = globus pallidus, 8 = thalamus, 9 = dorsolateral prefrontal cortex (dlPFC), 10 = frontal pole, 11 = dorsomedial prefrontal cortex (dmPFC), 12 = anterior mid-cingulate cortex (aMCC), 13 = somatomotor paracentral cortex, 14 = primary motor cortex (M1), 15 = superior parietal lobe (SPL), 16 = precuneus, 17 = middle temporal gyrus (MTG), 18 = primary somatosensory cortex (S1), 19 = inferior parietal lobe (IPL). ROIs for translocator protein-positron-emission tomography (TSPO-PET): I. = aINS, II. = posterior insula (pINS), III. = thalamus, IV. = hippocampus, V. = primary somatosensory cortex (S1), VI. = anterior midcingulate cortex (aMCC), VII. = subgenual cingulate cortex (sgACC).

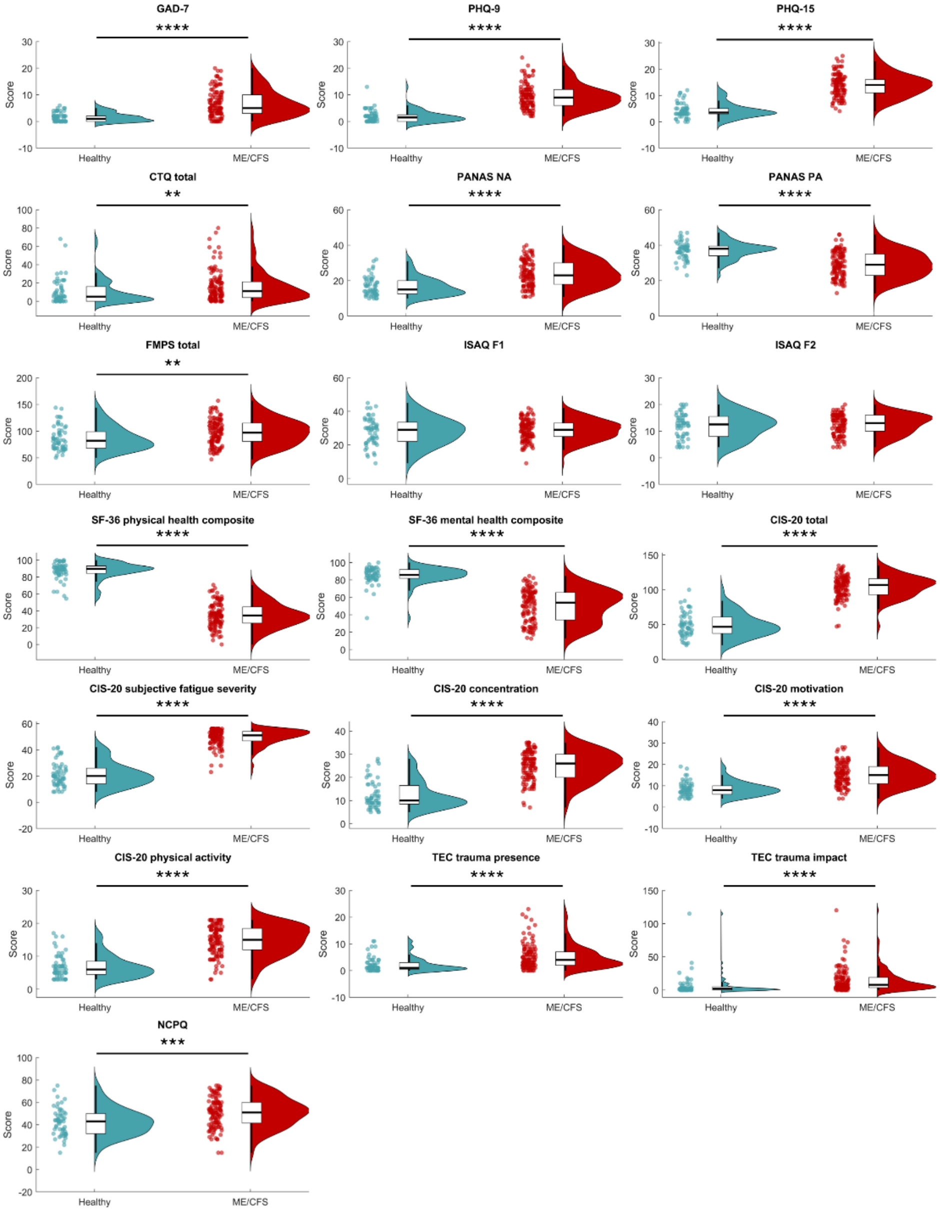



**Supplemental Figure 4. Distributions of the health and symptom questionnaires in ME/CFS (n = 117; red) and healthy participants (n = 56; blue).** Graphs show the distributions of untransformed observed data, whereas statistical significance was derived from transformed data. Transformations were applied to reduce the influence of statistical outliers. The boxplot whiskers extend to values within the Q1 - 1.5 x IQR and Q3 + 1.5 x IQR. The density plots extend to the minimum and maximum values. Statistical significance for case-control differences was evaluated with one-way ANOVAs. The asterisk (*) indicates significant case-control results: **$p < 0.01$, ***$p < 0.001$, ****$p < 0.0001$. CIS-20 = Checklist Individual Strength-20, CTQ = Childhood Trauma Questionnaire, FMPS = Frost Multidimensional Perfectionism Scale, GAD-7 = Generalized Anxiety Disorder-7, ISAQ = Interoceptive Sensitivity and Attention Questionnaire, NCP-Q = Need for Controllability and Predictability questionnaire, PANAS = Positive and Negative Affect Schedule, PHQ-9 = Patient Health Questionnaire-9, PHQ-15 = Patient Health Questionnaire-15, SF-36 = 36-Item Short Form Health Survey, TEC = Traumatic Experience Checklist

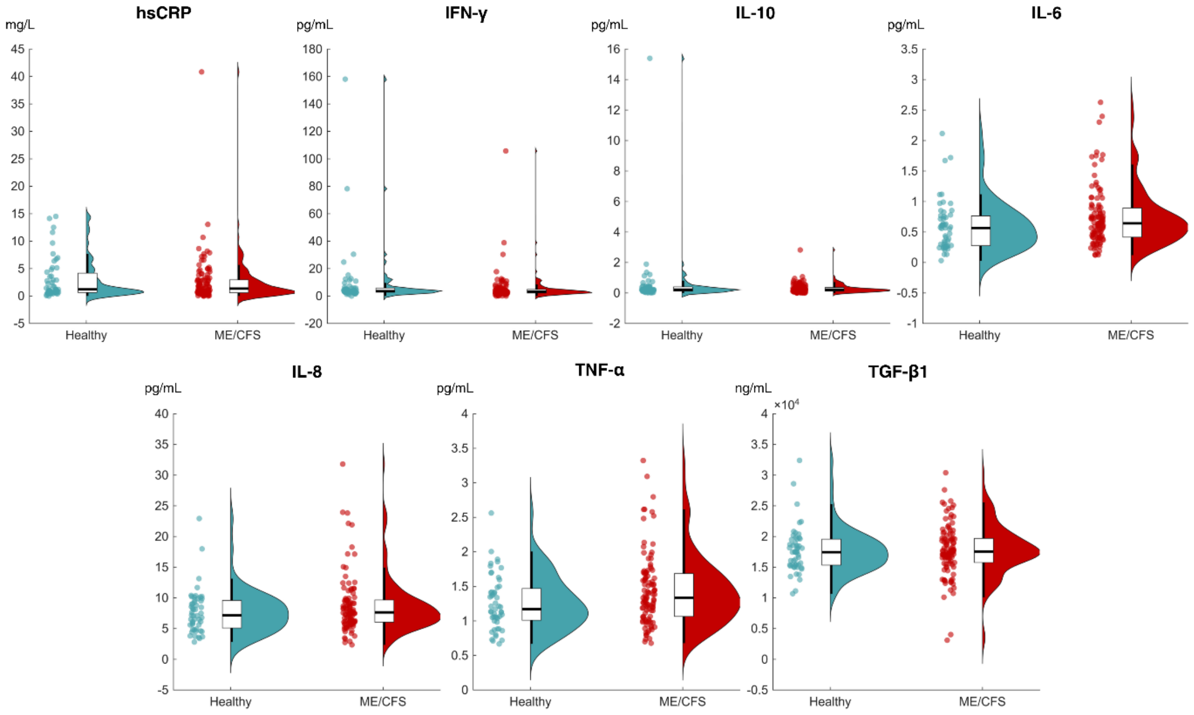



**Supplemental Figure 5. Raincloud plots of the case-control differences for the inflammatory variables post-scanning (T2) in ME/CFS (n = 106) and healthy participants (HP) (n = 51).** Each graph shows untransformed observed data, whereas statistical significance was derived from transformed data. Transformations were applied to reduce the influence of statistical outliers. The boxplot whiskers extend to values within the Q1 - 1.5 x IQR and Q3 + 1.5 x IQR. The density plots extend to the minimum and maximum values. Statistical significance for case-control differences was evaluated with a one-way multivariate analysis of variance (MANOVA) and follow-up ANOVAs with Storey's positive FDR correction ($q_{FDR} < 0.05$). hsCRP = high sensitivity C-reactive protein

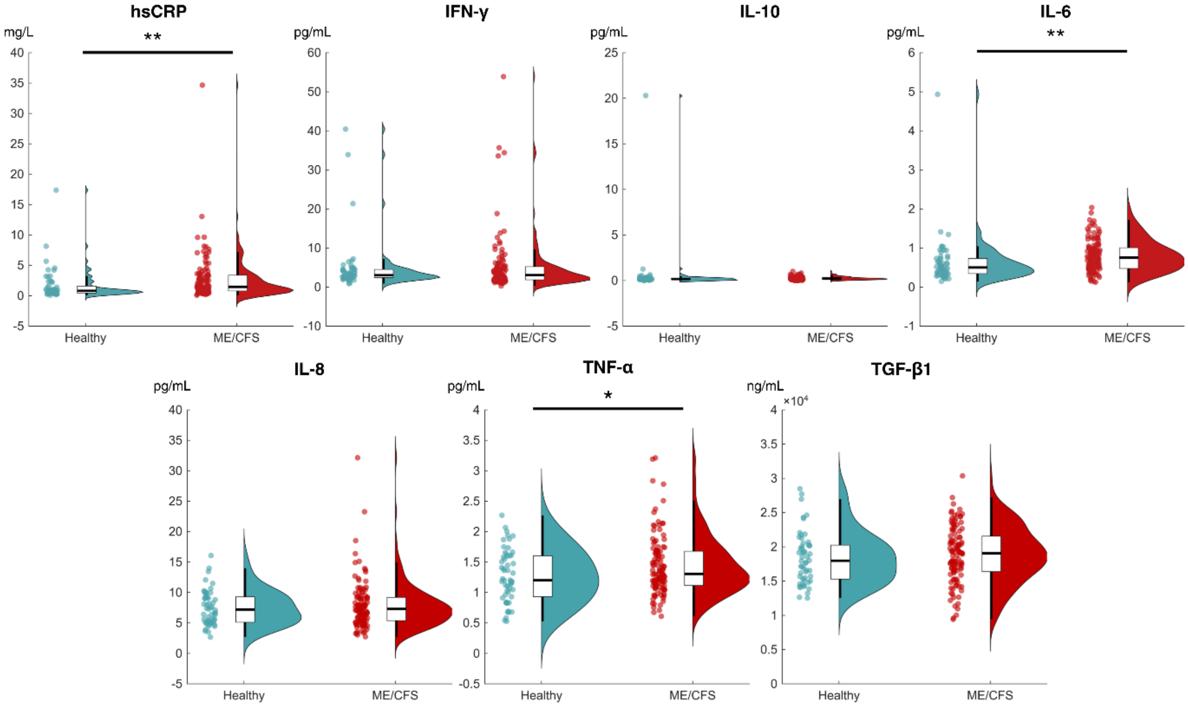


**Supplemental Figure 6. Raincloud plots of the case-control differences for the inflammatory variables post-experimental test day (T3; including electrocardiogram measurements, the Maastricht Acute Stress Test, and fatigue induction) in ME/CFS (n = 111) and healthy participants (HP) (n = 54).** Each graph shows untransformed observed data, whereas statistical significance was derived from transformed data. Transformations were applied to reduce the influence of statistical outliers. The boxplot whiskers extend to values within the Q1 - 1.5 x IQR and Q3 + 1.5 x IQR. The density plots extend to the minimum and maximum values. Statistical significance was evaluated with a one-way multivariate analysis of variance (MANOVA) and follow-up ANOVAs with Storey’s positive FDR correction (*$q_{FDR} < 0.05$, **$q_{FDR} < 0.01$). hsCRP = high sensitivity C-reactive protein, Healthy = healthy participants, ME/CFS = Myalgic Encephalomyelitis/Chronic Fatigue Syndrome participants

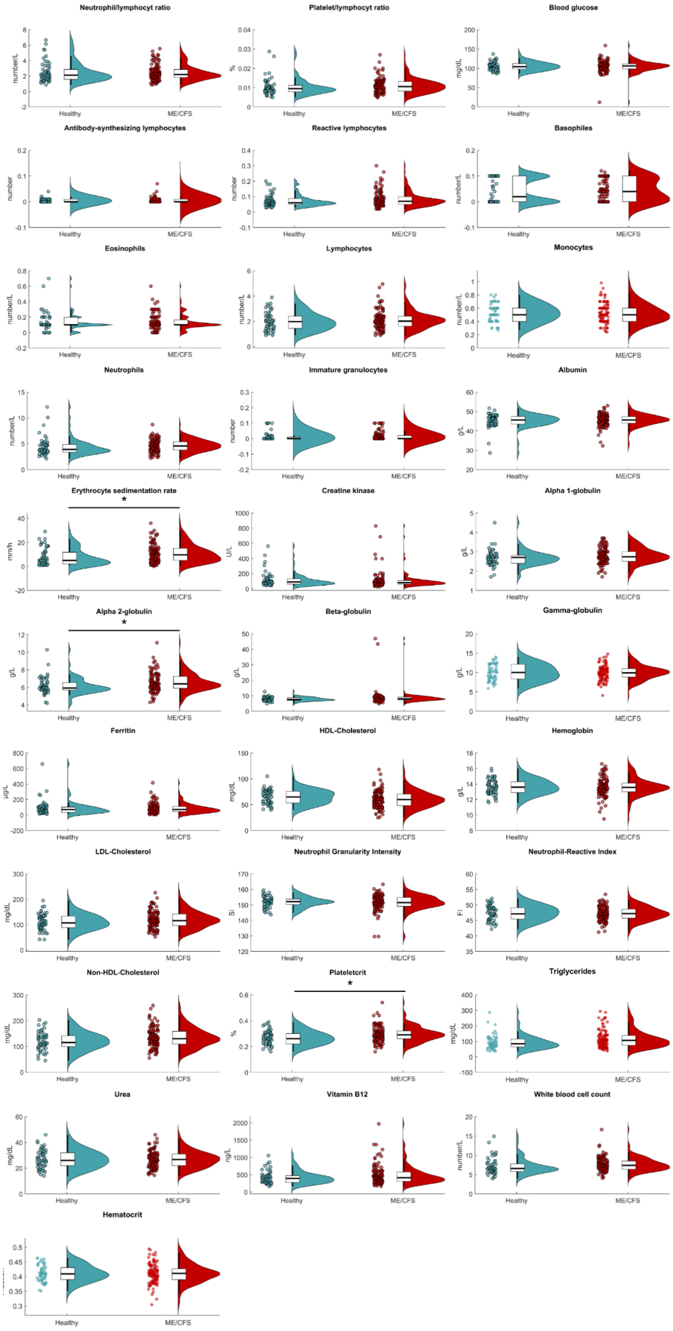


**Supplemental Figure 7. Raincloud plots of the case-control differences for the general health markers post-experimental test day (T3; including electrocardiogram measurements, the Maastricht Acute Stress Test, and fatigue induction) in ME/CFS (n = 111) and healthy participants (HP) (n = 55).** Each graph shows untransformed observed data, whereas statistical significance was derived from transformed data. Transformations were applied to reduce the influence of statistical outliers. The boxplot whiskers extend to values within the Q1 - 1.5 x IQR and Q3 + 1.5 x IQR. The density plots extend to the minimum and maximum values. Statistical significance was evaluated with a one-way multivariate analysis of variance (MANOVA) and follow-up ANOVAs with Storey’s positive FDR correction. The asterisk (*) indicates a significant group difference (*$q_{FDR} < 0.05$). Healthy = healthy participants, ME/CFS = Myalgic Encephalomyelitis/Chronic Fatigue Syndrome participants

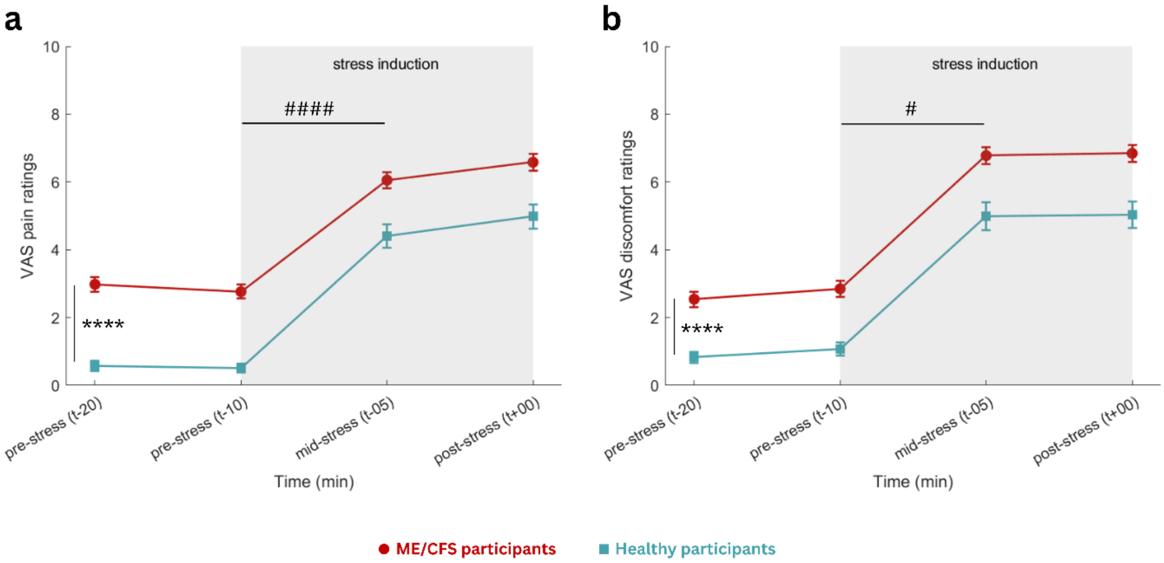


**Supplemental Figure 8. Pain and discomfort ratings before and during acute stress induction by the Maastricht Acute Stress Test (MAST) in the ME/CFS participants (n = 111) vs. healthy participants (n = 55).** The graphs show untransformed observed data, whereas statistical significance was derived from transformed data. Transformations were applied to reduce the influence of statistical outliers. Error bars visualize +/- standard error (SE). Statistical significance for case-control differences was evaluated with marginal linear mixed model analyses and planned contrasts. The asterisk (*) indicates significant case-control results (main effect): ****$p < 0.0001$. The number sign (#) indicates significant results for planned between-group contrasts, that is, differences between groups for the indicated time intervals: #$q_{FDR} < 0.05$ and ####$q_{FDR} < 0.0001$. **a.** Pain ratings. **b.** Discomfort ratings. VAS = visual analog scale

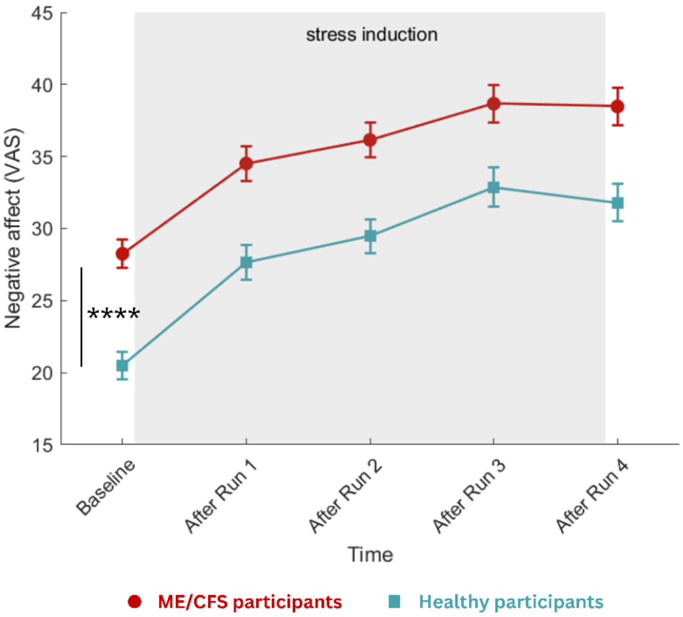


**Supplemental Figure 9. Negative affect (NA) ratings during the Montreal Imaging Stress Task (MIST) in ME/CFS (n = 72) vs. healthy participants (n = 56).** The graphs show untransformed observed data, whereas statistical significance was derived from transformed data. Transformations were applied to reduce the influence of statistical outliers. Error bars visualize +/- standard error (SE). The shaded area indicates periods of stress induction. Statistical significance was evaluated with a marginal linear mixed model adjusted for scanner type. The asterisk (*) indicates the significant main group effect: ****$p < 0.0001$. VAS = visual analog scale

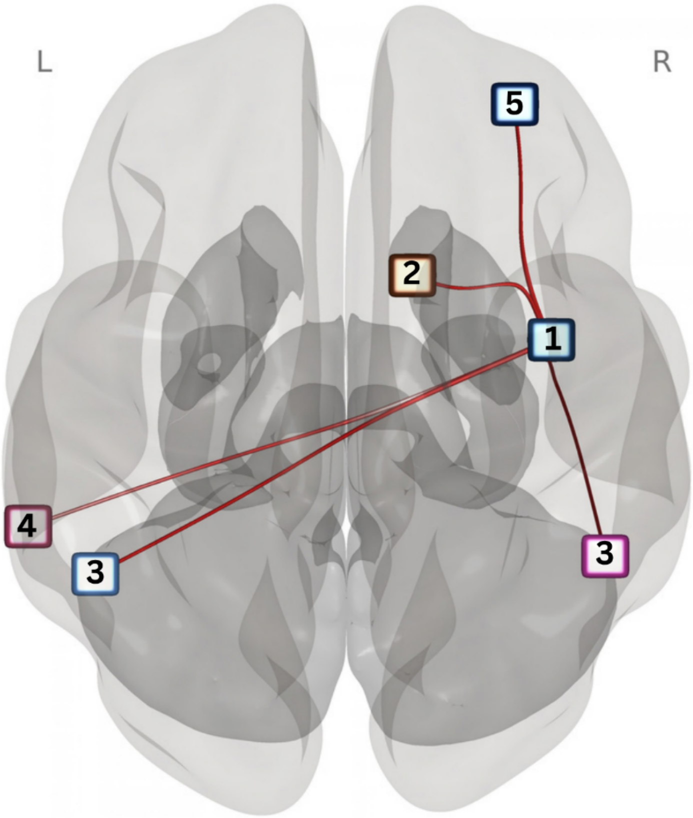


**Supplemental Figure 10. Uncorrected region of interest (ROI)-level thresholded (ROI mass/intensity) results demonstrating differences in brain connectivity between ME/CFS (n = 68) and healthy participants (n = 56) for the right posterior insula (1) driven by stronger connectivity with right caudate (2), bilateral inferior parietal lobe (3), left middle temporal gyrus (4), and right dorsolateral prefrontal cortex (5) evaluated with ROI-ROI functional connectivity analyses.** Results did not survive $p_{FDR} < 0.05$ correction.

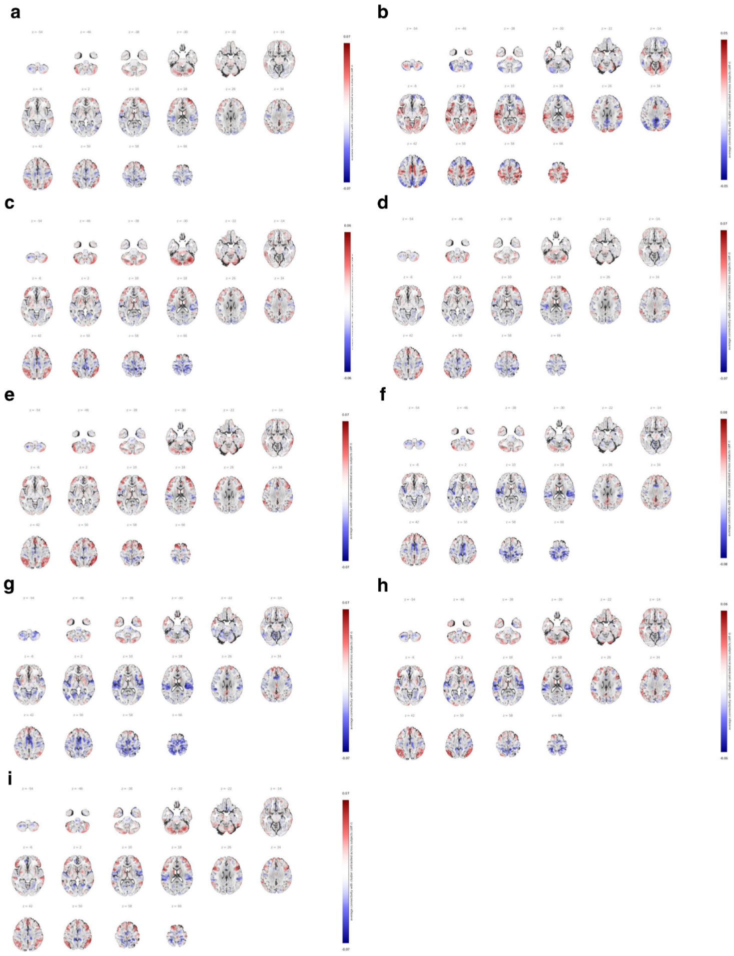


**Supplemental Figure 11. Functional Connectivity Multivariate Pattern Analysis (fc-MVPA) identified areas across the whole brain in which connectivity with the rest of the brain differed between ME/CFS (n = 68) and healthy participants (HP) (n = 56).** **a**. The right superior parietal lobule (peak Montreal Neurological Institute [MNI] coordinates [x, y, z] = [30, -42, 64]; k = 1026 voxels; TFCE = 189.18; $p_{unc} = 0.003$; $p_{FWE} = 0.021$). **b.** The right cerebellar crus I (peak MNI coordinates [x, y, z] = [38, -72, -32]; k = 577 voxels; TFCE = 180.79; $p_{unc} = 0.003$; $p_{FWE} = 0.025$). **c.** The right primary somatomotor cortex (peak MNI coordinates [x, y, z] = [38, -14, 36]; k = 670 voxels; TFCE = 178.66; $p_{unc} = 0.003$; $p_{FWE} = 0.027$). **d.** The right extending to left supplementary motor area (peak MNI coordinates [x, y, z] = [4, 0, 60]; k = 494 voxels; TFCE = 172.60; $p_{unc} = 0.004$; $p_{FWE} = 0.032$). **e.** The left somatomotor opercular cortex (peak MNI coordinates [x, y, z] = [-60, -20, 16]; k = 19 voxels; TFCE = 159.19; $p_{unc} = 0.005$; $p_{FWE} = 0.048$). **f.** The left somatomotor opercular cortex (peak MNI coordinates [x, y, z] = [-40, -20, 18]; k = 6 voxels; TFCE = 158.47; $p_{unc} = 0.006$; $p_{FWE} = 0.049$). **g.** The left posterior insula (peak MNI coordinates [x, y, z] = [-34, -16, 18]; k = 10 voxels; TFCE = 158.17; $p_{unc} = 0.006$; $p_{FWE} = 0.049$), **h.** The left early auditory area (peak MNI coordinates [x, y, z] = [-42, -34, 14]; k = 11 voxels; TFCE = 158.06; $p_{unc} = 0.006$; $p_{FWE} = 0.049$), **i.** The left somatomotor opercular cortex (peak MNI coordinates [x, y, z] = [-54, -18, 14]; k = 7 voxels; TFCE = 157.86; $p_{unc} = 0.006$; $p_{FWE} = 0.049$). Between-group differences were characterized by stronger connectivity between the identified clusters and other regions in the brain (red), and weaker connectivity between the clusters and other areas in the brain (blue) in ME/CFS participants compared to HP. The color bars indicate Fisher-transformed correlation coefficients.

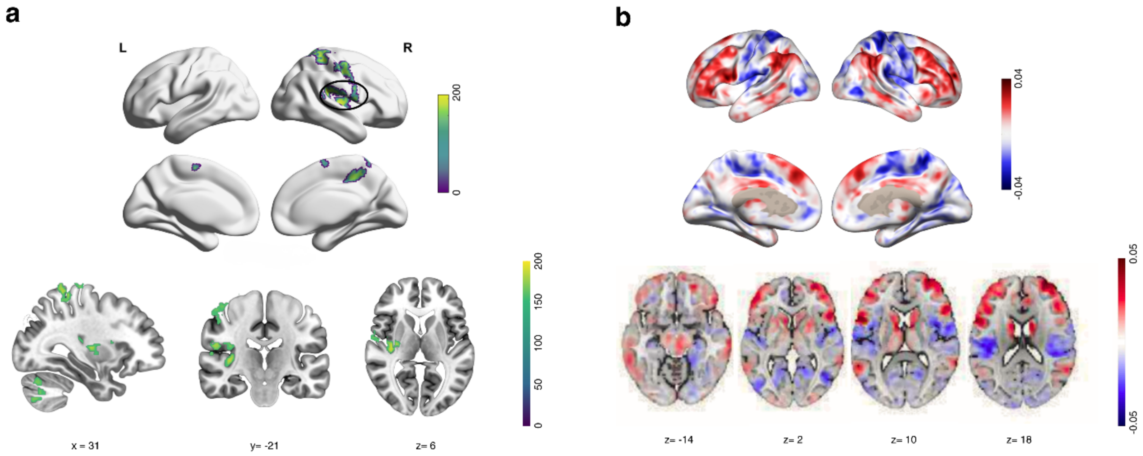


**Supplemental Figure 12. Functional connectivity multivariate pattern analysis (fc-MVPA) as a data-driven approach in ME/CFS (*n* = 68) and healthy participants (*n* = 56), adjusted for BMI.** Results were thresholded at $p_{FWE} < 0.05$. **a.** Ten distinct fc-MVPA clusters. The largest cluster is indicated by the black circle (right posterior insula [pINS] and somatomotor opercular cortex; peak Montreal Neurological Institute [MNI] coordinates [x, y, z] = [38, -20, 4], k = 1057 voxels; TFCE = 191.67; PFWE = 0.022). Other clusters were located in the early auditory area, right superior parietal lobule, right anterior precuneus, right cerebellar crus I, right cerebellar crus II, right primary somatomotor cortex, right supplementary motor area, left cingulate motor area, right premotor cortex. Color bars indicate threshold-free cluster enhancement (TFCE) scores. **b.** Post hoc seed-based analyses indicated that between-group differences were characterized by stronger connectivity between the right pINS cluster and medial and lateral (pre)frontal, inferior temporal, posterior cingulate, precuneus, and inferior parietal areas in ME/CFS participants (red), and by weaker connectivity with the left pINS, bilateral parietal operculum, superior parietal lobule extending to the precuneus, pre- extending to postcentral gyrus, the supplementary motor areas extending to the midcingulate cortex, and occipital areas (blue). Color bars indicate Fisher-transformed correlation coefficients. Color bars indicate Fisher-transformed correlation coefficients.

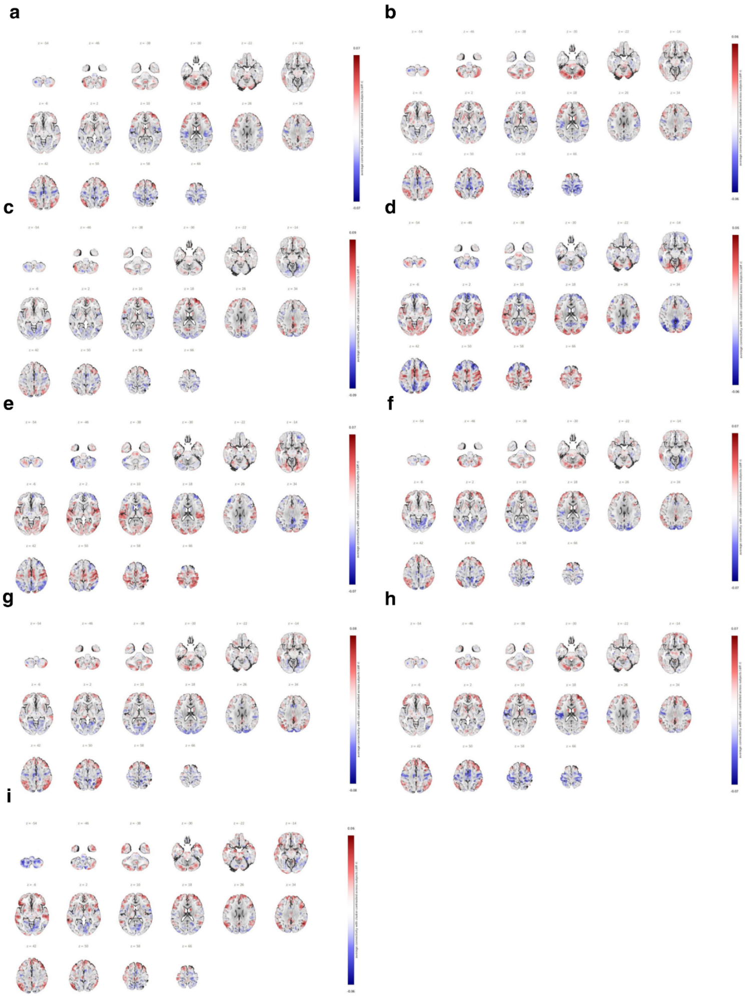



**Supplemental Figure 13. Functional Connectivity Multivariate Pattern Analysis (fc-MVPA) identified areas across the whole brain in which connectivity with the rest of the brain differed between ME/CFS (n = 68) and healthy participants (HP) (n = 56), adjusted for BMI. a.** The right superior parietal lobule (peak Montreal Neurological Institute [MNI] coordinates [x, y, z] = [30, -42, 64]; k = 638 voxels; TFCE = 182.80; $p_{unc} = 0.003$; $p_{FWE} = 0.026$). **b.** The right primary somatomotor cortex (peak MNI coordinates [x, y, z] = [38, -14, 36]; k = 583 voxels; TFCE = 175.10; $p_{unc} = 0.004$; $p_{FWE} = 0.032$). **c.** The right anterior precuneus (peak MNI coordinates [x, y, z] = [14, -38, 44]; k = 230 voxels; TFCE = 172.33; $p_{unc} = 0.004$; $p_{FWE} = 0.036$). **d.** Right cerebellar crus II (peak MNI coordinates [x, y, z] = [32, -74, -50]; k = 91 voxels; TFCE = 169.69; $p_{unc} = 0.004$; $p_{FWE} = 0.039$). **e.** Right cerebellar crus I (peak MNI coordinates [x, y, z] = [38, -72, -32]; k = 64 voxels; TFCE = 168.04; $p_{unc} = 0.004$; $p_{FWE} = 0.041$). **f.** The right supplementary motor area (peak MNI coordinates [x, y, z] = [4, -2, 62]; k = 34 voxels; TFCE = 159.96; $p_{unc} = 0.006$; $p_{FWE} = 0.048$). **g.** The right superior premotor cortex (peak MNI coordinates [x, y, z] = [42, -6, 66]; k = 18 voxels; TFCE = 159.44; $p_{unc} = 0.006$; $p_{FWE} = 0.049$). **h.** The left cingulate motor area (peak MNI coordinates [x, y, z] = [-6, -14, 58]; k = 14 voxels; TFCE = 158.86; $p_{unc} = 0.006$; $p_{FWE} = 0.049$). **i.** The right early auditory area (peak MNI coordinates [x, y, z] = [54, -16, 4]; k = 2 voxels; TFCE = 158.55; $p_{unc} = 0.006$; $p_{FWE} = 0.0497$). Between-group differences were characterized by stronger connectivity between the identified clusters and other regions in the brain (red), and weaker connectivity between the clusters and other areas in the brain (blue) in ME/CFS participants compared to HP. The color bars indicate Fisher-transformed correlation coefficients.

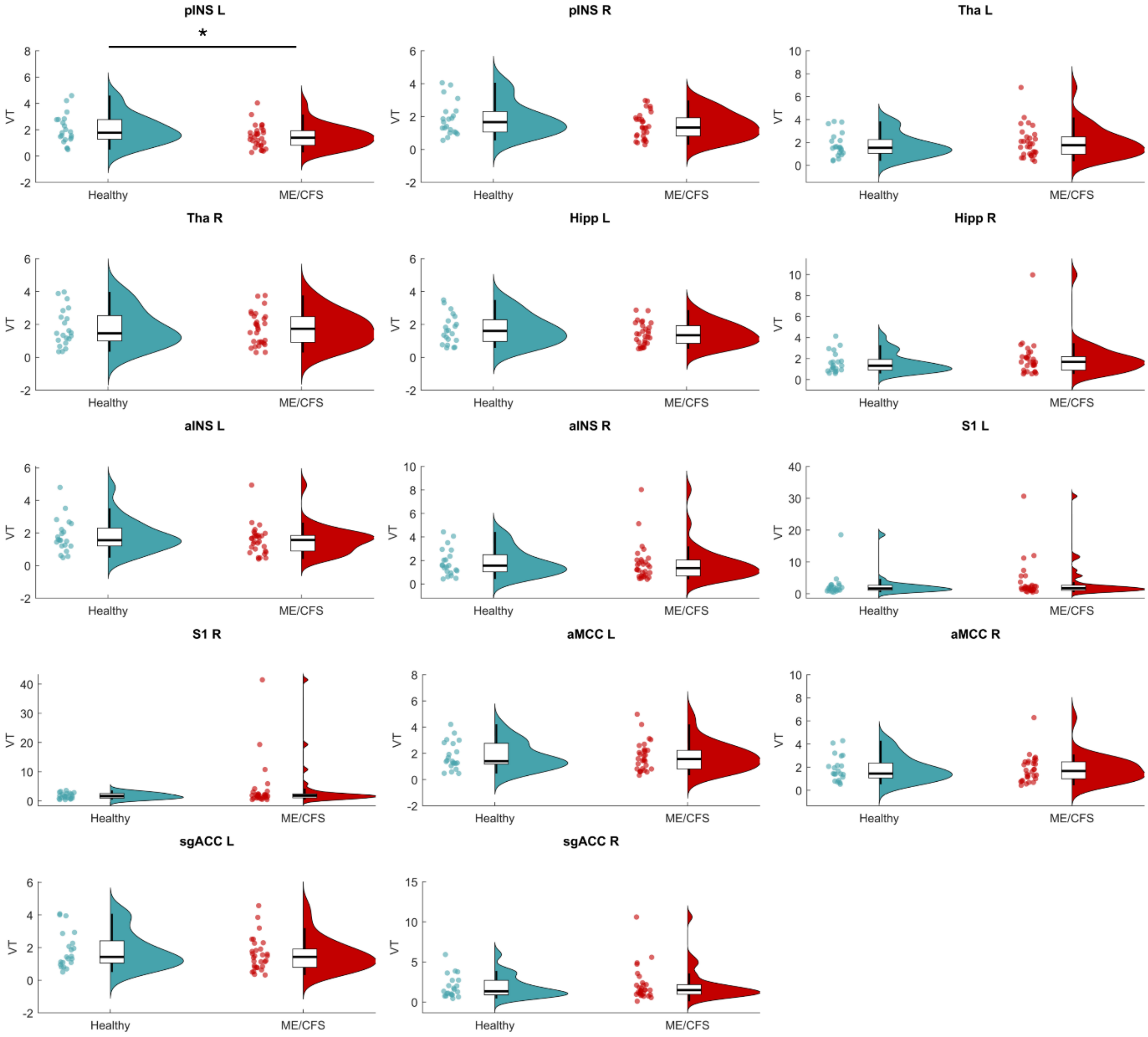


**Supplemental Figure 14. Raincloud plots of the case-control differences for total distribution volume ($V_T$), a proxy for neuroinflammation, derived from kinetic modeling of $^{18}F$-DPA-714 translocator protein PET (TSPO PET) data in ME/CFS (n = 30) and healthy participants (n = 21).** Each graph shows untransformed observed data, whereas statistical significance was derived from transformed data. Transformations were applied to reduce the influence of statistical outliers. The boxplot whiskers extend to values within the Q1 - 1.5 x IQR and Q3 + 1.5 x IQR. The density plots extend to the minimum and maximum values. Statistical significance was evaluated with a one-way multivariate analysis of variance (MANOVA) and follow-up ANOVAs, adjusted for TSPO binding affinity and corrected for multiple comparisons with Storey’s positive FDR. The asterisk (*) indicates a significant group difference ($q_{FDR} < 0.05$). aINS = anterior insula, aMCC = anterior midcingulate cortex, Hipp = hippocampus, pINS = posterior insula, sgACC = subgenual anterior cingulate cortex, S1 = primary somatosensory cortex, Tha = thalamus, Healthy = healthy participants ME/CFS = Myalgic Encephalomyelitis/Chronic Fatigue Syndrome participants

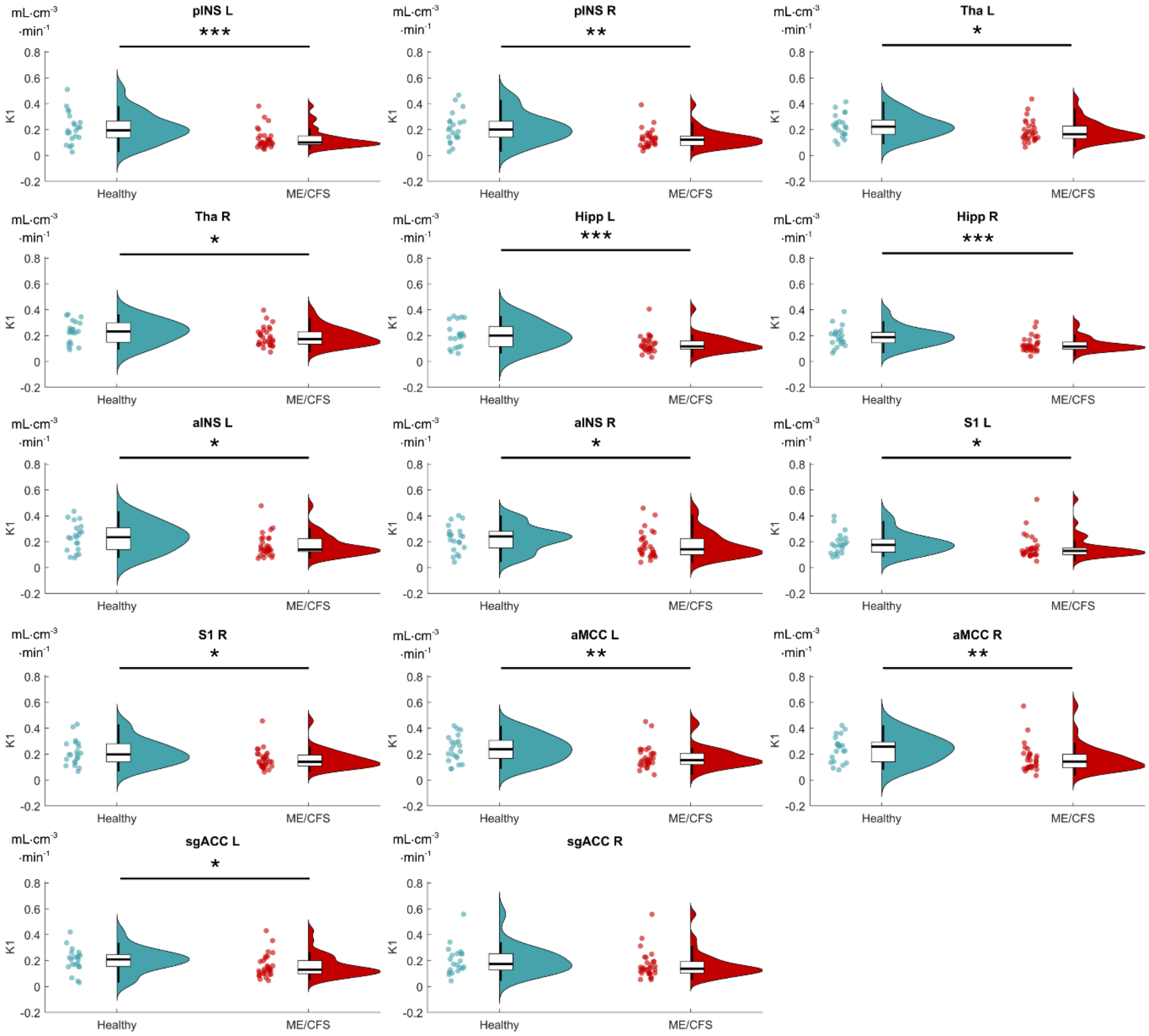


**Supplemental Figure 15. Raincloud plots of the case-control differences for $K_1$, the plasma-to-brain tracer influx parameter derived from kinetic modeling of $^{18}F$-DPA-714 translocator protein PET (TSPO PET) data in ME/CFS (n = 30) and healthy participants (n = 21).** Each graph shows untransformed observed data, whereas statistical significance was derived from transformed data. Transformations were applied to reduce the influence of statistical outliers. The boxplot whiskers extend to values within the Q1 - 1.5 x IQR and Q3 + 1.5 x IQR. The density plots extend to the minimum and maximum values. Statistical significance was evaluated with a one-way multivariate analysis of variance (MANOVA) and follow-up ANOVAs, adjusted for TSPO binding affinity and corrected for multiple comparisons with Storey’s positive FDR. The asterisk (*) indicates a significant group difference (*$q_{FDR} < 0.05$, **$q_{FDR} < 0.01$, ***$q_{FDR} < 0.001$). aINS = anterior insula, aMCC = anterior midcingulate cortex, Hipp = hippocampus, pINS = posterior insula, sgACC = subgenual anterior cingulate cortex, S1 = primary somatosensory cortex, Tha = thalamus, Healthy = healthy participants ME/CFS = Myalgic Encephalomyelitis/Chronic Fatigue Syndrome participants

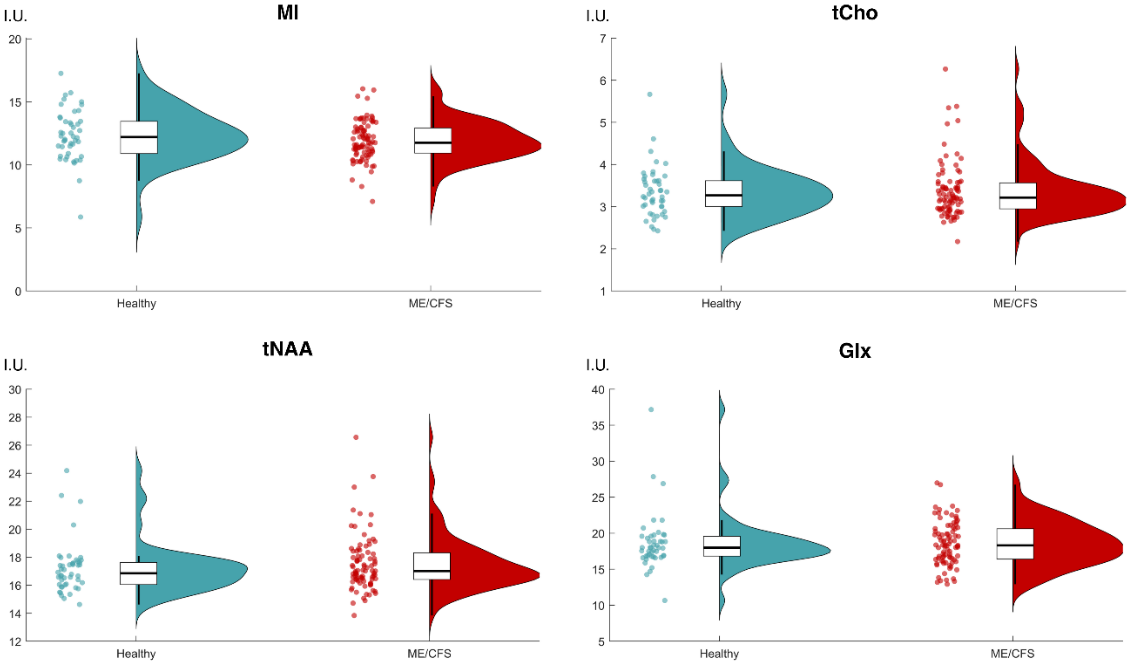


**Supplemental Figure 16. Raincloud plots of the case-control differences in magnetic resonance spectroscopy (MRS) analyses in ME/CFS (n = 87) and healthy participants (HP) (n = 46).** Each graph shows untransformed observed data, whereas statistical significance was derived from transformed data. Transformations were applied to reduce the influence of statistical outliers. Boxplot whiskers extend to values within the Q1 - 1.5 x IQR and Q3 + 1.5 x IQR. The density plots extend to the minimum and maximum values. Statistical significance for case-control differences was evaluated with ANOVAs, adjusted for scanner type and corrected for multiple comparisons with Storey’s positive FDR. MI = Myo-inositol:water, tCho = total choline:water, tNAA = total N-acetylaspartate:water, Glx = glutamate/glutamine:water, I.U. = institutional units, Healthy = healthy participants, ME/CFS = Myalgic Encephalomyelitis/Chronic Fatigue Syndrome

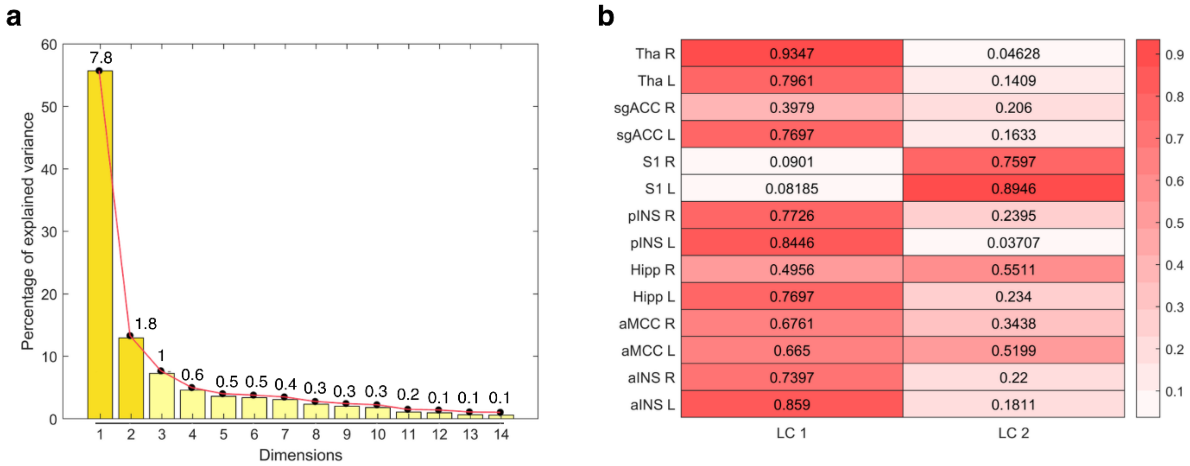


**Supplemental Figure 17. Exploratory factor analyses of total distribution volume ($V_T$; index of neuroinflammation).** **a.** Scree plot showing the eigenvalues and the proportion of variance explained by each latent construct (LC). **b.** Factor loadings of each region after varimax rotation.

### Supplemental Tables

**Supplemental Table 1. Regression analyses of total distribution volume ($V_T$) and $K_1$ outcomes on time since scan acquisition (in months), adjusted for translocator protein (TSPO) binding affinity.**

| Variables | Frequentist statistics (p statistics) | $\beta$ | $p_{unc}$ |
|---|---|---|---|
| $V_T$ ROI | | | |
| pINS L | $F(1,18) = 0.63$ | -0.16 | 0.44 |
| pINS R | $F(1,18) = 0.043$ | 0.039 | 0.84 |
| Tha L | $F(1,18) = 0.081$ | 0.052 | 0.78 |
| Tha R | $F(1,18) = 0.015$ | 0.024 | 0.9 |
| Hipp L | $F(1,18) = 0.0006$ | -0.005 | 0.98 |
| Hipp R | $F(1,18) = 0.33$ | 0.11 | 0.58 |
| aINS L | $F(1,18) = 0.034$ | 0.037 | 0.86 |
| aINS R | $F(1,18) = 0.14$ | 0.063 | 0.71 |
| S1 L | $F(1,18) = 0.64$ | 0.19 | 0.44 |
| S1 R | $F(1,18) = 0.17$ | -0.091 | 0.68 |
| aMCC L | $F(1,18) = 0.027$ | 0.035 | 0.87 |
| aMCC R | $F(1,18) = 0.54$ | 0.13 | 0.47 |
| sgACC L | $F(1,18) = 0.038$ | -0.043 | 0.85 |
| sgACC R | $F(1,18) = 1.25$ | -0.24 | 0.28 |
| $K_1$ ROI | | | |
| pINS L | $F(1,18) = 0.016$ | -0.027 | 0.9 |
| pINS R | $F(1,18) = 0.39$ | -0.13 | 0.54 |
| Tha L | $F(1,18) = 0.11$ | -0.071 | 0.75 |
| Tha R | $F(1,18) = 0.021$ | -0.029 | 0.89 |
| Hipp L | $F(1,18) = 0.37$ | -0.12 | 0.55 |
| Hipp R | $F(1,18) = 0.20$ | -0.10 | 0.66 |
| aINS L | $F(1,18) = 0.022$ | 0.033 | 0.88 |
| aINS R | $F(1,18) = 0.036$ | 0.042 | 0.85 |
| S1 L | $F(1,18) = 0.18$ | -0.087 | 0.67 |
| S1 R | $F(1,18) = 1.13$ | -0.22 | 0.3 |
| aMCC L | $F(1,18) = 0.17$ | 0.087 | 0.68 |
| aMCC R | $F(1,18) = 0.012$ | -0.023 | 0.91 |
| sgACC L | $F(1,18) = 0.21$ | 0.098 | 0.66 |
| sgACC R | $F(1,18) = 0.20$ | -0.10 | 0.66 |

aINS= anterior insula, aMCC= anterior midcingulate cortex, Hipp= hippocampus, pINS= posterior insula, sgACC= subgenual anterior cingulate cortex, S1= primary somatosensory cortex, Tha= thalamus

**Supplemental Table 2. Comparison of arterial input function measures between ME/CFS participants and healthy participants (including the historical HP).**

| Variables | Statistics | $p_{unc}$ | $q_{FDR}$ | Effect size ($\eta p^2$) | Bayesian statistics (Bayes factor 10) |
| --- | --- | --- | --- | --- | --- |
| Hill P1 | $F(1,47) = 0.38$ | 0.54 | 0.95 | 0.008 | 0.24 |
| Hill P2 | $F(1,47) = 0.08$ | 0.79 | 0.95 | 0.002 | 0.21 |
| Hill RMSE | $F(1,47) = 0.48$ | 0.49 | 0.95 | 0.010 | 0.31 |
| Hill $R^2$ | $F(1,47) = 0.02$ | 0.90 | 0.95 | 0.0004 | 0.26 |
| Parent fraction 50 | $F(1,47) = 0.48$ | 0.49 | 0.95 | 0.010 | 0.26 |
| Plasma peak | $F(1,46) = 0.00$ | 0.95 | 0.95 | 0.0001 | 0.24 |
| Plasma 50 min | $F(1,46) = 0.12$ | 0.73 | 0.95 | 0.003 | 0.29 |
| Plasma AUC 60 | $F(1,46) = 0.11$ | 0.74 | 0.95 | 0.002 | 0.27 |
| Blood peak | $F(1,46) = 0.28$ | 0.60 | 0.95 | 0.006 | 0.23 |
| Blood AUC 60 min | $F(1,46) = 0.01$ | 0.91 | 0.95 | 0.0003 | 0.22 |
| Blood 50 min | $F(1,46) = 0.01$ | 0.94 | 0.95 | 0.0001 | 0.25 |
| Plasma T peak | $\chi^2 = 1.79$ | 0.18 | 0.95 | $V = 0.19$ | |
| Blood T peak | $\chi^2 = 1.79$ | 0.18 | 0.95 | $V = 0.19$ | |

Data were unavailable for one participant (n = 50). For plasma peak, plasma 50 min, plasma AUC 60, blood peak, blood 50 min, blood AUC 60, and blood T_peak, data were additionally missing for one participant (n = 49). Twenty arterial blood samples were collected during the 60-min dynamic $^{18}F$-DPA-714 PET scan (injected activity 120-150 MBq). Radioactivity was measured in whole blood and plasma with a gamma counter cross-calibrated with the PET-MR scanner. Input curves were normalized to the injected dose and are expressed as percentage of the injected dose per mL (%ID/mL). Hill P1 and Hill P2 are the parameters of the Hill function fitted to the measured parent fraction, f(t) = 1/(1 + (P1/t)^P2): P1 is the time at which the parent fraction has decreased to 50% and P2 is the slope parameter. Hill RMSE and Hill $R^2$ are the root mean square error and the coefficient of determination of this fit. Parent fraction 50 is the fitted parent fraction at 50 min post-injection. Plasma peak and blood peak are the peak concentrations in plasma and whole blood (%ID/mL), and Plasma T peak and Blood T peak are the times after injection at which these peaks occurred (min). Plasma 50 min and Blood 50 min are the concentrations in plasma and whole blood at 50 min post-injection (%ID/mL). Plasma AUC 60 and Blood AUC 60 are the areas under the plasma and whole-blood curves from 0 to 60 min (%ID·min/mL). Group differences were evaluated with frequentist ANOVAs for all variables except plasma T peak and blood T peak, which were analyzed with ordinal logistic regressions. Bayesian analyses were performed with ANOVAs for all variables except plasma T peak and blood T peak. All analyses were adjusted for translocator protein (TSPO) binding affinity. Frequentist results were corrected for multiple comparisons using Storey's positive FDR. AUC = area under the curve

**Supplemental Table 3. Tissue fractions and quality indicators for the ME/CFS and healthy participants presenting the linewidth of water and creatine in full-width half maximum (FWHM) as a marker for spectral resolution and the extent of signal overlap, the signal to noise ratio (SNR) for creatine, and the tissue fractions of gray matter, white matter and cerebrospinal fluid in the pregenual anterior cingulate cortex (pACC) voxel.**

| MRS quality metric | ME/CFS participants | Healthy participants | $p_{unc}$ | $q_{FDR}$ |
| --- | --- | --- | --- | --- |
| Tissue fraction | | | | |
| Gray matter | 0.66 (0.10) | 0.70 (0.06) | 0.84 | 0.94 |
| White matter | 0.08 (0.03) | 0.08 (0.02) | 0.75 | 0.94 |
| Cerebrospinal fluid | 0.26 (0.10) | 0.22 (0.07) | 0.94 | 0.94 |
| Quality indicators | | | | |
| Water FWHM | 7.58 (1.59) | 6.94 (0.93) | 0.71 | 0.71 |
| Creatine FWHM | 7.96 (2.09) | 7.0 (1.39) | 0.12 | 0.12 |
| Creatine SNR | 48.52 (15.37) | 57.85 (11.85) | 0.051 | 0.10 |
| Scanner type (n (%)) | | | | |
| MR | 62 (71.3) | 43 (93.5) | | |
| PET/MR | 25 (28.7) | 3 (6.5) | | |

No significant differences were found between groups. Values represent untransformed means and SD. Statistical significance was evaluated with ANOVAs adjusted for scanner type and Storey's positive FDR correction. MRS= magnetic resonance spectroscopy

**Supplemental Table 4. Overview of the outcome variables, number of included participants per outcome variable, and the accompanying number of imputations.**

| **Outcome variable** | **Completed** | | **Of which imputed** | |
|---|---|---|---|---|
| | **ME/CFS participants** | **Healthy participants** | **ME/CFS participants** | **Healthy participants** |
| Participant characteristics | | | | |
| Age | 117 | 56 | 0 | 0 |
| BMI | 117 | 56 | 0 | 0 |
| Sex | 117 | 56 | 0 | 0 |
| Education degree | 117 | 56 | 0 | 0 |
| Alcohol units | 105 | 53 | 0 | 0 |
| Current smokers | 106 | 53 | 0 | 0 |
| Smoking present units | 106 | 52 | 0 | 0 |
| Smokers in the past | 106 | 53 | 0 | 0 |
| Smoking past duration | 106 | 53 | 0 | 0 |
| Smoking past units | 107 | 53 | 0 | 0 |
| Does physical activity | 109 | 55 | 0 | 0 |
| Self-reported physical activity (h/week) | 117 | 56 | 12 | 1 |
| Self-reported sitting down (h/week) | 104 | 54 | 0 | 0 |
| Self-reported lying down (h/week) | 116 | 55 | 0 | 0 |
| Working status | 109 | 55 | 0 | 0 |
| Economic status | 109 | 55 | 0 | 0 |
| TSPO polymorphism (only for PET subgroup) | 30 | 21 | 0 | 0 |
| MINI-S | 115 | 55 | 0 | 0 |
| GAD-7 | 117 | 56 | 3 | 0 |
| PHQ-9 | 117 | 56 | 3 | 0 |
| PHQ-15 | 117 | 56 | 3 | 0 |
| CTQ | 117 | 56 | 2 | 1 |
| PANAS | 117 | 56 | 4 | 0 |
| TEC | 117 | 56 | 5 | 0 |
| CIS-20 | 117 | 56 | 4 | 0 |
| FMPS | 117 | 56 | 4 | 0 |

| **Outcome variable** | **Completed** | | **Of which imputed** | |
| --- | --- | --- | --- | --- |
| | **ME/CFS participants** | **Healthy participants** | **ME/CFS participants** | **Healthy participants** |
| Participant characteristics | | | | |
| ISAQ | 117 | 56 | 4 | 0 |
| SF-36 | 117 | 56 | 19 | 3 |
| NCPQ | 117 | 56 | 6 | 0 |
| Medication | 117 | 56 | 0 | 0 |
| 1994 CDC diagnosis CFS | 117 | 55 | 0 | 0 |
| 2015 IOM diagnosis | 107 | 55 | 0 | 0 |
| Rome IV diagnosis IBS | 110 | 53 | 0 | 0 |
| 2010 ACR diagnosis Fibromyalgia | 107 | 53 | 0 | 0 |
| ME/CFS cases in family | 107 | 53 | 0 | 0 |
| CFS start symptoms (#months ago) | 105 | 0 | 0 | 0 |
| CFS start fatigue (#months ago) | 106 | 0 | 0 | 0 |
| PEM frequency and intensity | 107 | 0 | 0 | 0 |
| CFS symptom initiation | 107 | 0 | 0 | 0 |
| Has had a treatment to manage CFS in the past | 107 | 0 | 0 | 0 |
| Treatment type | 107 | 0 | 0 | 0 |
| COVID past | 107 | 52 | 0 | 0 |
| Number of COVID infections | 106 | 47 | 0 | 0 |
| Vaccination number | 107 | 52 | 0 | 0 |
| Symptoms related to COVID | 83 | 37 | 0 | 0 |
| COVID severity of first infection | 83 | 37 | 0 | 0 |
| T1 | | | | |
| hsCRP T1 | 117 | 56 | 9 | 3 |
| TNF-α T1 | 117 | 56 | 7 | 3 |
| IL-6 T1 | 117 | 56 | 7 | 3 |
| IL-8 T1 | 117 | 56 | 7 | 3 |
| IL-10 T1 | 117 | 56 | 7 | 3 |
| IFN-γ T1 | 117 | 56 | 7 | 3 |

| **Outcome variable** | **Completed** | | **Of which imputed** | |
| --- | --- | --- | --- | --- |
| | **ME/CFS participants** | **Healthy participants** | **ME/CFS participants** | **Healthy participants** |
| Participant characteristics | | | | |
| TGF-β1 T1 | 117 | 56 | 7 | 3 |
| ESM | | | | |
| Cognitive fatigue day 1 | 110 | 55 | 0 | 0 |
| Cognitive fatigue day 2 | 111 | 55 | 0 | 0 |
| Cognitive fatigue day 3 | 111 | 55 | 0 | 0 |
| Cognitive fatigue day 4 | 109 | 55 | 0 | 0 |
| Cognitive fatigue day 5 | 110 | 55 | 0 | 0 |
| Cognitive fatigue day 6 | 110 | 55 | 0 | 0 |
| Cognitive fatigue day 7 | 109 | 55 | 0 | 0 |
| Physical fatigue day 1 | 110 | 55 | 0 | 0 |
| Physical fatigue day 2 | 111 | 55 | 0 | 0 |
| Physical fatigue day 3 | 111 | 55 | 0 | 0 |
| Physical fatigue day 4 | 109 | 55 | 0 | 0 |
| Physical fatigue day 5 | 110 | 55 | 0 | 0 |
| Physical fatigue day 6 | 110 | 55 | 0 | 0 |
| Physical fatigue day 7 | 109 | 55 | 0 | 0 |
| Stress day 1 | 110 | 55 | 0 | 0 |
| Stress day 2 | 111 | 55 | 0 | 0 |
| Stress day 3 | 111 | 55 | 0 | 0 |
| Stress day 4 | 109 | 55 | 0 | 0 |
| Stress day 5 | 110 | 55 | 0 | 0 |
| Stress day 6 | 110 | 55 | 0 | 0 |
| Stress day 7 | 109 | 55 | 0 | 0 |
| T2 | | | | |
| fMRI during MIST | 77 | 57 (of which 9 recruited in a parallel study) | 0 | 0 |
| TSPO PET | 30 | 21 (of which 19 historical) | 0 | 0 |

| **Outcome variable** | **Completed** | | **Of which imputed** | |
| --- | --- | --- | --- | --- |
| | **ME/CFS participants** | **Healthy participants** | **ME/CFS participants** | **Healthy participants** |
| Participant characteristics | | | | |
| fMRI resting state | 68 | 56 (of which 9 recruited in a parallel study) | 0 | 0 |
| MRS | 87 | 46 | 0 | 0 |
| MIST negative affect rating 0 | 72 | 56 (of which 9 recruited in a parallel study) | 1 | 0 |
| MIST negative affect rating 1 | 72 | 56 (of which 9 recruited in a parallel study) | 0 | 0 |
| MIST negative affect rating 2 | 72 | 56 (of which 9 recruited in a parallel study) | 0 | 0 |
| MIST negative affect rating 3 | 72 | 56 (of which 9 recruited in a parallel study) | 0 | 0 |
| MIST negative affect rating 4 | 72 | 56 (of which 9 recruited in a parallel study) | 4 | 1 |
| hsCRP T2 | 106 | 51 | 12 | 13 |
| TNF-α T2 | 106 | 51 | 12 | 5 |
| IL-6 T2 | 106 | 51 | 12 | 5 |
| IL-8 T2 | 106 | 51 | 12 | 5 |
| IL-10 T2 | 106 | 51 | 12 | 5 |
| IFN-γ T2 | 106 | 51 | 12 | 5 |
| TGF-β1 T2 | 106 | 51 | 12 | 5 |
| T3 | | | | |
| Cortisol sample 0 | 111 | 55 | 0 | 0 |
| Cortisol sample 1 | 111 | 55 | 0 | 1 |
| Cortisol sample 2 | 111 | 55 | 0 | 0 |
| Cortisol sample 3 | 111 | 55 | 0 | 0 |
| Cortisol sample 4 | 111 | 55 | 0 | 1 |
| Cortisol sample 5 | 111 | 55 | 1 | 0 |
| Cortisol sample 6 | 111 | 55 | 0 | 0 |
| Cortisol sample 7 | 111 | 55 | 0 | 1 |
| VAS during MAST | 111 | 55 | 0 | 0 |

| **Outcome variable** | **Completed** | | **Of which imputed** | |
| --- | --- | --- | --- | --- |
| | **ME/CFS participants** | **Healthy participants** | **ME/CFS participants** | **Healthy participants** |
| Participant characteristics | | | | |
| PASAT FES 0 | 110 | 53 | 0 | 0 |
| PASAT FES 1 | 110 | 53 | 1 | 1 |
| PASAT FES 2 | 110 | 53 | 0 | 0 |
| PASAT FES 3 | 110 | 53 | 0 | 0 |
| PASAT FES 4 | 110 | 53 | 0 | 0 |
| PASAT FES 5 | 110 | 53 | 5 | 0 |
| PASAT FES 6 | 110 | 53 | 8 | 4 |
| PASAT FES 7 | 110 | 53 | 8 | 3 |
| Cycle FES 0 | 110 | 54 | 0 | 0 |
| Cycle FES 1 | 110 | 54 | 3 | 1 |
| Cycle FES 2 | 110 | 54 | 0 | 0 |
| Cycle FES 3 | 110 | 54 | 7 | 4 |
| Cycle FES 4 | 110 | 54 | 12 | 4 |
| Cycle FES 5 | 110 | 54 | 7 | 6 |
| hsCRP T3 | 111 | 54 | 9 | 0 |
| TNF-α T3 | 111 | 54 | 4 | 0 |
| IL-6 T3 | 111 | 54 | 5 | 0 |
| IL-8 T3 | 111 | 54 | 4 | 0 |
| IL-10 T3 | 111 | 54 | 4 | 0 |
| IFN-γ T3 | 111 | 54 | 4 | 0 |
| TGF-β1 T3 | 111 | 54 | 4 | 0 |
| HR/RMSSD baseline | 111 | 56 | 6 | 2 |
| HR/RMSSD PASAT block 1 | 110 | 53 | 6 | 3 |
| HR/RMSSD PASAT block 2 | 110 | 53 | 7 | 2 |
| HR/RMSSD PASAT block 3 | 110 | 53 | 8 | 4 |
| Antibody-synthesizing lymphocytes (number) | 111 | 55 | 12 | 0 |
| Reactive lymphocytes (number) | 111 | 55 | 12 | 0 |
| Basophiles (number/L) | 111 | 55 | 11 | 0 |

| **Outcome variable** | **Completed** | | **Of which imputed** | |
| --- | --- | --- | --- | --- |
| | **ME/CFS participants** | **Healthy participants** | **ME/CFS participants** | **Healthy participants** |
| Participant characteristics | | | | |
| Eosinophils (number/L) | 111 | 55 | 11 | 0 |
| Lymphocytes (number/L) | 111 | 55 | 11 | 0 |
| Monocytes (number/L) | 111 | 55 | 11 | 0 |
| Neutrophils (number/L) | 111 | 55 | 11 | 0 |
| Neutrophil/lymphocyt ratio (number/L) | 111 | 55 | 11 | 0 |
| Immature granulocytes (number) | 111 | 55 | 11 | 0 |
| Albumin (g/L) | 111 | 55 | 9 | 2 |
| Erythrocyte sedimentation rate (mm/h) | 111 | 55 | 11 | 3 |
| Creatine kinase (U/L) | 111 | 55 | 9 | 2 |
| Alpha 1-globulin (g/L) | 111 | 55 | 21 | 4 |
| Alpha 2-globulin (g/L) | 111 | 55 | 20 | 4 |
| Beta-globulin (g/L) | 111 | 55 | 20 | 4 |
| Gamma-globulin (g/L) | 111 | 55 | 20 | 4 |
| Ferritin (µg/L) | 111 | 55 | 9 | 2 |
| HDL-Cholesterol (mg/dL) | 111 | 55 | 9 | 2 |
| Hemoglobin (g/dL) | 111 | 55 | 8 | 3 |
| LDL-Cholesterol (mg/dL) | 111 | 55 | 9 | 2 |
| Neutrophil Granularity Intensity (SI) | 111 | 55 | 11 | 3 |
| Neutrophil-Reactive Index (FI) | 111 | 55 | 11 | 3 |
| Non-HDL-Cholesterol (mg/dL) | 111 | 55 | 19 | 4 |
| Plateletcrit (%) | 111 | 55 | 9 | 3 |
| Plateletcrit/lymphocyt ratio (%) | 111 | 55 | 13 | 3 |
| Triglycerides (mg/dL) | 111 | 55 | 9 | 2 |
| Urea (mg/dL) | 111 | 55 | 9 | 2 |
| Vitamin B12 (ng/L) | 111 | 55 | 13 | 3 |
| White blood cell count (number/L) | 111 | 55 | 9 | 3 |
| Hematocrit | 111 | 55 | 8 | 1 |
| Bloodglucose (mg/dl) | 111 | 55 | 31 | 9 |

Imputations for the physical activity levels, symptom and health questionnaires, the Montreal Imaging Stress Task (MIST) negative affect scores, and the cycle physical fatigue ratings were performed for missing data caused by human error. Imputations for the Paced Auditory Serial Addition Test (PASAT) cognitive fatigue scores, the electrocardiogram (ECG) results and the cortisol data were implemented for missing data resulting from technical issues during data collection or sample processing. Imputations for the blood sample data (inflammatory markers, and general health markers) were performed for missing data attributable to difficulties during blood collection. No imputations were performed for other data.

ACR=American College of Rheumatology, CDC=Centers for Disease Control and Prevention, CIS-20=Checklist Individual Strength-20, CTQ=Childhood Trauma Questionnaire, FES=Fatigue and Energy Scale, FMPS=Frost Multidimensional Perfectionism Scale, fMRI=functional magnetic resonance imaging, GAD-7=Generalized Anxiety Disorder-7, HR=heart rate, IBS=Irritable Bowel Syndrome, IOM= Institute of Medicine, ISAQ= Interoceptive Sensitivity and Attention Questionnaire, MAST=Maastricht Acute Stress Test, ME/CFS = myalgic encephalomyelitis/chronic fatigue syndrome, MINI-S=Mini International Neuropsychiatric Interview Simplified, MRS=Magnetic Resonance Spectroscopy, NCP-Q= Need for Controllability and Predictability questionnaire, PANAS= Positive and Negative Affect Schedule, PET=Positron Emission Tomography, PHQ-9= Patient Health Questionnaire-9, PHQ-15=Patient Health Questionnaire-15, RMSSD=root mean square of successive differences, SF-36=36-Item Short Form Health Survey, TEC=Traumatic Experience Checklist, VAS=Visual Analog Scale

**Supplemental Table 5. Overview of the post hoc differentiation between primary (hypothesis-driven group comparisons of the main variables of each domain) and secondary analyses (descriptive or data-driven analyses), the applied correction per analysis, and the mapping to as well as the deviations from the corresponding element of the published protocol paper (Dooms et al. (23)).**

| | Analysis | Primary / Secondary analyses | Multiple testing correction (Storey positive FDR, Benjamini-Hochberg FDR, FWE) | Analysis to published protocol paper mapping | Deviation from the protocol paper? | Explanation on the deviation from the protocol paper |
|---|---|---|---|---|---|---|
| 1 | Demographic characteristics: Descriptive group differences | Secondary | No correction | 2.5.2 Participant characterization: 2.5.2.1 TSPO binding affinity, 2.5.2.4 Demographics | No | Variables and aim specified in the protocol paper. Statistical test not specified |
| 2 | Medication use: Descriptive group differences | Secondary | No correction | 2.5.2 Participant characterization: 2.5.2.4 Demographics | No | Variables and aim specified in the protocol paper. Statistical test not specified |
| 3 | MINI-S results: Descriptive group differences | Secondary | No correction | 2.5.2 Participant characterization: 2.5.2.2 Psychiatric comorbidity | No | Variables and aim specified in the protocol paper. Statistical test not specified |
| 4 | Symptom and health questionnaires: Descriptive group differences | Secondary | No correction | 2.5.2 Participant characterization: 2.5.2.3 Self-report questionnaires | No | Variables and aim specified in the protocol paper. Statistical test not specified |
| 5 | Laboratory-based cognitive and physical fatigue: Marginal linear mixed model analyses and planned contrasts | Primary | No correction on model effects, Storey positive FDR on planned contrasts | 2.7.1.1 SRS, SCFAs, fatigue/fatigability, immune markers | No | |
| 6 | Ambulatory cognitive and physical fatigue: Marginal linear mixed model analyses | Primary | No correction on model effects | 2.7.1.1 SRS, SCFAs, fatigue/fatigability, immune markers | No | |
| 7 | Systemic cytokines T1: MANOVA and follow-up ANOVAs | Primary | Storey positive FDR on follow-up ANOVAs | 2.7.1.1 SRS, SCFAs, fatigue/fatigability, immune markers | No | |
| 8 | Systemic cytokines T2: MANOVA and follow-up ANOVAs | Primary | Storey positive FDR on follow-up ANOVAs | 2.7.1.1 SRS, SCFAs, fatigue/fatigability, immune markers | No | |
| 9 | Systemic cytokines T3: MANOVA and follow-up ANOVAs | Primary | Storey positive FDR on follow-up ANOVAs | 2.7.1.1 SRS, SCFAs, fatigue/fatigability, immune markers | No | |
| 10 | Systemic general health measures: MANOVA and follow-up ANOVAs | Secondary | Storey positive FDR on follow-up ANOVAs | 2.7.1.1 SRS, SCFAs, fatigue/fatigability, immune markers | No | |

| | **Analysis** | **Primary / Secondary analyses** | **Multiple testing correction (Storey positive FDR, Benjamini-Hochberg FDR, FWE)** | **Analysis to published protocol paper mapping** | **Deviation from the protocol paper?** | **Explanation on the deviation from the protocol paper** |
|---|---|---|---|---|---|---|
| 11 | Self-reported stress MAST: Marginal linear mixed model analyses | Primary | No correction on model effects | 2.7.1.1 SRS, SCFAs, fatigue/fatigability, immune markers | No | |
| 12 | Self-reported pain MAST: Marginal linear mixed model analyses and planned contrasts | Secondary | No correction on model effects, Storey positive FDR on planned contrasts | 2.7.1.1 SRS, SCFAs, fatigue/fatigability, immune markers | No | |
| 13 | Self-reported discomfort MAST: Marginal linear mixed model analyses and planned contrasts | Secondary | No correction on model effects, Storey positive FDR on planned contrasts | 2.7.1.1 SRS, SCFAs, fatigue/fatigability, immune markers | No | |
| 14 | Salivary cortisol responses MAST: Marginal linear mixed model analyses | Primary | No correction on model effects | 2.7.1.1 SRS, SCFAs, fatigue/fatigability, immune markers | No | |
| 15 | Self-reported ambulatory stress findings: Marginal linear mixed model analyses | Primary | No correction on model effects | 2.7.1.1 SRS, SCFAs, fatigue/fatigability, immune markers | No | |
| 16 | Unstimulated HR and RMSSD: ANOVA | Primary | Storey positive FDR | 2.7.1.1 SRS, SCFAs, fatigue/fatigability, immune markers | No | |
| 17 | HR and RMSSD during PASAT: Marginal linear mixed model analyses | Primary | No correction on model effects | 2.7.1.1 SRS, SCFAs, fatigue/fatigability, immune markers | No | |
| 18 | Task-based fMRI MIST NA: Marginal linear mixed model analyses | Primary | No correction on model effects | 2.7.1.1 SRS, SCFAs, fatigue/fatigability, immune markers | No | |
| 19 | Task-based fMRI MIST: Whole-brain voxel-wise GLM analysis | Primary | Storey positive FDR | 2.7.1.3 Brain task-based fMRI | No | |
| 20 | Task-based fMRI MIST: ROI-based MANOVA and separate ANOVAs | Primary | Storey positive FDR on follow-up ANOVAs | 2.7.1.3 Brain task-based fMRI | No | |
| 21 | Task-based fMRI MIST: Whole-brain MVPA | Secondary | No correction | 2.7.1.3 Brain task-based fMRI | No | |

| | **Analysis** | **Primary / Secondary analyses** | **Multiple testing correction (Storey positive FDR, Benjamini-Hochberg FDR, FWE)** | **Analysis to published protocol paper mapping** | **Deviation from the protocol paper?** | **Explanation on the deviation from the protocol paper** |
|---|---|---|---|---|---|---|
| 22 | Task-based fMRI MIST: Whole-brain multivariate mediation analysis (principal directions of mediation) | Secondary | Storey positive FDR | 2.7.1.3 Brain task-based fMRI | No | |
| 23 | Resting-state fMRI: ROI-to-ROI connectivity analyses | Primary | Benjamini-Hochberg FDR | 2.7.1.4 Brain resting-state fMRI | Yes | Results thresholded using a combination of uncorrected $p < 0.01$ at connection-level threshold and Benjamini-Hochberg FDR correction ($pFDR < 0.05$) at ROI-level (ROI mass/intensity) (current paper) instead of using a combination of uncorrected $p < 0.01$ at connection-level threshold and familywise error corrected ($pFWE < 0.05$) at ROI-level (ROI mass/intensity) (protocol paper) |
| 24 | Resting-state fMRI: Graph theoretical analysis: repeated-measures MANOVAs | Secondary | Storey positive FDR | 2.7.1.4 Brain resting-state fMRI | No | |
| 25 | Resting-state fMRI: Graph theoretical analysis: PLS-DA not performed | - | - | 2.7.1.4 Brain resting-state fMRI | Yes | PLS-DA was not performed, as the repeated-measures MANOVAs showed no significant group differences in the graph measures |
| 26 | Resting-state fMRI: fc-MVPA and post hoc seed-to-voxel analyses | Primary | FWE correction | 2.7.1.4 Brain resting-state fMRI | No | |
| 27 | 18F-DPA-714 PET $V_T$ outcomes: MANOVA and follow-up ANOVAs | Primary | Storey positive FDR on follow-up ANOVAs | 2.7.1.5 Brain PET | No | |
| 28 | 18F-DPA-714 PET $V_T$ outcomes: Bayesian analyses ($BF_{10}$) | Secondary | No correction | - | Yes | Analysis not reported in the protocol paper |

| | **Analysis** | **Primary / Secondary analyses** | **Multiple testing correction (Storey positive FDR, Benjamini-Hochberg FDR, FWE)** | **Analysis to published protocol paper mapping** | **Deviation from the protocol paper?** | **Explanation on the deviation from the protocol paper** |
|---|---|---|---|---|---|---|
| 29 | 18F-DPA-714 PET $V_T$ outcomes: PLS-DA | Secondary | No correction | 2.7.1.5 Brain PET | Yes | Adjustment for TSPO binding affinity by residualizing within training folds (current paper) instead of computed on the full sample (protocol paper) |
| 30 | 18F-DPA-714 PET $K_1$ outcomes: MANOVA and follow-up ANOVAs | Primary | Storey positive FDR on follow-up ANOVAs | 2.7.1.5 Brain PET | No | |
| 31 | 18F-DPA-714 PET $K_1$ outcomes: Bayesian analyses ($BF_{10}$) | Secondary | No correction | - | Yes | Analysis not reported in the protocol paper |
| 32 | 18F-DPA-714 PET $K_1$ outcomes: PLS-DA | Secondary | No correction | 2.7.1.5 Brain PET | Yes | Adjustment for TSPO binding affinity by residualizing within training folds (current paper) instead of computed on the full sample (protocol paper) |
| 33 | MRS tCho and MI concentrations: ANOVAs | Primary | Storey positive FDR | 2.7.1.6 Brain MRS | Yes | Separate ANOVAs (current paper) instead of MANOVA (protocol paper) |
| 34 | MRS tCho and MI concentrations: Bayesian analyses ($BF_{10}$) | Secondary | No correction | - | Yes | Analysis not reported in the protocol paper |
| 35 | MRS tNAA and Glx concentrations: ANOVAs | Secondary | Storey positive FDR | 2.7.1.6 Brain MRS | Yes | Separate ANOVAs (current paper) instead of MANOVA (protocol paper) |
| 36 | Peripheral inflammatory markers - neuroinflammation coupling: Exploratory factor analysis and linear regressions | Secondary | No correction | 2.7.2 Objective 2: Test the interactions between the neuropsychophysiological mechanisms in ME/CFS | Yes | Exploratory factor analysis and linear regression models (current paper) instead of structural equation modeling (SEM) (protocol paper) |
| 37 | IOM vs non-IOM sensitivity analyses: frequentist and Bayesian statistical analyses | Secondary | Frequentist analyses: same corrections as for ME/CFS vs. healthy participants analyses, Bayesian analyses: no correction | - | Yes | Analyses not reported in the protocol paper |

FWE = family-wise error rate, (M)ANOVA = (multivariate) analysis of variance, PLS-DA = partial least squares-discriminant analysis, MAST = Maastricht Acute Stress Test, HR = heart rate, RMSSD = root mean squares of successive RR interval differences, fMRI = functional magnetic resonance imaging, MIST = Montreal Imaging Stress Task, NA = negative affect, TFCE = threshold-free cluster enhancement, ROI = region of interest, GLM = general linear model, MVPA = multi-voxel pattern analysis, fc-MVPA = functional connectivity multivariate pattern analysis, PET = positron emission tomography, $V_T$ = total distribution volume, $BF_{10}$ = Bayes factor 10, MI = myo-inositol, tCho = total choline, Glx = glutamate/glutamine, tNAA = total N-acetylaspartate, IOM = Institute of Medicine, PASAT = Paced Auditory Serial Addition Test

**Supplemental Table 6. Comparisons of the demographic distributions between ME/CFS participants and healthy participants.**

| Participant characteristics | ME/CFS participants | Healthy participants | Statistics | p | Effect size |
|---|---|---|---|---|---|
| TSPO polymorphism (only for PET subgroup) (n (%)) | | | $\chi^2 = 0.95$ | 0.33 | $\Phi = 0.14$ |
| High affinity binder | 17 (56.67) | 9 (42.86) | | | |
| Medium affinity binder | 13 (43.33) | 12 (57.14) | | | |
| Economic status (n (%)) | | | $\chi^2 = 29.61$ | **< 0.0001** | $V = 0.43$ |
| No economic problems | 28 (25.69) | 37 (67.27) | | | |
| No economic problems but needs to monitor expenses | 52 (47.71) | 15 (27.27) | | | |
| Has some trouble making ends meet every month | 24 (22.02) | 2 (3.64) | | | |
| Has severe problems making ends meet every month | 5 (4.59) | 1 (1.82) | | | |
| Alcohol units/week (SD) | 1.6 (3.01) | 3.47 (4.53) | $F(1,156) = 12.89$ | **0.0004** | $\eta p^2 = 0.076$ |
| Smoking present units/week (SD) | 0.35 (1.05) | 0.34 (1.11) | $F(1,156) = 0.01$ | 0.90 | $\eta p^2 = 0.0001$ |
| Smokers in the past (n(%)) | 33 (31.13) | 17 (32.08) | $\chi^2 = 0.015$ | 0.90 | $\Phi = 0.031$ |
| Smoking past duration (years (SD)) | 5.07 (9.68) | 4.42 (7.17) | $F(1,157) = 0$ | 0.97 | $\eta p^2 = 0$ |
| Smoking past units/week (SD) | 1.05 (1.91) | 0.95 (1.80) | $F(1,158) = 0.07$ | 0.80 | $\eta p^2 = 0.0004$ |
| SARS-CoV-2 vaccination number (SD) | 3.07 (1.29) | 3.25 (1.24) | $Z = 0.79$ | 0.43 | $r = 0.06$ |
| Has had COVID-19 in the past (n(%)) | 83 (77.57) | 38 (73.08) | $\chi^2 = 0.38$ | 0.54 | $\Phi = 0.049$ |
| Number of SARS-CoV-2 infections (SD) | 1.21 (0.98) | 1 (0.83) | $Z = -1.07$ | 0.28 | $r = 0.09$ |
| **COVID follow-up (% of subjects who have had COVID)** | | | | | |
| Self-reported symptoms related to COVID-19 (n(%)) | | | $\chi^2 = 11.78$ | **0.003** | $V = 0.31$ |
| Did never have symptoms related to COVID | 3 (3.61) | 4 (10.53) | | | |
| Feels completely recovered from COVID | 60 (72.29) | 32 (84.21) | | | |
| Does still have symptoms related to COVID | 20 (24.10) | 1 (2.63) | | | |
| Self-reported COVID-19 severity of first infection (n(%)) | | | $\chi^2 = 9.83$ | **0.02** | $V = 0.29$ |

| **Participant characteristics** | **ME/CFS participants** | **Healthy participants** | **Statistics** | **p** | **Effect size** |
| --- | --- | --- | --- | --- | --- |
| Mild illness: infection of the upper respiratory tract, mild fever, cough, sore throat, nasal congestion, malaise (feeling of discomfort, fatigue or illness), headache, myalgia, reduced sense of smell | 45 (54.22) | 30 (78.95) | | | |
| Moderate illness: respiratory tract symptoms like cough and shortness of breath but no signs of severe pneumonia | 34 (40.96) | 7 (18.42) | | | |
| Severe illness: severe shortness of breath, fast breathing (more than 30 breaths per minute), hypoxia ($SpO2 < 90\%$ indoor air) | 3 (3.62) | 0(0) | | | |
| Critical illness: Acute Respiratory Distress Syndrome or sepsis | 1 (1.21) | 0(0) | | | |

Values represent means and SD or participant numbers and percentages (n(%)). Values represent untransformed means and SD. Group differences for categorical data were explored with Pearson $Chi^2$ or Fisher's exact test (in case of small frequencies). The continuous data were analyzed with ANOVA. The number of SARS-CoV-2 infections and COVID-19 vaccinations were analyzed with the Wilcoxon Rank Sum test.

**Supplemental Table 7. Medication use in the ME/CFS and healthy participants.**

| **Medication** | | **ME/CFS participants** | **Healthy participants** |
|---|---|---|---|
| **Nervous system** | | | |
| Antidepressants | | | |
| Selective antidepressants | | | |
| | Serotonin Reuptake Inhibitor (SSRI) | 26 (22.22) | 0 (0) |
| | Noradrenalin Reuptake Inhibitor | 0 (0) | 0 (0) |
| Non-selective antidepressants | | | |
| | Tricyclic Antidepressants (TCA) | 0 (0) | 0 (0) |
| | Noradrenaline- and Dopamine Reuptake Inhibitor | 7 (5.98) | 0 (0) |
| | Serotonin-Noradrenalin Reuptake Inhibitor | 13 (11.11) | 0 (0) |
| Monoamine oxidase (MAO) Inhibitor | | 0 (0) | 0 (0) |
| Antidepressants influencing neuroreceptors directly (e.g. Trazodon) | | 10 (8.55) | 0 (0) |
| Antipsychotics | | | |
| Atypical Antipsychotics | | 5 (4.27) | 0 (0) |
| Benzamides | | 3 (2.56) | 0 (0) |
| Hypnotics, sedatives and anxiolytics | | | |
| Melatonin | | 5 (4.27) | 0 (0) |
| Benzodiazepines | | 7 (5.98) | 0 (0) |
| Drugs related to Benzodiazepines | | 6 (5.13) | 0 (0) |
| Drugs for opioid dependency | | 1 (0.85) | 0(0) |
| Anti-epileptics | | | |
| With broad spectrum | | | |
| | Valproate | 1 (0.85) | 0 (0) |
| With narrow spectrum | | | |
| | Pregabalin | 2 (1.71) | 0 (0) |
| | Gabapentin | 2 (1.71) | 0 (0) |
| Anti-migraine drugs | | | |
| Acute migraine | Triptans | 4 (3.42) | 0 (0) |

| **Medication** | | **ME/CFS participants** | **Healthy participants** |
| --- | --- | --- | --- |
| **Nervous system** | | | |
| Antidepressants | | | |
| Prophylactic drugs | | 2 (1.71) | 0 (0) |
| Anti-Parkinson | | | |
| Levodopa + dopamine decarboxylase inhibitors | | 1 (0.85) | 0 (0) |
| Dopamine agonists | | 1 (0.85) | 0 (0) |
| Drugs for ADHD | | 2 (1.71) | 0 (0) |
| Muscle relaxant | | 1 (0.85) | 0 (0) |
| **Analgesics-Antipyretics** | | | |
| Non-opioid analgesics | | | |
| Paracetamol | | 22 (18.80) | 5 (8.93) |
| Combination drugs | | 5 (4.27) | 0 (0) |
| Opioids | | | |
| Single drugs | | 7 (5.98) | 0 (0) |
| Combination drugs | Opioids/Analgesics | 4 (3.42) | 0 (0) |
| Non-Steroidal Anti-Inflammatory Drugs | | 20 (17.09) | 1 (1.79) |
| **Ear, nose, throat** | | | |
| Rhinitis and Sinusitis | | | |
| Oral vasoconstrictor + H1-antihistaminicum | | 2 (1.71) | 0 (0) |
| Oral vasoconstrictor + Analgesics | | 1 (0.85) | 0 (0) |
| Nasal vasoconstrictors | | 1 (0.85) | 0 (0) |
| Nasal combination drugs | | 3 (2.56) | 0 (0) |
| Nasal drugs for allergic rhinitis: corticosteroids | | 5 (4.27) | 2 (3.57) |
| Oropharyngeal conditions | | | |
| Lozenges | | 1 (0.85) | 1 (1.79) |
| Sprays | | 1 (0.85) | 0 (0) |
| Ménière's disease | | 1 (0.85) | 0 (0) |

| **Medication** | | **ME/CFS participants** | **Healthy participants** |
| --- | --- | --- | --- |
| **Nervous system** | | | |
| Antidepressants | | | |
| **Respiratory system** | | | |
| Mucolytics | | 1 (0.85) | 0 (0) |
| Antitussives | | 4 (3.42) | 1 (1.79) |
| Asthma and COPD | | | |
| Beta2-Mimetics | | 2 (1.71) | 0 (0) |
| Inhalation Corticosteroids | | 1 (0.85) | 0 (0) |
| Beta 2-Mimetics+Anticholinergics | | 1 (0.85) | 0 (0) |
| Beta 2-Mimetics+Inhalation Corticosteroids | | 6 (5.13) | 0 (0) |
| **Gastrointestinal system** | | | |
| Stomach and duodenum pathologies | | | |
| Proton pump inhibitors (PPIs) | | 22 (18.80) | 1 (1.79) |
| Antacids | | 2 (1.71) | 0 (0) |
| Gastro-intestinal spasmolytics | | 6 (5.13) | 0 (0) |
| Antidiarrheal drugs | | | |
| Transinhibitors | | 1 (0.85) | 0 (0) |
| Probiotics and Postbiotics | | 1 (0.85) | 1 (1.79) |
| Osmotic Laxatives | | 1 (0.85) | 0 (0) |
| Antiemetics | Gastro-prokinetics | 1 (0.85) | 0 (0) |
| **Cardiovascular system** | | | |
| Hypertension | Combination drugs | 2 (1.71) | 0 (0) |
| Lipid lowering drugs | | | |
| Combination drugs | | 1 (0.85) | 0 (0) |
| Statins | | 5 (4.27) | 1 (1.79) |
| Omega 3 Fatty Acids | | 2 (1.71) | 0 (0) |
| Calcium antagonists | Verapamil | 1 (0.85) | 0 (0) |

| **Medication** | | **ME/CFS participants** | **Healthy participants** |
|---|---|---|---|
| **Nervous system** | | | |
| Antidepressants | | | |
| Beta-blockers | | 1 (0.85) | 0 (0) |
| Antiarrhythmic for supraventricular and ventricular arrhythmia | | 1 (0.85) | 0 (0) |
| Angiotensin-converting enzyme (ACE) inhibitors | | 2 (1.71) | 0 (0) |
| **Blood and coagulation** | | | |
| Antithrombotics | | | |
| Antiaggregants | | 2 (1.71) | 0 (0) |
| Oral Anticoagulants | | 1 (0.85) | 0 (0) |
| **Minerals and vitamins** | | | |
| Vitamins | | | |
| Calcium and Vitamin D | | 1 (0.85) | 0 (0) |
| Vitamin D and derivatives | | 6 (5.13) | 0 (0) |
| Vitamin C | | 1 (0.85) | 0 (0) |
| Vitamin B12 | | 3 (2.56) | 1 (1.79) |
| Folic Acid | | 0 (0) | 2 (3.57) |
| Vitamin B2 | | 1 (0.85) | 0 (0) |
| Vitamin B5 | | 0 (0) | 1 (1.79) |
| Minerals | | | |
| Magnesium | | 4 (3.42) | 0 (0) |
| Iron | | 3 (2.56) | 0 (0) |
| **Immunity** | | | |
| H1-Antihistamines | | | |
| Less sedating antihistamines | | 16 (13.68) | 5 (8.93) |
| Sedative Antihistamines | | 1 (0.85) | 0 (0) |
| Vaccinations | | | |

| **Medication** | | **ME/CFS participants** | **Healthy participants** |
| --- | --- | --- | --- |
| **Nervous system** | | | |
| Antidepressants | | | |
| Influenza | | 1 (0.85) | 0 (0) |
| Herpes zoster | | 1 (0.85) | 0 (0) |
| **Endocrine system** | | | |
| Sex Hormones | | | |
| Gonadotropin-Releasing Hormone Analogs | | 1 (0.85) | 0 (0) |
| Androgens and Anabolic Steroids | | 1 (0.85) | 0 (0) |
| Thyroid Hormones | | 11 (9.40) | 0 (0) |
| GLP-1-analogues (Ozempic) | | 1 (0.85) | 0 (0) |
| Corticosteroids | | 1 (0.85) | 0 (0) |
| **Obstetrics and gynecology** | | | |
| Menopause and Hormonal Substitution | | | |
| Tibolone | | 1 (0.85) | 0 (0) |
| Estrogens | | 2 (1.71) | 1 (1.79) |
| Estrogen-progestogens | | 2 (1.71) | 0 (0) |
| Progestogens not as part of anticonception | | 2 (1.71) | 0 (0) |
| Anticonception | | | |
| Oral progestogens | | 3 (2.56) | 0 (0) |
| Oral estrogen-progestogens | | 5 (4.27) | 4 (7.14) |
| Vaginal estrogen-progestogens | | 1 (0.85) | 0 (0) |
| Intra-uterine devices | | 1 (0.85) | 0 (0) |
| Vulvovaginal disorder | | | |
| Bacterial vaginosis | | 1 (0.85) | 0 (0) |
| Vulvovaginal candidiasis | | 1 (0.85) | 0 (0) |
| **Dermatology** | | | |
| Corticoids | | | |

| **Medication** | | **ME/CFS participants** | **Healthy participants** |
|---|---|---|---|
| **Nervous system** | | | |
| Antidepressants | | | |
| Combination drugs with corticoids | | 1 (0.85) | 0 (0) |
| Strong working corticoids | | 1 (0.85) | 0 (0) |
| Weak working corticoids | | 1 (0.85) | 0 (0) |
| Very strong working corticoids | | 1 (0.85) | 0 (0) |
| Immunomodulators | | 1 (0.85) | 0 (0) |
| Isotretinoin | | 1 (0.85) | 0 (0) |
| **Osteo-articular conditions** | | | |
| Methotrexate | | 0 (0) | 1 (1.79) |
| **Infections** | | | |
| Antibacterial drugs | | | |
| Beta-lactam antibiotics | | 0 (0) | 1 (1.79) |
| Quinolones | | 1 (0.85) | 0 (0) |
| Urinary antibacterial drugs | | 1 (0.85) | 0 (0) |
| Antimycotics | Azole derivatives | 1 (0.85) | 0 (0) |
| **Ophthalmology** | | | |
| Antiallergic drugs | | 1 (0.85) | 0 (0) |
| Beta blockers (antiglaucoma) | | 1 (0.85) | 0 (0) |
| **Diverse** | | | |
| Homeopathic drugs | | 1 (0.85) | 0 (0) |
| **Urogenital system** | | | |
| Drugs for overactive bladder | | 2 (1.71) | 0 (0) |
| Phosphodiesterase inhibitors | | 1 (0.85) | 0 (0) |

Medication use was overall more prevalent in the ME/CFS participants. Values represent participant numbers and percentages (n(%)).

**Supplemental Table 8. Comparison of the MINI-S results between ME/CFS participants and healthy participants.**

| MINI diagnostics | ME/CFS participants | Healthy participants |
| --- | --- | --- |
| Depressive Episode Current | 2 (1.74) | 0 (0) |
| Depressive Episode Past - Single | 28 (24.35) | 3 (5.45) |
| Depressive Episode Past - Recurrent | 26 (22.61) | 1 (1.82) |
| Manic/Hypomanic Episode Current | 0 (0) | 0 (0) |
| Manic/Hypomanic Episode Past | 0 (0) | 0 (0) |
| Social Anxiety Disorder (SAD) | 2 (1.74) | 0 (0) |
| Social Anxiety Disorder (SAD) - Performance only | 1 (0.87) | 0 (0) |
| Panic Disorder (PD) Current | 1 (0.87) | 0 (0) |
| Panic Disorder (PD) Past | 6 (5.22) | 1 (1.82) |
| Panic Attacks without Panic Disorder (PD) | 9 (7.83) | 0 (0) |
| Agoraphobia | 2 (1.74) | 0 (0) |
| Generalized Anxiety Disorder (GAD) | 12 (10.43) | 0 (0) |
| Obsessive Compulsive Disorder (OCD) | 2 (1.74) | 0 (0) |
| Post-Traumatic Stress Disorder (PTSD) with delayed expression | 4 (3.48) | 0 (0) |
| Post-Traumatic Stress Disorder (PTSD) with dissociative symptoms | 0 (0) | 0 (0) |
| Acute Stress Disorder (ASD) | 1 (0.87) | 0 (0) |
| Attention-Deficit/Hyper Activity Disorder (ADHD) - Combined presentation | 3 (2.61) | 0 (0) |
| Attention-Deficit/Hyper Activity Disorder (ADHD) - Predominantly inattentive presentation | 9 (7.83) | 2 (3.64) |
| Attention-Deficit/Hyper Activity Disorder (ADHD) - Predominantly hyperactive/impulsive presentation | 0 (0) | 1 (1.82) |
| Anorexia Nervosa - Restricting Type | 1 (0.87) | 0 (0) |
| Anorexia Nervosa - Binge eating/purging type | 0 (0) | 0 (0) |
| Bulimia Nervosa | 0 (0) | 0 (0) |
| Alcohol Use Disorder - In sustained remission | 2 (1.74) | 0 (0) |
| Psychotic Disorders | 0 (0) | 0 (0) |

Values represent participant numbers and percentages (n(%)).

**Supplemental Table 9. Comparison of the symptom and health questionnaire data between the ME/CFS participants and healthy participants.**

| Questionnaires | Statistics | p | Effect size |
| --- | --- | --- | --- |
| SF-36 Physical health composite | $F(1,171) = 461.49$ | **<0.0001** | $\eta p^2 = 0.73$ |
| SF-36 Mental health composite | $F(1,171) = 174.48$ | **<0.0001** | $\eta p^2 = 0.51$ |
| CIS-20 Total | $F(1,171) = 288.39$ | **<0.0001** | $\eta p^2 = 0.63$ |
| CIS-20 Subjective Fatigue | $F(1,171) = 312.78$ | **<0.0001** | $\eta p^2 = 0.65$ |
| CIS-20 Concentration | $F(1,171) = 125.99$ | **<0.0001** | $\eta p^2 = 0.42$ |
| CIS-20 Motivation | $F(1,171) = 77.29$ | **<0.0001** | $\eta p^2 = 0.31$ |
| CIS-20 Physical Activity | $F(1,171) = 130.70$ | **<0.0001** | $\eta p^2 = 0.43$ |
| Trauma Score | $F(1,171) = 30.86$ | **<0.0001** | $\eta p^2 = 0.15$ |
| Trauma Impact | $F(1,171) = 29.64$ | **<0.0001** | $\eta p^2 = 0.15$ |
| GAD-7 | $F(1,171) = 63.17$ | **<0.0001** | $\eta p^2 = 0.27$ |
| PHQ-9 | $F(1,171) = 200.60$ | **<0.0001** | $\eta p^2 = 0.54$ |
| PHQ-15 | $F(1,171) = 225.30$ | **<0.0001** | $\eta p^2 = 0.57$ |
| PANAS Negative Affect | $F(1,171) = 48.86$ | **<0.0001** | $\eta p^2 = 0.22$ |
| PANAS Positive Affect | $F(1,171) = 54.99$ | **<0.0001** | $\eta p^2 = 0.24$ |
| FMPS Total | $F(1,171) = 8.52$ | **0.004** | $\eta p^2 = 0.05$ |
| FMPS Worry about error | $F(1,171) = 5.12$ | **0.025** | $\eta p^2 = 0.03$ |
| FMPS Personal standards | $F(1,171) = 4.79$ | **0.030** | $\eta p^2 = 0.03$ |
| FMPS Expectations | $F(1,171) = 0.02$ | 0.88 | $\eta p^2 = 0.00$ |
| FMPS Critic Parents | $F(1,171) = 2.20$ | 0.14 | $\eta p^2 = 0.01$ |
| FMPS Doubts | $F(1,171) = 13.28$ | **0.0004** | $\eta p^2 = 0.07$ |
| FMPS Organisation | $F(1,171) = 5.96$ | **0.016** | $\eta p^2 = 0.03$ |
| CTQ Total | $F(1,171) = 7.77$ | **0.006** | $\eta p^2 = 0.04$ |
| CTQ Emotional Abuse | $Z = -2.49$ | **0.013** | $r = 0.19$ |
| CTQ Physical Abuse | $Z = -1.58$ | 0.12 | $r = 0.12$ |
| CTQ Sexual Abuse | $Z = -1.40$ | 0.16 | $r = 0.11$ |
| CTQ Emotional Neglect | $Z = -2.77$ | **0.006** | $r = 0.21$ |
| CTQ Physical Neglect | $Z = -1.22$ | 0.22 | $r = 0.09$ |

| **Questionnaires** | **Statistics** | **p** | **Effect size** |
| --- | --- | --- | --- |
| ISAQ F1 | $F(1,171) = 0.36$ | 0.55 | $\eta p^2 = 0.002$ |
| ISAQ F2 | $F(1,171) = 0.23$ | 0.63 | $\eta p^2 = 0.001$ |
| NCPQ | $F(1,171) = 15.40$ | **0.0001** | $\eta p^2 = 0.083$ |

Statistical significance was evaluated with separate ANOVAs. The five subscores of the Childhood Trauma Questionnaire (CTQ) were analyzed with the Wilcoxon Rank Sum test. CIS-20=Checklist Individual Strength-20, FMPS=Frost Multidimensional Perfectionism Scale, GAD-7=Generalized Anxiety Disorder-7, ISAQ= Interoceptive Sensitivity and Attention Questionnaire, NCP-Q= Need for Controllability and Predictability questionnaire, PANAS= Positive and Negative Affect Schedule, PHQ-9= Patient Health Questionnaire-9, PHQ-15=Patient Health Questionnaire-15, SF-36=36-Item Short Form Health Survey, TEC=Traumatic Experience Checklist

**Supplemental Table 10. Group differences in laboratory and ambulatory cognitive and physical fatigue measures, without and with adjustment for BMI and physical activity.**

| **Variables** | Not adjusted for BMI and physical activity | | | | Adjusted for BMI and physical activity | | | |
|---|---|---|---|---|---|---|---|---|
| | **Statistics** | $\mathbf{p_{unc}}$ | $\mathbf{q_{FDR}}$ | **Effect size** | **Statistics** | $\mathbf{p_{unc}}$ | $\mathbf{q_{FDR}}$ | **Effect size** |
| Laboratory-based cognitive fatigue measures | | | | | | | | |
| Model effects | | | | | | | | |
| Group | $F(1,161)= 198.93$ | **<0.0001** | | $ηp^2=0.55$ | $F(1,165)= 153.68$ | **<0.0001** | | $ηp^2=0.48$ |
| Time | $F(7,155)=23.59$ | **<0.0001** | | $ηp^2=0.52$ | $F(7,155)=23.59$ | **<0.0001** | | $ηp^2=0.52$ |
| Group x Time | $F(7,155)=5.50$ | **<0.0001** | | $ηp^2=0.20$ | $F(7,155)=5.50$ | **<0.0001** | | $ηp^2=0.20$ |
| BMI | | | | | $F(1,159) = 0.0$ | 0.95 | | $ηp^2<0.0001$ |
| Physical activity level | | | | | $F(1,159) = 6.88$ | **0.010** | | $ηp^2 = 0.042$ |
| Planned contrast fatigue increase | | | | | | | | |
| **Between group contrasts** | | | | | | | | |
| Baseline (t-14) vs. right after task (t+00) | $t(161)=-2.66$ | 0.009 | **0.009** | | $t(161)=-2.66$ | 0.008 | **0.008** | |
| **Within group contrasts ME/CFS participants** | | | | | | | | |
| Baseline (t-14) vs. right after task (t+00) | $t(109)=-4.23$ | <0.0001 | **<0.0001** | | $t(109)=-4.23$ | <0.0001 | **<0.0001** | |
| **Within group contrasts healthy participants** | | | | | | | | |
| Baseline (t-14) vs. right after task (t+00) | $t(52)=0.42$ | 0.69 | 0.69 | | $t(52)=0.40$ | 0.69 | 0.69 | |
| Planned contrast fatigue decrease | | | | | | | | |
| **Between group contrasts** | | | | | | | | |
| Right after task (t+00) vs. 1h after task (t+1h) | $t(161)=-1.23$ | 0.22 | 0.22 | | $t(161)=-1.23$ | 0.22 | 0.22 | |
| Right after task (t+00) vs. 4h after task (t+4h) | $t(161)=-2.80$ | 0.006 | **0.006** | | $t(161)=-2.80$ | 0.006 | **0.006** | |
| Right after task (t+00) vs. 24h after task (t+24h) | $t(161)=-3.05$ | 0.003 | **0.003** | | $t(161)=-3.05$ | 0.003 | **0.003** | |
| **Within group contrasts ME/CFS participants** | | | | | | | | |
| Right after task (t+00) vs. 1h after task (t+1h) | $t(109)=3.89$ | 0.0002 | **0.0002** | | $t(109)=3.89$ | 0.0002 | **0.0002** | |
| Right after task (t+00) vs. 4h after task (t+4h) | $t(109)=1.28$ | 0.20 | 0.20 | | $t(109)=1.28$ | 0.20 | 0.20 | |

| **Variables** | Not adjusted for BMI and physical activity | | | | Adjusted for BMI and physical activity | | | |
|---|---|---|---|---|---|---|---|---|
| | **Statistics** | $\mathbf{p_{unc}}$ | $\mathbf{q_{FDR}}$ | **Effect size** | **Statistics** | $\mathbf{p_{unc}}$ | $\mathbf{q_{FDR}}$ | **Effect size** |
| Laboratory-based cognitive fatigue measures | | | | | | | | |
| Right after task (t+00) vs. 24h after task (t+24h) | t(109)=5.34 | <0.0001 | **<0.0001** | | t(109)=5.34 | <0.0001 | **<0.0001** | |
| 1h (t+1h) vs. 4h after task (t+4h) | t(109)=-2.66 | 0.009 | **0.009** | | t(109)=-2.66 | 0.009 | **0.009** | |
| 4h (t+4h) vs. 24h after task (t+24h) | t(109)=4.74 | <0.0001 | **<0.0001** | | t(109)=4.74 | <0.0001 | **<0.0001** | |
| **Within group contrasts healthy participants** | | | | | | | | |
| Right after task (t+00) vs. 1h after task (t+1h) | t(52)=5.61 | <0.0001 | **<0.0001** | | t(52)=5.61 | <0.0001 | **<0.0001** | |
| Right after task (t+00) vs. 4h after task (t+4h) | t(52)=5.02 | <0.0001 | **<0.0001** | | t(52)=5.02 | <0.0001 | **<0.0001** | |
| Right after task (t+00) vs. 24h after task (t+24h) | t(52)=8.41 | <0.0001 | **<0.0001** | | t(52)=8.41 | <0.0001 | **<0.0001** | |
| 1h (t+1h) vs. 4h after task (t+4h) | t(52)=0.77 | 0.45 | 0.45 | | t(52)=0.77 | 0.45 | 0.45 | |
| 4h (t+4h) vs. 24h after task (t+24h) | t(52)=4.97 | <0.0001 | **<0.0001** | | t(52)=4.97 | <0.0001 | **<0.0001** | |
| Laboratory-based physical fatigue measures | | | | | | | | |
| Model effects | | | | | | | | |
| Group | F(1,162)=359.99 | **<0.0001** | | $\eta p^2$=0.69 | F(1,161)=272.60 | **<0.0001** | | $\eta p^2$=0.63 |
| Time | F(5,158)=35.51 | **<0.0001** | | $\eta p^2$=0.53 | F(5,158)=35.52 | **<0.0001** | | $\eta p^2$=0.53 |
| Group x Time | F(5,158)=10.33 | **<0.0001** | | $\eta p^2$=0.25 | F(5,158)=10.33 | **<0.0001** | | $\eta p^2$=0.25 |
| BMI | | | | | F(1,160) = 0.11 | 0.74 | | $\eta p^2$=0.0007 |
| Physical activity level | | | | | F(1,160) = 4.80 | **0.030** | | $\eta p^2$ = 0.029 |
| Planned contrast fatigue increase | | | | | | | | |
| **Between group contrasts** | | | | | | | | |
| Baseline (t-30) vs. right after task (t+00) | t(162)=-2.22 | 0.028 | **0.028** | | t(162)=-2.22 | 0.028 | **0.028** | |
| **Within group contrasts ME/CFS participants** | | | | | | | | |
| Baseline (t-30) vs. right after task (t+00) | t(109)=-12.58 | <0.0001 | **<0.0001** | | t(109)=-12.58 | <0.0001 | **<0.0001** | |
| Baseline (t-30) vs. 24h after task (t+24h) | t(109)=-4.52 | <0.0001 | **<0.0001** | | t(109)=-4.52 | <0.0001 | **<0.0001** | |
| **Within group contrasts healthy participants** | | | | | | | | |
| Baseline (t-30) vs. right after task (t+00) | t(53)=-5.29 | <0.0001 | **<0.0001** | | t(53)=-5.29 | <0.0001 | **<0.0001** | |

| **Variables** | Not adjusted for BMI and physical activity | | | | Adjusted for BMI and physical activity | | | |
|---|---|---|---|---|---|---|---|---|
| | **Statistics** | $\mathbf{p_{unc}}$ | $\mathbf{q_{FDR}}$ | **Effect size** | **Statistics** | $\mathbf{p_{unc}}$ | $\mathbf{q_{FDR}}$ | **Effect size** |
| Laboratory-based cognitive fatigue measures | | | | | | | | |
| Planned contrast fatigue decrease | | | | | | | | |
| **Between group contrasts** | | | | | | | | |
| Right after task (t+00) vs. 1h after task (t+1h) | t(162)=-3.84 | 0.0002 | **0.0002** | | t(162)=-3.84 | 0.0002 | **0.0002** | |
| Right after task (t+00) vs. 4h after task (t+4h) | t(162)=-4.09 | <0.0001 | **<0.0001** | | t(162)=-4.09 | <0.0001 | **<0.0001** | |
| Right after task (t+00) vs. 24h after task (t+24h) | t(162)=-3.37 | 0.001 | **0.001** | | t(162)=-3.37 | 0.001 | **0.001** | |
| **Within group contrasts ME/CFS participants** | | | | | | | | |
| Right after task (t+00) vs. 1h after task (t+1h) | t(109)=3.75 | 0.0003 | **0.0003** | | t(109)=3.75 | 0.0003 | **0.0003** | |
| Right after task (t+00) vs. 4h after task (t+4h) | t(109)=2.61 | 0.010 | **0.010** | | t(109)=2.61 | 0.010 | **0.010** | |
| Right after task (t+00) vs. 24h after task (t+24h) | t(109)=6.17 | <0.0001 | **<0.0001** | | t(109)=6.17 | <0.0001 | **<0.0001** | |
| 1h (t+1h) vs. 4h after task (t+4h) | t(109)=-0.82 | 0.42 | 0.42 | | t(109)=-0.82 | 0.42 | 0.42 | |
| 4h (t+4h) vs. 24h after task (t+24h) | t(109)=4.87 | <0.0001 | **<0.0001** | | t(109)=4.87 | <0.0001 | **<0.0001** | |
| **Within group contrasts healthy participants** | | | | | | | | |
| Right after task (t+00) vs. 1h after task (t+1h) | t(53)=7.17 | <0.0001 | **<0.0001** | | t(53)=7.17 | <0.0001 | **<0.0001** | |
| Right after task (t+00) vs. 4h after task (t+4h) | t(53)=6.63 | <0.0001 | **<0.0001** | | t(53)=6.63 | <0.0001 | **<0.0001** | |
| Right after task (t+00) vs. 24h after task (t+24h) | t(53)=9.68 | <0.0001 | **<0.0001** | | t(53)=9.68 | <0.0001 | **<0.0001** | |
| 1h (t+1h) vs. 4h after task (t+4h) | t(53)=0.40 | 0.69 | 0.69 | | t(53)=0.40 | 0.69 | 0.69 | |
| 4h (t+4h) vs. 24h after task (t+24h) | t(53)=4.24 | <0.0001 | **<0.0001** | | t(53)=4.24 | <0.0001 | **<0.0001** | |
| Ambulatory cognitive fatigue measures | | | | | | | | |
| Model effects | | | | | | | | |
| Group | F(1,164)=175.79 | **<0.0001** | | $\eta p^2$=0.52 | F(1,165)=144.52 | **<0.0001** | | $\eta p^2$=0.47 |
| Time | F(6,156)=2.83 | **0.012** | | $\eta p^2$=0.099 | F(6,156)=2.84 | **0.012** | | $\eta p^2$=0.098 |
| Group x Time | F(6,156)=0.87 | 0.52 | | $\eta p^2$=0.032 | F(6,156)=0.87 | 0.52 | | $\eta p^2$=0.032 |
| BMI | | | | | F(1,162) = 2.02 | 0.16 | | $\eta p^2$=0.012 |
| Physical activity level | | | | | F(1,162) = 1.19 | 0.28 | | $\eta p^2$ = 0.007 |

| **Variables** | Not adjusted for BMI and physical activity | | | | Adjusted for BMI and physical activity | | | |
|---|---|---|---|---|---|---|---|---|
| | **Statistics** | $\mathbf{p_{unc}}$ | $\mathbf{q_{FDR}}$ | **Effect size** | **Statistics** | $\mathbf{p_{unc}}$ | $\mathbf{q_{FDR}}$ | **Effect size** |
| Laboratory-based cognitive fatigue measures | | | | | | | | |
| Ambulatory physical fatigue measures | | | | | | | | |
| Model effects | | | | | | | | |
| Group | $F(1,163)=120.34$ | $\mathbf{<0.0001}$ | | $ηp^2=0.43$ | $F(1,161)=92.9$ | $\mathbf{<0.0001}$ | | $ηp^2=0.37$ |
| Time | $F(6,158)=1.20$ | 0.31 | | $ηp^2=0.044$ | $F(6,158)=1.20$ | 0.31 | | $ηp^2=0.044$ |
| Group x Time | $F(6,158)=0.09$ | 0.99 | | $ηp^2=0.003$ | $F(6,158)=0.09$ | 0.99 | | $ηp^2=0.003$ |
| BMI | | | | | $F(1,161) = 0.16$ | 0.69 | | $ηp^2=0.001$ |
| Physical activity level | | | | | $F(1,161) = 0.97$ | 0.33 | | $ηp^2 = 0.006$ |

Statistical significance was evaluated with marginal linear mixed models and planned contrasts between- and within-groups following significant interaction effects ($p<0.05$). Storey's positive FDR correction was applied to the contrasts.

**Supplemental Table 11. Group differences in the systemic inflammatory outcomes at T1, T2, and T3 and the general health blood results, with and without adjustment for BMI and physical activity.**

| **Inflammatory variables** | Not adjusted for BMI and physical activity | | | | Adjusted for BMI and physical activity | | | |
|---|---|---|---|---|---|---|---|---|
| | **Statistics** | $\mathbf{p_{unc}}$ | $\mathbf{q_{FDR}}$ | **Effect size ($\eta p^2$)** | **Statistics** | $\mathbf{p_{unc}}$ | $\mathbf{q_{FDR}}$ | **Effect size ($\eta p^2$)** |
| Baseline (T1) | | | | | | | | |
| Whole model | F(7,165)=5.87 | **<0.0001** | | 0.20 | F(7,163)=4.00 | **0.0005** | | 0.15 |
| hsCRP | F(1,171)=7.64 | 0.006 | **0.006** | 0.043 | F(1,169)=3.90 | 0.0499 | **0.0499** | 0.023 |
| IFN-γ | F(1,171)=8.23 | 0.005 | **0.005** | 0.046 | F(1,169)=6.30 | 0.013 | **0.018** | 0.036 |
| IL-10 | F(1,171)=2.59 | 0.11 | 0.11 | 0.015 | F(1,169)=1.06 | 0.30 | 0.30 | 0.006 |
| IL-6 | F(1,171)=10.12 | 0.002 | **0.003** | 0.056 | F(1,169)=6.07 | 0.015 | **0.018** | 0.035 |
| IL-8 | F(1,171)=5.61 | 0.019 | **0.019** | 0.032 | F(1,169)=3.79 | 0.053 | 0.053 | 0.022 |
| TNF-α | F(1,171)=9.39 | 0.003 | **0.003** | 0.052 | F(1,169)=5.70 | 0.018 | **0.018** | 0.033 |
| TGF-β1 | F(1,171)=0.06 | 0.80 | 0.80 | 0.0004 | F(1,169)=0.12 | 0.73 | 0.73 | 0.0007 |
| Post scanning (T2) | | | | | | | | |
| Whole model | F(7,149)=2.77 | **0.009** | | 0.12 | F(7,147)=1.88 | 0.076 | | 0.082 |
| hsCRP | F(1,155)=0.38 | 0.54 | 0.54 | 0.002 | F(1,153)=1.96 | 0.16 | 0.23 | 0.013 |
| IFN-γ | F(1,155)=4.58 | 0.034 | 0.057 | 0.029 | F(1,153)=4.79 | 0.030 | 0.15 | 0.030 |
| IL-10 | F(1,155)=0.37 | 0.54 | 0.54 | 0.002 | F(1,153)=0.28 | 0.60 | 0.60 | 0.002 |
| IL-6 | F(1,155)=5.31 | 0.023 | 0.057 | 0.033 | F(1,153)=1.48 | 0.23 | 0.23 | 0.010 |
| IL-8 | F(1,155)=2.09 | 0.15 | 0.19 | 0.013 | F(1,153)=1.49 | 0.22 | 0.23 | 0.010 |
| TNF-α | F(1,155)=4.90 | 0.028 | 0.057 | 0.031 | F(1,153)=2.45 | 0.12 | 0.23 | 0.016 |
| TGF-β1 | F(1,155)=0.10 | 0.75 | 0.75 | 0.0007 | F(1,153)=0.07 | 0.79 | 0.79 | 0.0005 |
| Post ECG, MAST, and fatigue induction (T3) | | | | | | | | |
| Whole model | F(7,157)=2.52 | **0.017** | | 0.10 | F(7,155)=1.28 | 0.26 | | 0.055 |
| hsCRP | F(1,163)=8.91 | 0.003 | **0.008** | 0.052 | F(1,161)=3.33 | 0.0699 | 0.21 | 0.020 |
| IFN-γ | F(1, 163)=0.16 | 0.69 | 0.69 | 0.001 | F(1, 161)=0.01 | 0.9232 | 0.92 | 0.0001 |
| IL-10 | F(1,163)=1.07 | 0.30 | 0.38 | 0.007 | F(1,161)=1.84 | 0.1773 | 0.31 | 0.011 |
| IL-6 | F(1, 163)=9.51 | 0.002 | **0.008** | 0.055 | F(1, 161)=2.95 | 0.0877 | 0.21 | 0.018 |
| IL-8 | F(1, 163)=0.20 | 0.66 | 0.66 | 0.001 | F(1, 161)=0.05 | 0.8173 | 0.92 | 0.0003 |

| **Inflammatory variables** | Not adjusted for BMI and physical activity | | | | Adjusted for BMI and physical activity | | | |
|---|---|---|---|---|---|---|---|---|
| | **Statistics** | $\mathbf{p_{unc}}$ | $\mathbf{q_{FDR}}$ | **Effect size ($\eta p^2$)** | **Statistics** | $\mathbf{p_{unc}}$ | $\mathbf{q_{FDR}}$ | **Effect size ($\eta p^2$)** |
| Baseline (T1) | | | | | | | | |
| TNF-α | F(1, 163)=5.42 | 0.021 | **0.035** | 0.032 | F(1, 161)=3.39 | 0.0675 | 0.21 | 0.021 |
| TGF-β1 | F(1, 163)=0.35 | 0.55 | 0.55 | 0.002 | F(1, 161)=0.01 | 0.9227 | 0.92 | 0.0001 |
| General health markers | | | | | | | | |
| Whole model | F(31, 134)=0.99 | 0.50 | | 0.19 | F(31, 132)=0.76 | 0.81 | | 0.15 |
| Neutrophil/lymphocyte ratio (number/L) | F(1, 164)=0.03 | 0.87 | 0.87 | 0.0002 | F(1, 162)=0.01 | 0.91 | 0.91 | 0.0001 |
| Platelet/lymphocyte ratio (%) | F(1, 164)=2.37 | 0.13 | 0.26 | 0.014 | F(1, 162)=0.70 | 0.40 | 0.75 | 0.004 |
| Blood glucose (mg/dL) | F(1, 164)=0.0 | 0.99 | 0.99 | 0.0 | F(1, 162)=0.06 | 0.80 | 0.89 | 0.0004 |
| Antibody-synthesizing lymphocytes (number) | F(1, 164)=1.73 | 0.19 | 0.32 | 0.010 | F(1, 162)=2.43 | 0.12 | 0.42 | 0.015 |
| Reactive lymphocytes (number) | F(1, 164)=1.08 | 0.30 | 0.44 | 0.007 | F(1, 162)=0.13 | 0.72 | 0.89 | 0.0008 |
| Basophils (number/L) | F(1, 164)=0.02 | 0.89 | 0.89 | 0.0001 | F(1, 162)=0.03 | 0.87 | 0.89 | 0.0002 |
| Eosinophils (number/L) | F(1, 164)=0.16 | 0.69 | 0.80 | 0.001 | F(1, 162)=0.0 | 0.96 | 0.96 | 0.0 |
| Lymphocytes (number/L) | F(1, 164)=1.76 | 0.19 | 0.32 | 0.011 | F(1, 162)=1.20 | 0.28 | 0.60 | 0.007 |
| Monocytes (number/L) | F(1, 164)=0.06 | 0.81 | 0.81 | 0.0004 | F(1, 162)=0.32 | 0.57 | 0.81 | 0.002 |
| Neutrophils (number/L) | F(1, 164)=3.44 | 0.066 | 0.18 | 0.021 | F(1, 162)=1.48 | 0.23 | 0.56 | 0.009 |
| Immature granulocytes (number) | F(1, 164)=1.52 | 0.22 | 0.34 | 0.009 | F(1, 162)=1.37 | 0.24 | 0.56 | 0.008 |
| Albumin (g/L) | F(1, 164)=0.16 | 0.69 | 0.80 | 0.001 | F(1, 162)=0.21 | 0.65 | 0.87 | 0.001 |
| Erythrocyte sedimentation rate (mm/h) | F(1, 164)=9.20 | 0.003 | **0.046** | 0.053 | F(1, 162)=4.98 | 0.027 | 0.30 | 0.030 |
| Creatine kinase (U/L) | F(1, 164)=0.66 | 0.42 | 0.58 | 0.004 | F(1, 162)=0.50 | 0.48 | 0.81 | 0.003 |
| Alpha 1-globulin (g/L) | F(1, 164)=4.14 | 0.044 | 0.14 | 0.025 | F(1, 162)=1.03 | 0.31 | 0.62 | 0.006 |
| Alpha 2-globulin (g/L) | F(1, 164)=7.90 | 0.006 | **0.046** | 0.046 | F(1, 162)=4.24 | 0.041 | 0.30 | 0.026 |
| Beta-globulin (g/L) | F(1, 164)=3.12 | 0.079 | 0.20 | 0.019 | F(1, 162)=0.39 | 0.53 | 0.81 | 0.002 |
| Gamma-globulin (g/L) | F(1, 164)=0.0 | 0.98 | 0.98 | 0.00 | F(1, 162)=0.03 | 0.87 | 0.89 | 0.0002 |
| Ferritin (µg/L) | F(1, 164)=0.0 | 0.97 | 0.97 | 0.00 | F(1, 162)=0.0 | 0.98 | 0.98 | 0.00 |
| HDL-Cholesterol (mg/dL) | F(1, 164)=4.04 | 0.046 | 0.14 | 0.024 | F(1, 162)=1.41 | 0.24 | 0.56 | 0.009 |
| Hemoglobin (g/dL) | F(1, 164)=0.06 | 0.81 | 0.81 | 0.0004 | F(1, 162)=0.01 | 0.90 | 0.90 | 0.0001 |
| LDL-Cholesterol (mg/dL) | F(1, 164)=2.98 | 0.086 | 0.20 | 0.018 | F(1, 162)=3.70 | 0.056 | 0.31 | 0.022 |

| **Inflammatory variables** | Not adjusted for BMI and physical activity | | | | Adjusted for BMI and physical activity | | | |
|---|---|---|---|---|---|---|---|---|
| | **Statistics** | $\mathbf{p_{unc}}$ | $\mathbf{q_{FDR}}$ | **Effect size ($\mathbf{\eta p^2}$)** | **Statistics** | $\mathbf{p_{unc}}$ | $\mathbf{q_{FDR}}$ | **Effect size ($\mathbf{\eta p^2}$)** |
| Baseline (T1) | | | | | | | | |
| Neutrophil Granularity Intensity (SI) | $F(1, 164)=0.0$ | 0.95 | 0.95 | 0.00 | $F(1, 162)=0.30$ | 0.58 | 0.81 | 0.002 |
| Neutrophil-Reactive Index (FI) | $F(1, 164)=0.18$ | 0.67 | 0.80 | 0.001 | $F(1, 162)=0.47$ | 0.49 | 0.81 | 0.003 |
| Non-HDL-Cholesterol (mg/dL) | $F(1, 164)=5.06$ | 0.026 | 0.11 | 0.03 | $F(1, 162)=4.94$ | 0.028 | 0.30 | 0.030 |
| Plateletcrit (%) | $F(1, 164)=8.11$ | 0.005 | **0.046** | 0.047 | $F(1, 162)=4.17$ | 0.043 | 0.30 | 0.025 |
| Triglycerides (mg/dL) | $F(1, 164)=6.34$ | 0.013 | 0.079 | 0.037 | $F(1, 162)=2.47$ | 0.12 | 0.42 | 0.015 |
| Urea (mg/dL) | $F(1, 164)=0.01$ | 0.92 | 0.92 | 0.0001 | $F(1, 162)=0.03$ | 0.87 | 0.89 | 0.0002 |
| Vitamin B12 (ng/L) | $F(1, 164)=2.23$ | 0.14 | 0.26 | 0.013 | $F(1, 162)=2.41$ | 0.12 | 0.42 | 0.015 |
| White blood cell count (number/L) | $F(1, 164)=4.97$ | 0.027 | 0.11 | 0.029 | $F(1, 162)=2.22$ | 0.14 | 0.44 | 0.014 |
| Hematocrit | $F(1, 164)=0.02$ | 0.89 | 0.89 | 0.0001 | $F(1, 162)=0.01$ | 0.92 | 0.92 | 0.0001 |

Statistical significance was evaluated with four one-way MANOVAs and Storey's positive FDR correction. hsCRP=high-sensitivity C-reactive protein

**Supplemental Table 12. Group differences in self-reported stress, pain, and discomfort ratings during the Maastricht Acute Stress Test (MAST), in ambulatory stress levels, in autonomic stress markers in rest and during the Paced Auditory Serial Addition Test (PASAT), and negative affect (NA) levels during the Montreal Imaging Stress Task (MIST), with and without adjustments for BMI and physical activity levels.**

| **Variables** | Not adjusted for BMI and physical activity | | | | Adjusted for BMI and physical activity | | | |
| --- | --- | --- | --- | --- | --- | --- | --- | --- |
| | **Statistics** | $\mathbf{p_{unc}}$ | $\mathbf{q_{FDR}}$ | **Effect size** | **Statistics** | $\mathbf{p_{unc}}$ | $\mathbf{q_{FDR}}$ | **Effect size** |
| Self-reported stress MAST | | | | | | | | |
| Model effects | | | | | | | | |
| Group | $F(1,164)= 37.30$ | **<0.0001** | | $\eta p^2=0.19$ | $F(1,164)= 34.98$ | **<0.0001** | | $\eta p^2=0.18$ |
| Time | $F(3,162)= 66.63$ | **<0.0001** | | $\eta p^2=0.55$ | $F(3,162)= 66.63$ | **<0.0001** | | $\eta p^2=0.55$ |
| Group x Time | $F(3,162)= 2.58$ | 0.056 | | $\eta p^2=0.046$ | $F(3,162)= 2.58$ | 0.056 | | $\eta p^2=0.046$ |
| BMI | | | | | $F(1,162) = 2.86$ | 0.093 | | $\eta p^2=0.017$ |
| Physical activity level | | | | | $F(1,162) = 0.03$ | 0.87 | | $\eta p^2 = 0.0002$ |
| Self-reported pain MAST | | | | | | | | |
| Model effects | | | | | | | | |
| Group | $F(1,164)= 65.54$ | **<0.0001** | | $\eta p^2=0.29$ | $F(1,163)= 52.96$ | **<0.0001** | | $\eta p^2=0.25$ |
| Time | $F(3,162)=106.05$ | **<0.0001** | | $\eta p^2=0.66$ | $F(3,162)= 106.05$ | **<0.0001** | | $\eta p^2=0.66$ |
| Group x Time | $F(3,162)=7.38$ | **0.0001** | | $\eta p^2=0.12$ | $F(3,162)= 7.38$ | **0.0001** | | $\eta p^2=0.12$ |
| BMI | | | | | $F(1,162) = 0.07$ | 0.79 | | $\eta p^2=0.0005$ |
| Physical activity level | | | | | $F(1,162) = 0.03$ | 0.85 | | $\eta p^2 = 0.0002$ |
| Planned contrasts | | | | | | | | |
| Pre-stress to pre-stress (t-20 vs. t-10) | $t(164) = 0.95$ | 0.35 | 0.35 | | $t(164) = 0.95$ | 0.35 | 0.35 | |
| Pre-to mid stress (t-10 vs. t-05) | $t(164) = 4.48$ | <0.0001 | **0.0002** | | $t(164) = 4.48$ | <0.0001 | **0.0002** | |
| Mid-stress to post-stress (t-05 vs. t+00) | $t(164) = -1.05$ | 0.30 | 0.30 | | $t(164) = -1.05$ | 0.30 | 0.30 | |
| Self-reported discomfort MAST | | | | | | | | |
| Model effects | | | | | | | | |

| **Variables** | Not adjusted for BMI and physical activity | | | | Adjusted for BMI and physical activity | | | |
|---|---|---|---|---|---|---|---|---|
| | **Statistics** | $\mathbf{p_{unc}}$ | $\mathbf{q_{FDR}}$ | **Effect size** | **Statistics** | $\mathbf{p_{unc}}$ | $\mathbf{q_{FDR}}$ | **Effect size** |
| Self-reported stress MAST | | | | | | | | |
| Group | $F(1,164)= 30.78$ | **<0.0001** | | $ηp^2=0.16$ | $F(1,162)= 34.81$ | **<0.0001** | | $ηp^2=0.18$ |
| Time | $F(3,162) = 107.06$ | **<0.0001** | | $ηp^2=0.67$ | $F(3,162)= 107.06$ | **<0.0001** | | $ηp^2=0.67$ |
| Group x Time | $F(3,162)=3.23$ | **0.024** | | $ηp^2=0.056$ | $F(3,162)= 3.23$ | **0.024** | | $ηp^2=0.056$ |
| BMI | | | | | $F(1,162) = 6.67$ | **0.011** | | $ηp^2=0.040$ |
| Physical activity level | | | | | $F(1,162) = 0.42$ | 0.52 | | $ηp^2 = 0.003$ |
| Planned contrasts | | | | | | | | |
| Pre-stress to pre-stress (t-20 vs. t-10) | $t(164) = 0.26$ | 0.80 | 0.80 | | $t(164) = 0.26$ | 0.80 | 0.80 | |
| Pre-to mid stress (t-10 vs. t-05) | $t(164) = 2.39$ | 0.018 | **0.035** | | $t(164) = 2.39$ | 0.018 | **0.036** | |
| Mid-stress to post-stress (t-05 vs. t+00) | $t(164) = -2.12$ | 0.036 | **0.036** | | $t(164) = -2.12$ | 0.036 | **0.036** | |
| Cortisol during MAST | | | | | | | | |
| Group | $F(1,164)= 0.09$ | 0.77 | | $ηp^2=0.000$ | $F(1,169)= 0.11$ | 0.74 | | $ηp^2=0.000$ |
| Time | $F(7,158)= 54.24$ | **<0.0001** | | $ηp^2=0.71$ | $F(7,158)= 54.24$ | **<0.0001** | | $ηp^2=0.71$ |
| Group x Time | $F(7,158)= 0.32$ | 0.95 | | $ηp^2=0.014$ | $F(7,158)= 0.32$ | 0.95 | | $ηp^2=0.014$ |
| BMI | | | | | $F(1,162)= 0.29$ | 0.59 | | $ηp^2=0.002$ |
| Physical activity level | | | | | $F(1,162) = 0.010$ | 0.92 | | $ηp^2 = 0.000$ |
| Ambulatory self-reported stress | | | | | | | | |
| Model effects | | | | | | | | |
| Group | $F(1,163)= 53.63$ | **<0.0001** | | $ηp^2=0.25$ | $F(1,162)= 42.38$ | **<0.0001** | | $ηp^2=0.21$ |
| Time | $F(6,157)=0.90$ | 0.49 | | $ηp^2=0.033$ | $F(6,157)= 0.90$ | 0.49 | | $ηp^2=0.034$ |
| Group x Time | $F(6,157)=0.85$ | 0.53 | | $ηp^2=0.032$ | $F(6,157)= 0.85$ | 0.53 | | $ηp^2=0.032$ |
| BMI | | | | | $F(1,162) = 2.11$ | 0.15 | | $ηp^2=0.013$ |
| Physical activity level | | | | | $F(1,162) = 1.35$ | 0.25 | | $ηp^2 = 0.008$ |
| Unstimulated HR and HRV | | | | | | | | |
| HR | $F(1,165)= 4.98$ | | **0.027** | $ηp^2=0.029$ | $F(1,163)= 2.45$ | 0.12 | 0.12 | $ηp^2=0.015$ |

| **Variables** | Not adjusted for BMI and physical activity | | | | Adjusted for BMI and physical activity | | | |
|---|---|---|---|---|---|---|---|---|
| | **Statistics** | $\mathbf{p_{unc}}$ | $\mathbf{q_{FDR}}$ | **Effect size** | **Statistics** | $\mathbf{p_{unc}}$ | $\mathbf{q_{FDR}}$ | **Effect size** |
| Self-reported stress MAST | | | | | | | | |
| BMI | | | | | $F(1,163)= 0.06$ | 0.81 | | $\eta p^2=0.0004$ |
| Physical activity level | | | | | $F(1,163)= 1.74$ | 0.19 | | $\eta p^2=0.011$ |
| HRV | $F(1,165)= 4.82$ | | **0.030** | $\eta p^2=0.028$ | $F(1,163)= 1.18$ | 0.28 | 0.28 | $\eta p^2=0.007$ |
| BMI | | | | | $F(1,163)= 0.67$ | 0.41 | | $\eta p^2=0.004$ |
| Physical activity level | | | | | $F(1,163)= 5.66$ | **0.019** | | $\eta p^2=0.027$ |
| HR during PASAT | | | | | | | | |
| Group | $F(1,161)= 5.16$ | **0.024** | | $\eta p^2=0.031$ | $F(1,160)= 2.69$ | 0.10 | | $\eta p^2=0.017$ |
| Time | $F(2,160)= 7.02$ | **0.001** | | $\eta p^2=0.081$ | $F(2,160)= 7.02$ | **0.001** | | $\eta p^2=0.081$ |
| Group x Time | $F(2,160)= 1.60$ | 0.21 | | $\eta p^2=0.020$ | $F(2,160)= 1.60$ | 0.21 | | $\eta p^2=0.020$ |
| BMI | | | | | $F(1,159) = 1.55$ | 0.22 | | $\eta p^2=0.010$ |
| Physical activity level | | | | | $F(1,159) = 0.45$ | 0.51 | | $\eta p^2 = 0.003$ |
| HRV during PASAT | | | | | | | | |
| Group | $F(1,161)= 4.82$ | **0.030** | | $\eta p^2=0.029$ | $F(1,160)= 1.38$ | 0.24 | | $\eta p^2=0.009$ |
| Time | $F(2,160)=3.97$ | **0.021** | | $\eta p^2= 0.047$ | $F(2,160)= 3.97$ | **0.021** | | $\eta p^2=0.047$ |
| Group x Time | $F(2,160)=0.80$ | 0.45 | | $\eta p^2=0.010$ | $F(2,160)= 0.80$ | 0.45 | | $\eta p^2=0.010$ |
| BMI | | | | | $F(1,159) = 0.72$ | 0.40 | | $\eta p^2=0.005$ |
| Physical activity level | | | | | $F(1,159) = 4.36$ | **0.038** | | $\eta p^2 = 0.027$ |
| NA during MIST | | | | | | | | |
| Group | $F(1,125)= 20.47$ | **<0.0001** | | $\eta p^2=0.14$ | $F(1,119) = 12.45$ | **0.0006** | | $\eta p^2=0.095$ |
| Time | $F(4,123) = 41.43$ | **<0.0001** | | $\eta p^2=0.57$ | $F(4,114) = 38.08$ | **<0.0001** | | $\eta p^2=0.57$ |
| Group x Time | $F(4,123)=1.50$ | 0.21 | | $\eta p^2=0.047$ | $F(4,114) = 1.77$ | 0.14 | | $\eta p^2=0.059$ |
| BMI | | | | | $F(1,114) = 2.24$ | 0.14 | | $\eta p^2=0.019$ |
| Physical activity level | | | | | $F(1,114) = 0.34$ | 0.56 | | $\eta p^2 = 0.003$ |

NA was adjusted for scanner type. Baseline heart rate (HR) and heart rate variability (HRV) were evaluated with one-way ANOVAs and Storey's positive FDR correction. All other variables were assessed with marginal linear mixed models, followed by between-group contrasts with positive FDR correction when the group x time interaction effects was significant ($p < 0.05$).

**Supplemental Table 13. Results of the individual region of interest (ROI) analyses.**

| ROI area | Number of voxels | Volume/mm3 | Statistics | $p_{unc}$ | $q_{FDR}$ | Effect size (Cohen’s d) |
|---|---|---|---|---|---|---|
| Whole model | | | $F(8,124) = 0.99$ | 0.45 | | |
| Amygdala left | 669 | 5352 | $t(131) = -2.05$ | 0.043 | 0.34 | -0.36 |
| Amygdala right | 642 | 5136 | $t(131) = -1.14$ | 0.26 | 0.47 | -0.20 |
| Thalamus left | 244 | 1952 | $t(131) = -0.94$ | 0.35 | 0.47 | -0.16 |
| Thalamus right | 247 | 1976 | $t(131) = -1.05$ | 0.29 | 0.47 | -0.18 |
| Anterior insula left | 1086 | 8688 | $t(131) = -0.74$ | 0.46 | 0.52 | -0.13 |
| Anterior insula right | 980 | 7840 | $t(131) = -0.64$ | 0.52 | 0.52 | -0.11 |
| IFG/vlPFC left | 1354 | 10832 | $t(131) = -1.57$ | 0.12 | 0.47 | -0.27 |
| IFG/vlPFC right | 1344 | 10752 | $t(131) = -1.10$ | 0.27 | 0.47 | -0.19 |

Number of voxels correspond to the number of voxels covered by the region. Volume/$mm^3$ represents the size of the ROI. Statistical significance was evaluated with a one-way MANOVA and ROI-based ANOVAs. Adjustment for scanner type and Storey's positive FDR correction for multiple testing was applied to the outcomes. IFG/vlPFC = inferior frontal gyrus/ventrolateral prefrontal cortex

**Supplemental Table 14. Path coefficients for path a, path b, and path c’ in the whole-brain principal directions of mediation (PDM) analyses identifying distinct brain response patterns statistically accounting for the case-control differences in self-reported negative affect (NA) during the Montreal Imaging Stress Task (MIST).**

| | Adjusted for scanner | | | | Adjusted for scanner, BMI, and physical activity | | | |
|---|---|---|---|---|---|---|---|---|
| | **path a** | **path b** | **path ab** | **path c’** | **path a** | **path b** | **path ab** | **path c’** |
| PDM 1 | 11.81 | -0.13 | -1.52 | 4.80 | 12.06 | -0.12 | -1.44 | 4.32 |
| PDM 2 | 8.83 | 0.086 | 0.76 | 2.52 | 7.3 | 0.077 | 0.56 | 2.33 |

Two brain response patterns are associated with the difference in self-reported NA during the MIST between ME/CFS and healthy individuals thresholded at $q_{FDR} < 0.05$. Path a portrays the association between “group” (X) and the brain mediator pattern response (M). Path b stands for the association between the brain mediator pattern response (M) and the averaged self-reported NA during the MIST (Y). The absolute coefficients for the indirect ab path reflect to which extent the effect of group on NA ratings is statistically accounted for by the brain pattern. The difference in magnitude of the coefficient values between different paths (a, b, ab) can be attributed to differences in nature and scaling of X (binary variable, -1 for healthy participants, 1 for ME/CFS participants), M (brain response), and Y (continuous variable), rather than the relevance or robustness of the dependence. Analyses were adjusted for scanner type and repeated with additional adjustment for BMI, and physical activity levels. Voxel-wise multiple-comparison correction was applied using Storey's FDR.

**Supplemental Table 15. Peak coordinates and cluster information of the principal directions of mediation (PDM) analyses.**

| Canlab 2024 combined atlas label | Cluster size (k) | Max ab coefficient | MNI coordinates (mm) | | | Percentage covered by label |
|---|---|---|---|---|---|---|
| | | | **X** | **Y** | **Z** | |
| Adjusted for scanner | | | | | | |
| PDM1 positive weights | | | | | | |
| Amygdala basolateral complex: lateral nucleus;Intercalated nuclei most proximal to basolateral complex: lateral nucleus; (right) | 8 | 28 | 2 | -27 | 0.0066813 | 100 |
| Anteroventral_(left) | 48 | -3 | -1 | 6 | 0.0074231 | 100 |
| Area 11l (Left) | 64 | -29 | 38 | -9 | 0.0068687 | 100 |
| Area 9 Middle (Left) | 112 | -3 | 54 | 24 | 0.0079822 | 100 |
| Area 9 Middle (Right) | 24 | 4 | 52 | 22 | 0.0069344 | 100 |
| Area 9 anterior (Left) | 24 | -17 | 56 | 30 | 0.0067255 | 100 |
| Area 9 anterior (Right) | 16 | 22 | 58 | 32 | 0.0067902 | 100 |
| Area TG Ventral (Left) | 32 | -41 | 4 | -45 | 0.0070133 | 100 |
| Area TG Ventral (Right) | 592 | 40 | -3 | -47 | 0.0087562 | 91 |
| Area TG Ventral (Right) | 200 | 24 | 6 | -45 | 0.008952 | 96 |
| Area TG dorsal (Left) | 40 | -49 | 8 | -41 | 0.0068084 | 100 |
| Area TG dorsal (Right) | 16 | 30 | 18 | -45 | 0.0069472 | 100 |
| Area TG dorsal (Right) | 8 | 32 | 14 | -33 | 0.00645 | 100 |
| Area a24 (Left) | 240 | -7 | 36 | -7 | 0.010367 | 77 |
| Area a24 (Right) | 168 | 4 | 34 | -5 | 0.010178 | 95 |
| Extended Amygdala: Bed Nuclei of the Stria Terminalis (BNST) and Sublenticular Extended Amygdala (SLEA) (right) | 24 | 8 | 4 | 6 | 0.006941 | 67 |
| Left hippocampal cornu ammonis 1 | 16 | -19 | -39 | 4 | 0.0068343 | 100 |
| Medulla left | 904 | -3 | -37 | -63 | 0.03211 | 51 |
| Midbrain right caudal dorsal | 208 | 4 | -9 | -3 | 0.0085142 | 23 |
| Midbrain right rostral dorsal | 24 | 24 | -19 | -11 | 0.0066094 | 100 |
| Orbital Frontal Complex (Left) | 72 | -11 | 44 | -23 | 0.0074269 | 100 |

| **Canlab 2024 combined atlas label** | **Cluster size (k)** | **Max ab coefficient** | **MNI coordinates (mm)** | | | **Percentage covered by label** |
| --- | --- | --- | --- | --- | --- | --- |
| | | | **X** | **Y** | **Z** | |
| Adjusted for scanner | | | | | | |
| Orbital Frontal Complex (Right) | 80 | 10 | 48 | -25 | 0.0078254 | 100 |
| Perirhinal Ectorhinal Cortex (Left) | 2528 | -33 | -5 | -39 | 0.016139 | 54 |
| Perirhinal Ectorhinal Cortex (Right) | 40 | 24 | 8 | -33 | 0.0077166 | 80 |
| Pons left rostral dorsal | 936 | -13 | -31 | -33 | 0.014061 | 32 |
| Pons right caudal ventral | 520 | 2 | -27 | -47 | 0.01072 | 51 |
| Pons right rostral ventral | 8 | 18 | -29 | -39 | 0.0065499 | 100 |
| Pons right rostral ventral | 8 | 10 | -19 | -37 | 0.0064731 | 100 |
| Pons right rostral ventral | 64 | 2 | -25 | -33 | 0.006849 | 63 |
| Pons right rostral ventral | 112 | 18 | -25 | -31 | 0.0090386 | 100 |
| Pons right rostral ventral | 16 | 8 | -15 | -31 | 0.0068191 | 100 |
| Pons right rostral ventral | 8 | 6 | -13 | -29 | 0.0086231 | 100 |
| Pulvinar_medial_(medial_subdivision)_(right) | 112 | 6 | -27 | 10 | 0.0083311 | 100 |
| Region 11 from SUIT_Cerebellum_MNI152NLin2009cAsym | 264 | -39 | -73 | -49 | 0.0092481 | 100 |
| Region 11 from SUIT_Cerebellum_MNI152NLin2009cAsym | 136 | -49 | -49 | -45 | 0.0081653 | 82 |
| Region 2 from SUIT_Cerebellum_MNI152NLin2009cAsym | 16 | 26 | -33 | -37 | 0.007253 | 100 |
| Region 20 from SUIT_Cerebellum_MNI152NLin2009cAsym | 64 | -13 | -45 | -63 | 0.011274 | 100 |
| Region 28 from SUIT_Cerebellum_MNI152NLin2009cAsym | 56 | 24 | -37 | -43 | 0.0083259 | 100 |
| Region 3 from SUIT_Cerebellum_MNI152NLin2009cAsym | 416 | -27 | -35 | -33 | 0.011393 | 69 |
| Region 45 from tian_3t_fmriprep20 | 520 | -17 | 22 | 4 | 0.012684 | 94 |
| Region 7 from SUIT_Cerebellum_MNI152NLin2009cAsym | 392 | 34 | -43 | -41 | 0.0079589 | 39 |
| RetroSplenial Complex (Left) | 16 | -1 | -49 | 22 | 0.0070688 | 50 |
| Ventral_anterior_(right) | 8 | 8 | -1 | 6 | 0.0067165 | 100 |
| fourth visual area (Right) | 360 | 32 | -91 | 22 | 0.0094345 | 89 |

| **Canlab 2024 combined atlas label** | **Cluster size (k)** | **Max ab coefficient** | **MNI coordinates (mm)** | | | **Percentage covered by label** |
|---|---|---|---|---|---|---|
| | | | **X** | **Y** | **Z** | |
| Adjusted for scanner | | | | | | |
| second visual area (Left) | 24 | -13 | -89 | -17 | 0.006921 | 100 |
| PDM1 negative weights | | | | | | |
| Amygdala central nucleus; corticomedial group: medial nucleus; corticomedial group: periamygdaloid cortex;Amygdalostriatal transition area;Anterior amygdaloid area;Intercalated nuclei most proximal to central nucleus;Intercalated nuclei most proximal to corticomedial group: medial nucleus;Intercalated nuclei most proximal to corticomedial group: periamygdaloid cortex;Intercalated nuclei most proximal to Amygdalostriatal transition area;Intercalated nuclei most proximal to Anteroir amygdaloid area; (left) | 88 | -19 | -3 | -17 | -0.0083763 | 73 |
| Area 10v (Left) | 8512 | -3 | 60 | -15 | -0.03172 | 28 |
| Area 10v (Right) | 8 | 2 | 44 | -21 | -0.0068283 | 100 |
| Area 7 postcentral (Left) | 16 | -35 | -43 | 70 | -0.0066029 | 100 |
| Area 88 Lateral (Left) | 8 | -7 | 42 | 56 | -0.0064665 | 100 |
| Area OP4/PV (Right) | 344 | 54 | -17 | 14 | -0.0093244 | 42 |
| Area STGa (Left) | 16 | -47 | 14 | -11 | -0.0070846 | 100 |
| Area STGa (Right) | 160 | 52 | 18 | -15 | -0.0080045 | 100 |
| Area a24 (Right) | 8 | 2 | 40 | -1 | -0.0064663 | 100 |
| Area anterior 47r (Left) | 32 | -49 | 48 | -7 | -0.006602 | 100 |
| Area anterior 47r (Right) | 112 | 48 | 50 | -7 | -0.0072074 | 64 |
| Auditory 5 Complex (Left) | 160 | -61 | 8 | -7 | -0.0088422 | 75 |
| Extended Amygdala: Bed Nuclei of the Stria Terminalis (BNST) and Sublenticular Extended Amygdala (SLEA) (right) | 128 | 4 | 6 | -7 | -0.009129 | 44 |
| Midbrain left caudal | 376 | -1 | -17 | -21 | -0.011948 | 51 |
| Nucleus Accumbens. putative shell (left) | 224 | -5 | 4 | -11 | -0.0092955 | 46 |
| Para-Insular Area (Right) | 80 | 48 | -9 | -3 | -0.0073547 | 40 |

| **Canlab 2024 combined atlas label** | **Cluster size (k)** | **Max ab coefficient** | **MNI coordinates (mm)** | | | **Percentage covered by label** |
| --- | --- | --- | --- | --- | --- | --- |
| | | | **X** | **Y** | **Z** | |
| Adjusted for scanner | | | | | | |
| Pons left rostral dorsal | 384 | -7 | -49 | -37 | -0.01116 | 35 |
| Pons right caudal dorsal | 24 | 10 | -45 | -37 | -0.0068772 | 100 |
| Pons right caudal ventral | 8 | 2 | -17 | -43 | -0.0074517 | 100 |
| PreSubiculum (Left) | 48 | -17 | -33 | -17 | -0.0073536 | 83 |
| PreSubiculum (Left) | 16 | -13 | -39 | -11 | -0.0067673 | 100 |
| PreSubiculum (Left) | 16 | -11 | -39 | -7 | -0.0076923 | 100 |
| PreSubiculum (Right) | 1016 | 6 | -35 | -11 | -0.011686 | 20 |
| Region 1 from SUIT_Cerebellum_MNI152NLin2009cAsym | 96 | -7 | -43 | -11 | -0.010157 | 100 |
| Region 2 from SUIT_Cerebellum_MNI152NLin2009cAsym | 32 | 18 | -35 | -21 | -0.0085174 | 100 |
| Region 2 from SUIT_Cerebellum_MNI152NLin2009cAsym | 40 | 2 | -51 | -1 | -0.0072982 | 100 |
| Region 22 from SUIT_Cerebellum_MNI152NLin2009cAsym | 8 | 12 | -53 | -63 | -0.0064424 | 100 |
| Region 23 from SUIT_Cerebellum_MNI152NLin2009cAsym | 608 | -3 | -53 | -59 | -0.014737 | 37 |
| Region 26 from SUIT_Cerebellum_MNI152NLin2009cAsym | 24 | -17 | -35 | -47 | -0.0074985 | 100 |
| Region 3 from SUIT_Cerebellum_MNI152NLin2009cAsym | 176 | -19 | -43 | -25 | -0.0080696 | 77 |
| Region 3 from SUIT_Cerebellum_MNI152NLin2009cAsym | 8 | -3 | -67 | -9 | -0.0064533 | 100 |
| Region 6 from SUIT_Cerebellum_MNI152NLin2009cAsym | 104 | -3 | -71 | -13 | -0.0084309 | 77 |
| Right inferior olivary nucleus | 808 | -1 | -35 | -53 | -0.011899 | 26 |
| infundibular nucleus. ventromedial nucleus. supraoptic nucleus. lateral tubular nucleus. tuberomamillary nucleus (right) | 24 | 4 | -5 | -17 | -0.0078077 | 67 |
| PDM2 positive weights | | | | | | |
| Area 10v (Left) | 1072 | -7 | 60 | -17 | 0.013823 | 63 |

| **Canlab 2024 combined atlas label** | **Cluster size (k)** | **Max ab coefficient** | **MNI coordinates (mm)** | | | **Percentage covered by label** |
| --- | --- | --- | --- | --- | --- | --- |
| | | | **X** | **Y** | **Z** | |
| Adjusted for scanner | | | | | | |
| Area 11l (Left) | 24 | -31 | 40 | -9 | 0.006741 | 100 |
| Area 13l (Left) | 40 | -19 | 28 | -19 | 0.0072355 | 100 |
| Area 25 (Left) | 96 | -7 | 28 | -13 | 0.0074732 | 100 |
| Area STGa (Left) | 8 | -57 | 14 | -15 | 0.0064642 | 100 |
| Area STGa (Left) | 8 | -59 | 12 | -13 | 0.0065335 | 100 |
| Area TG Ventral (Left) | 208 | -29 | 2 | -47 | 0.010787 | 100 |
| Area TG Ventral (Right) | 560 | 26 | 2 | -43 | 0.0086673 | 64 |
| Area TG dorsal (Left) | 32 | -39 | 16 | -35 | 0.0069522 | 100 |
| Area a24 (Right) | 96 | 4 | 34 | -5 | 0.0081932 | 100 |
| Area p32 (Left) | 120 | -15 | 50 | -3 | 0.0079756 | 87 |
| Area s32 (Right) | 96 | 8 | 32 | -13 | 0.0073234 | 92 |
| Extended Amygdala: Bed Nuclei of the Stria Terminalis (BNST) and Sublenticular Extended Amygdala (SLEA) (left) | 16 | -7 | 2 | 2 | 0.0066284 | 100 |
| Left inferior colliculus | 48 | -3 | -37 | -7 | 0.0080391 | 50 |
| Medulla right | 2968 | -1 | -45 | -65 | 0.027453 | 24 |
| Nucleus Accumbens. putative shell (left) | 72 | -9 | 10 | -7 | 0.0073773 | 67 |
| NucleusAccumbens. putative shell (right) | 352 | 8 | 12 | -11 | 0.0088867 | 86 |
| Orbital Frontal Complex (Right) | 6048 | -3 | 44 | -21 | 0.021148 | 22 |
| Perirhinal Ectorhinal Cortex (Left) | 512 | -35 | -5 | -39 | 0.0096437 | 84 |
| Pons left ventral | 1424 | -3 | -19 | -35 | 0.014222 | 61 |
| PreSubiculum (Left) | 824 | -21 | -27 | -23 | 0.013122 | 47 |
| Primary visual cortex (Left) | 16 | -21 | -75 | 6 | 0.0063601 | 100 |
| Primary visual cortex (Right) | 328 | 4 | -91 | -5 | 0.0083129 | 73 |
| Primary visual cortex (Right) | 1224 | 10 | -71 | 12 | 0.0085093 | 92 |
| Region 11 from SUIT_Cerebellum_MNI152NLin2009cAsym | 32 | -41 | -71 | -55 | 0.0067991 | 75 |

| **Canlab 2024 combined atlas label** | **Cluster size (k)** | **Max ab coefficient** | **MNI coordinates (mm)** | | | **Percentage covered by label** |
|---|---|---|---|---|---|---|
| | | | **X** | **Y** | **Z** | |
| Adjusted for scanner | | | | | | |
| Region 17 from SUIT_Cerebellum_MNI152NLin2009cAsym | 16 | -35 | -61 | -59 | 0.0065331 | 100 |
| Region 19 from tian_3t_fmriprep20 | 8 | 8 | 6 | 12 | 0.0063773 | 100 |
| Region 27 from SUIT_Cerebellum_MNI152NLin2009cAsym | 296 | -3 | -49 | -35 | 0.014391 | 54 |
| Region 44 from tian_3t_fmriprep20 | 40 | -7 | 14 | 10 | 0.007239 | 80 |
| Ventral_anterior_(left) | 64 | -5 | -5 | -1 | 0.0082911 | 63 |
| posterior OFC Complex (Left) | 8 | -5 | 14 | -15 | 0.0063872 | 100 |
| second visual area (Left) | 1104 | -17 | -91 | -13 | 0.0090723 | 55 |
| second visual area (Left) | 24 | -7 | -95 | 16 | 0.0065153 | 100 |
| PDM2 negative weights | | | | | | |
| Anterior Ventral Insular Area (Left) | 16 | -27 | 30 | -3 | -0.0072581 | 100 |
| Area 10d (Left) | 96 | -5 | 60 | 4 | -0.0096333 | 83 |
| Area 10d (Right) | 16 | 4 | 68 | 16 | -0.0064565 | 100 |
| Area 10v (Left) | 24 | -5 | 54 | -27 | -0.0074393 | 100 |
| Area 44 (Right) | 16 | 48 | 18 | -3 | -0.0068005 | 100 |
| Area 45 (Right) | 8 | 48 | 22 | -3 | -0.0063375 | 100 |
| Area 9 Middle (Right) | 800 | 8 | 54 | 4 | -0.011054 | 41 |
| Area 9 Middle (Right) | 40 | 4 | 62 | 34 | -0.0071399 | 100 |
| Area 9 anterior (Right) | 16 | 26 | 62 | 24 | -0.0066632 | 100 |
| Area 9 anterior (Right) | 8 | 12 | 68 | 24 | -0.0064374 | 100 |
| Area 9 anterior (Right) | 48 | 14 | 64 | 28 | -0.0068664 | 100 |
| Area 9-46d (Right) | 16 | 32 | 54 | 30 | -0.006479 | 100 |
| Area Frontal Opercular 5 (Right) | 120 | 32 | 32 | 4 | -0.0074908 | 73 |
| Area TG Ventral (Left) | 192 | -43 | -3 | -47 | -0.0098078 | 100 |
| Area TG Ventral (Left) | 128 | -33 | 6 | -45 | -0.0091185 | 69 |

| **Canlab 2024 combined atlas label** | **Cluster size (k)** | **Max ab coefficient** | **MNI coordinates (mm)** | | | **Percentage covered by label** |
| --- | --- | --- | --- | --- | --- | --- |
| | | | **X** | **Y** | **Z** | |
| Adjusted for scanner | | | | | | |
| Area a24 (Left) | 696 | -7 | 42 | -1 | -0.015749 | 89 |
| Area a24 (Right) | 304 | 4 | 40 | 2 | -0.014448 | 87 |
| Area anterior 10p (Left) | 168 | -31 | 64 | -5 | -0.0076849 | 71 |
| Area anterior 47r (Right) | 64 | 34 | 64 | -1 | -0.0072638 | 100 |
| Area posterior 10p (Right) | 8 | 20 | 68 | 6 | -0.0063429 | 100 |
| Area ventral 23 a+b (Left) | 8 | -3 | -55 | 10 | -0.0068085 | 100 |
| Left hippocampal subiculum | 16 | -15 | -7 | -27 | -0.0065628 | 100 |
| Medial Area 7A (Right) | 24 | 6 | -65 | 66 | -0.0070681 | 100 |
| Medial Area 7P (Right) | 8 | 6 | -69 | 62 | -0.0065481 | 100 |
| Mediodorsal_medial_magnocellular-like_(right) | 3024 | 12 | -19 | 10 | -0.01152 | 20 |
| Midbrain left caudal | 8 | -11 | -11 | -17 | -0.0064236 | 100 |
| Midbrain left caudal | 24 | -13 | -7 | -15 | -0.0064514 | 67 |
| Middle Insular Area (Right) | 312 | 38 | 12 | -3 | -0.0076285 | 59 |
| Parieto-Occipital Sulcus Area 2 (Left) | 8 | -1 | -73 | 48 | -0.0064609 | 100 |
| Perirhinal Ectorhinal Cortex (Left) | 168 | -31 | -11 | -33 | -0.0090591 | 76 |
| Polar 10p (Right) | 16 | 4 | 58 | -27 | -0.0066065 | 100 |
| Pons left cudal dorsal | 6032 | -3 | -37 | -47 | -0.027339 | 12 |
| PreSubiculum (Left) | 16 | -15 | -35 | -15 | -0.0067324 | 100 |
| PreSubiculum (Left) | 8 | -11 | -39 | 2 | -0.0070112 | 100 |
| Pulvinar_medial_(medial_subdivision)_(left) | 88 | -7 | -31 | 4 | -0.0072609 | 82 |
| Region 1 from SUIT_Cerebellum_MNI152NLin2009cAsym | 1336 | -3 | -41 | -21 | -0.012037 | 34 |
| Region 1 from SUIT_Cerebellum_MNI152NLin2009cAsym | 16 | -3 | -53 | 4 | -0.007882 | 100 |
| Region 10 from SUIT_Cerebellum_MNI152NLin2009cAsym | 128 | 42 | -79 | -35 | -0.0073133 | 100 |
| Region 10 from SUIT_Cerebellum_MNI152NLin2009cAsym | 16 | 44 | -77 | -27 | -0.0067364 | 100 |

| **Canlab 2024 combined atlas label** | **Cluster size (k)** | **Max ab coefficient** | **MNI coordinates (mm)** | | | **Percentage covered by label** |
|---|---|---|---|---|---|---|
| | | | **X** | **Y** | **Z** | |
| Adjusted for scanner | | | | | | |
| Region 11 from SUIT_Cerebellum_MNI152NLin2009cAsym | 24 | -11 | -85 | -37 | -0.0068068 | 100 |
| Region 13 from SUIT_Cerebellum_MNI152NLin2009cAsym | 40 | 8 | -85 | -25 | -0.0069977 | 60 |
| Region 26 from SUIT_Cerebellum_MNI152NLin2009cAsym | 8 | -17 | -35 | -47 | -0.0066098 | 100 |
| Region 8 from SUIT_Cerebellum_MNI152NLin2009cAsym | 112 | -43 | -73 | -39 | -0.007327 | 64 |
| Region 8 from SUIT_Cerebellum_MNI152NLin2009cAsym | 32 | -43 | -57 | -45 | -0.0071108 | 50 |
| RetroSplenial Complex (Left) | 72 | -7 | -49 | 6 | -0.0081713 | 89 |
| insula_posteriorr Area 2 (Right) | 32 | 38 | -7 | 10 | -0.0065793 | 75 |
| posterior OFC Complex (Left) | 48 | -19 | 10 | -25 | -0.0085287 | 100 |
| primary motor cortex (Right) | 56 | 10 | -21 | 80 | -0.0077304 | 100 |
| Adjusted for scanner, BMI, and physical activity | | | | | | |
| PDM1 positive weights | | | | | | |
| Area 9 Middle (Left) | 24 | -3 | 54 | 24 | 0.0073273 | 100 |
| Area 9 anterior (Right) | 32 | 22 | 68 | 16 | 0.00733 | 100 |
| Area TG Ventral (Left) | 16 | -41 | 4 | -45 | 0.0068038 | 100 |
| Area TG Ventral (Left) | 272 | -29 | 8 | -45 | 0.010805 | 59 |
| Area TG Ventral (Right) | 136 | 24 | 6 | -45 | 0.0085459 | 100 |
| Area TG Ventral (Right) | 136 | 40 | -5 | -45 | 0.0082221 | 100 |
| Area a24 (Left) | 280 | -5 | 34 | -9 | 0.010875 | 63 |
| Area a24 (Right) | 160 | 4 | 34 | -5 | 0.0095405 | 95 |
| Entorhinal Cortex (Left) | 56 | -21 | -9 | -33 | 0.0075972 | 100 |
| Left pontine reticular nucleus. oral and caudal parts (pontis oralis and caudalis) | 48 | -3 | -41 | -47 | 0.0078856 | 33 |
| Medulla left | 696 | -3 | -37 | -61 | 0.027311 | 62 |

| **Canlab 2024 combined atlas label** | **Cluster size (k)** | **Max ab coefficient** | **MNI coordinates (mm)** | | | **Percentage covered by label** |
|---|---|---|---|---|---|---|
| | | | **X** | **Y** | **Z** | |
| Adjusted for scanner | | | | | | |
| Orbital Frontal Complex (Left) | 72 | -11 | 44 | -25 | 0.0086794 | 100 |
| Orbital Frontal Complex (Left) | 8 | -13 | 38 | -19 | 0.0069292 | 100 |
| Orbital Frontal Complex (Right) | 136 | 10 | 50 | -25 | 0.0095041 | 88 |
| Perirhinal Ectorhinal Cortex (Left) | 1720 | -35 | -7 | -39 | 0.021877 | 71 |
| Pons left ventral | 568 | -15 | -27 | -33 | 0.015423 | 41 |
| Pons right caudal dorsal | 48 | 4 | -33 | -29 | 0.00755 | 50 |
| Pons right caudal ventral | 624 | -1 | -29 | -45 | 0.011315 | 40 |
| Pons right rostral ventral | 64 | 18 | -27 | -33 | 0.0077063 | 100 |
| Primary visual cortex (Right) | 24 | 14 | -101 | 2 | 0.00698 | 100 |
| Pulvinar_medial_(medial_subdivision)_(right) | 16 | 6 | -25 | 10 | 0.0069969 | 100 |
| Pulvinar_medial_(medial_subdivision)_(right) | 8 | 4 | -19 | 12 | 0.0067476 | 100 |
| Region 11 from SUIT_Cerebellum_MNI152NLin2009cAsym | 496 | -37 | -73 | -49 | 0.010633 | 100 |
| Region 11 from SUIT_Cerebellum_MNI152NLin2009cAsym | 200 | -47 | -49 | -45 | 0.0082809 | 68 |
| Region 19 from SUIT_Cerebellum_MNI152NLin2009cAsym | 224 | 34 | -45 | -49 | 0.008903 | 75 |
| Region 28 from SUIT_Cerebellum_MNI152NLin2009cAsym | 48 | 24 | -37 | -43 | 0.0094732 | 100 |
| Region 3 from SUIT_Cerebellum_MNI152NLin2009cAsym | 256 | -27 | -35 | -35 | 0.0087627 | 84 |
| Region 3 from SUIT_Cerebellum_MNI152NLin2009cAsym | 16 | -9 | -55 | -11 | 0.0074375 | 100 |
| Region 45 from tian_3t_fmriprep20 | 112 | -17 | 24 | 4 | 0.0083782 | 100 |
| fourth visual area (Right) | 248 | 32 | -91 | 22 | 0.0090122 | 90 |
| second visual area (Right) | 8 | 10 | -87 | -17 | 0.0076439 | 100 |
| PDM1 negative weights | | | | | | |
| Amygdala central nucleus | 8 | -15 | -3 | -19 | -0.0069644 | 100 |
| Amygdala central nucleus | 8 | -19 | -3 | -17 | -0.0067837 | 100 |
| Area 10v (Left) | 9768 | -3 | 58 | -15 | -0.031344 | 24 |

| **Canlab 2024 combined atlas label** | **Cluster size (k)** | **Max ab coefficient** | **MNI coordinates (mm)** | | | **Percentage covered by label** |
| --- | --- | --- | --- | --- | --- | --- |
| | | | **X** | **Y** | **Z** | |
| Adjusted for scanner | | | | | | |
| Area 88 Lateral (Left) | 8 | -7 | 42 | 56 | -0.007206 | 100 |
| Area OP4/PV (Right) | 152 | 58 | -19 | 14 | -0.0085494 | 37 |
| Area STGa (Left) | 40 | -59 | 10 | -9 | -0.0071121 | 60 |
| Area TA2 (Right) | 8 | 48 | -9 | -3 | -0.0068195 | 100 |
| Area a24 (Right) | 16 | 2 | 40 | -1 | -0.0074477 | 100 |
| Left inferior olivary nucleus | 96 | -11 | -35 | -47 | -0.0091337 | 50 |
| Left laterodorsal tegmental nucleus - central gray of the rhomboencephalon | 8 | -3 | -43 | -35 | -0.0070157 | 100 |
| Midbrain right caudal dorsal | 80 | 16 | -29 | -21 | -0.010492 | 80 |
| Nucleus Accumbens. putative shell (left) | 144 | -5 | 4 | -13 | -0.0090457 | 56 |
| Pons left rostral dorsal | 240 | -7 | -49 | -37 | -0.010411 | 33 |
| Pons left ventral | 136 | -1 | -19 | -43 | -0.010948 | 53 |
| Pons left ventral | 696 | -5 | -15 | -27 | -0.012024 | 62 |
| Pons right caudal dorsal | 136 | 10 | -45 | -37 | -0.0083819 | 76 |
| PreSubiculum (Left) | 56 | -19 | -33 | -19 | -0.007543 | 57 |
| PreSubiculum (Left) | 8 | -11 | -39 | -7 | -0.0080047 | 100 |
| Region 1 from SUIT_Cerebellum_MNI152NLin2009cAsym | 120 | -7 | -43 | -11 | -0.011892 | 100 |
| Region 14 from tian_3t_fmriprep20 | 48 | 26 | 10 | -1 | -0.0072843 | 83 |
| Region 2 from SUIT_Cerebellum_MNI152NLin2009cAsym | 32 | 18 | -33 | -23 | -0.0087093 | 100 |
| Region 2 from SUIT_Cerebellum_MNI152NLin2009cAsym | 8 | 6 | -51 | -1 | -0.0067401 | 100 |
| Region 22 from SUIT_Cerebellum_MNI152NLin2009cAsym | 40 | 12 | -53 | -63 | -0.0075388 | 100 |
| Region 23 from SUIT_Cerebellum_MNI152NLin2009cAsym | 184 | -3 | -55 | -61 | -0.011569 | 65 |
| Region 3 from SUIT_Cerebellum_MNI152NLin2009cAsym | 48 | -21 | -45 | -27 | -0.0074379 | 100 |
| RetroSplenial Complex (Right) | 8 | 8 | -49 | 4 | -0.0067677 | 100 |

| **Canlab 2024 combined atlas label** | **Cluster size (k)** | **Max ab coefficient** | **MNI coordinates (mm)** | | | **Percentage covered by label** |
|---|---|---|---|---|---|---|
| | | | **X** | **Y** | **Z** | |
| Adjusted for scanner | | | | | | |
| Right inferior colliculus | 648 | 4 | -37 | -9 | -0.012421 | 26 |
| PDM2 positive weights | | | | | | |
| Anteroventral_(left) | 8 | -5 | -3 | 12 | 0.0072791 | 100 |
| Anteroventral_(right) | 8 | 4 | -5 | -3 | 0.0068798 | 100 |
| Area 10v (Left) | 1144 | -7 | 64 | -11 | 0.018952 | 87 |
| Area 10v (Right) | 1320 | 6 | 64 | -13 | 0.018979 | 85 |
| Area STGa (Left) | 24 | -59 | 12 | -11 | 0.0070992 | 100 |
| Area TG Ventral (Left) | 96 | -29 | 2 | -47 | 0.007928 | 100 |
| Area TG Ventral (Right) | 32 | 24 | 2 | -47 | 0.0069917 | 100 |
| Area a24 (Right) | 8 | 6 | 32 | -3 | 0.0067973 | 100 |
| Area s32 (Right) | 48 | 8 | 30 | -13 | 0.007433 | 100 |
| Fusiform Face Complex (Left) | 488 | -45 | -73 | -17 | 0.0091143 | 82 |
| Medulla right | 3024 | -1 | -45 | -65 | 0.028422 | 24 |
| Midbrain left caudal | 40 | -17 | -15 | -15 | 0.007428 | 80 |
| Orbital Frontal Complex (Left) | 3176 | -5 | 42 | -23 | 0.02134 | 37 |
| Orbital Frontal Complex (Right) | 104 | 14 | 34 | -19 | 0.0076864 | 92 |
| Perirhinal Ectorhinal Cortex (Left) | 384 | -35 | -9 | -43 | 0.01398 | 75 |
| Pons left ventral | 2784 | -15 | -23 | -31 | 0.015536 | 30 |
| Primary visual cortex (Right) | 48 | 18 | -93 | -13 | 0.0071819 | 83 |
| Primary visual cortex (Right) | 24 | 4 | -91 | -7 | 0.0068061 | 100 |
| Region 11 from SUIT_Cerebellum_MNI152NLin2009cAsym | 96 | -3 | -77 | -37 | 0.0077778 | 33 |
| Region 14 from SUIT_Cerebellum_MNI152NLin2009cAsym | 384 | -39 | -67 | -55 | 0.0097901 | 56 |
| Region 27 from SUIT_Cerebellum_MNI152NLin2009cAsym | 608 | -3 | -49 | -35 | 0.018433 | 46 |
| Region 3 from SUIT_Cerebellum_MNI152NLin2009cAsym | 32 | -1 | -61 | -1 | 0.0074433 | 50 |

| **Canlab 2024 combined atlas label** | **Cluster size (k)** | **Max ab coefficient** | **MNI coordinates (mm)** | | | **Percentage covered by label** |
| --- | --- | --- | --- | --- | --- | --- |
| | | | **X** | **Y** | **Z** | |
| Adjusted for scanner | | | | | | |
| Region 6 from SUIT_Cerebellum_MNI152NLin2009cAsym | 8 | -1 | -65 | -27 | 0.0068112 | 100 |
| Region 6 from SUIT_Cerebellum_MNI152NLin2009cAsym | 32 | -1 | -71 | -11 | 0.0075081 | 75 |
| Ventral_anterior_(left) | 128 | -5 | -5 | -1 | 0.0095126 | 50 |
| Ventral_anterior_(right) | 8 | 8 | -5 | -3 | 0.0066307 | 100 |
| second visual area (Left) | 1248 | -15 | -93 | -13 | 0.011257 | 49 |
| PDM2 negative weights | | | | | | |
| Amygdala central nucleus | 8 | 16 | -9 | -15 | -0.0067841 | 100 |
| Anterior Ventral Insular Area (Left) | 128 | -27 | 28 | -3 | -0.010053 | 100 |
| Area 10d (Left) | 32 | -5 | 58 | 4 | -0.0074928 | 100 |
| Area 10r (Left) | 8 | -3 | 58 | -3 | -0.0069387 | 100 |
| Area 10v (Left) | 56 | -5 | 56 | -27 | -0.0086938 | 100 |
| Area 11l (Left) | 16 | -21 | 50 | -21 | -0.0073027 | 100 |
| Area 13l (Left) | 120 | -25 | 36 | -19 | -0.0092649 | 100 |
| Area 88 Lateral (Right) | 8 | 4 | 44 | 54 | -0.0067103 | 100 |
| Area 88 Lateral (Right) | 8 | 4 | 34 | 60 | -0.0068513 | 100 |
| Area 9 Middle (Right) | 552 | 10 | 54 | 6 | -0.010288 | 59 |
| Area Frontal Opercular 5 (Right) | 72 | 34 | 32 | 4 | -0.0074269 | 100 |
| Area TG Ventral (Left) | 576 | -39 | 2 | -45 | -0.012548 | 88 |
| Area a24 (Left) | 1400 | -7 | 44 | -3 | -0.018844 | 65 |
| Area a24 (Right) | 944 | 6 | 44 | -3 | -0.018017 | 63 |
| Area anterior 10p (Left) | 16 | -33 | 64 | -5 | -0.0069545 | 100 |
| Area posterior 24 (Left) | 64 | -3 | 34 | 18 | -0.0070691 | 100 |
| Insular Granular Complex (Right) | 8 | 38 | -7 | 12 | -0.0068006 | 100 |
| Mediodorsal_medial_magnocellular-like_(right) | 256 | 6 | -21 | 8 | -0.0077555 | 53 |
| Midbrain right caudal dorsal | 40 | 10 | -35 | -15 | -0.0077597 | 40 |

| **Canlab 2024 combined atlas label** | **Cluster size (k)** | **Max ab coefficient** | **MNI coordinates (mm)** | | | **Percentage covered by label** |
|---|---|---|---|---|---|---|
| | | | **X** | **Y** | **Z** | |
| Adjusted for scanner | | | | | | |
| Parietal area F part m (Right) | 16 | 56 | -47 | 36 | -0.0067831 | 100 |
| Perirhinal Ectorhinal Cortex (Left) | 144 | -33 | -11 | -35 | -0.010336 | 94 |
| Polar 10p (Right) | 80 | 4 | 56 | -25 | -0.0090867 | 60 |
| Pons left caudal dorsal | 3392 | -3 | -33 | -49 | -0.022373 | 18 |
| PreSubiculum (Left) | 40 | -15 | -37 | -13 | -0.0080663 | 100 |
| Pulvinar_lateral_(right) | 680 | 20 | -25 | 10 | -0.0096573 | 34 |
| Pulvinar_medial_(medial_subdivision)_(right) | 8 | 10 | -33 | 6 | -0.0066484 | 100 |
| Region 1 from SUIT_Cerebellum_MNI152NLin2009cAsym | 928 | -3 | -41 | -19 | -0.013583 | 43 |
| Region 10 from SUIT_Cerebellum_MNI152NLin2009cAsym | 128 | 42 | -79 | -35 | -0.0076641 | 100 |
| Region 11 from SUIT_Cerebellum_MNI152NLin2009cAsym | 16 | -41 | -57 | -45 | -0.0066883 | 100 |
| Region 11 from SUIT_Cerebellum_MNI152NLin2009cAsym | 24 | -43 | -71 | -43 | -0.0073999 | 100 |

X. Y. Z correspond to peak voxel coordinates in Montreal Neurological Institute (MNI) space. The atlas label is defined as a reference region with the highest number of in-region voxels. The volume represents the contiguous regions in cubic mm. MaxZ represents the signed maximum voxel weight within each region.

**Supplemental Table 16. Results of the graph theoretical approach.**

| Variables | $p_{unc}$ | $q_{FDR}$ |
|---|---|---|
| Measurements global | | |
| Assortativity global | 0.16 | 0.64 |
| Char path length global | 0.85 | 0.85 |
| Clustering coefficient global | 0.40 | 0.80 |
| Efficiency global | 0.74 | 0.85 |
| Clustering coefficient local | | |
| pINS L | 0.64 | 0.92 |
| pINS R | 0.37 | 0.92 |
| Thalamus L | 0.57 | 0.92 |
| Thalamus R | 0.68 | 0.92 |
| SPL L | 0.26 | 0.92 |
| SPL R | 0.76 | 0.92 |
| IPL L | 0.85 | 0.92 |
| IPL R | 0.94 | 0.98 |
| GP L | 0.64 | 0.92 |
| GP R | 0.80 | 0.92 |
| Caudate L | 0.30 | 0.92 |
| Caudate R | 0.98 | 0.98 |
| aINS L | 0.29 | 0.92 |
| aINS R | 0.74 | 0.92 |
| dmPFC L | 0.96 | 0.98 |
| dmPFC R | 0.69 | 0.92 |
| dlPFC L | 0.85 | 0.92 |
| dlPFC R | 0.39 | 0.92 |
| S1 L | 0.59 | 0.92 |
| S1 R | 0.67 | 0.92 |
| TPOJ L | 0.21 | 0.92 |
| TPOJ R | 0.13 | 0.92 |
| Auditory association cortex L | 0.060 | 0.92 |
| Auditory association cortex R | 0.38 | 0.92 |
| Middle temporal gyrus L | 0.85 | 0.92 |
| Middle temporal gyrus R | 0.20 | 0.92 |
| Somatomotor paracentral cortex L | 0.21 | 0.92 |
| Somatomotor paracentral cortex R | 0.69 | 0.92 |
| aMCC L | 0.43 | 0.92 |
| aMCC R | 0.30 | 0.92 |
| M1 L | 0.050 | 0.92 |
| M1 R | 0.77 | 0.92 |
| Premotor cortex L | 0.68 | 0.92 |
| Premotor cortex R | 0.37 | 0.92 |
| PCC/Precuneus L | 0.41 | 0.92 |
| PCC/Precuneus R | 0.71 | 0.92 |
| FP L | 0.41 | 0.92 |
| FP R | 0.61 | 0.92 |
| Efficiency local | | |

| **Variables** | $\mathbf{p_{unc}}$ | $\mathbf{q_{FDR}}$ |
| --- | --- | --- |
| aINS L | 0.63 | 0.96 |
| aINS R | 0.86 | 0.97 |
| aMCC L | 0.81 | 0.97 |
| aMCC R | 0.55 | 0.96 |
| Auditory association cortex L | 0.18 | 0.96 |
| Auditory association cortex R | 0.51 | 0.96 |
| Caudate L | 0.60 | 0.96 |
| Caudate R | 0.36 | 0.96 |
| dlPFC L | 0.58 | 0.96 |
| dlPFC R | 0.22 | 0.96 |
| dmPFC L | 0.99 | 0.99 |
| dmPFC R | 0.67 | 0.96 |
| FP L | 0.35 | 0.96 |
| FP R | 0.86 | 0.97 |
| GP L | 0.88 | 0.97 |
| GP R | 0.35 | 0.96 |
| IPL L | 0.25 | 0.96 |
| IPL R | 0.90 | 0.97 |
| Middle temporal gyrus L | 0.98 | 0.99 |
| Middle temporal gyrus R | 0.25 | 0.96 |
| PCC/Precuneus L | 0.62 | 0.96 |
| PCC/Precuneus R | 0.97 | 0.99 |
| pINS L | 0.29 | 0.96 |
| pINS R | 0.50 | 0.96 |
| Premotor cortex L | 0.82 | 0.97 |
| Premotor cortex R | 0.10 | 0.96 |
| M1 L | 0.39 | 0.96 |
| M1 R | 0.70 | 0.96 |
| S1 L | 0.45 | 0.96 |
| S1 R | 0.33 | 0.96 |
| Somatomotor paracentral cortex L | 0.49 | 0.96 |
| Somatomotor paracentral cortex R | 0.60 | 0.96 |
| SPL L | 0.50 | 0.96 |
| SPL R | 0.55 | 0.96 |
| TPOJ L | 0.58 | 0.96 |
| TPOJ R | 0.70 | 0.96 |
| Thalamus L | 0.71 | 0.96 |
| Thalamus R | 0.75 | 0.97 |
| Betweenness | | |
| aINS L | 0.88 | 0.99 |
| aINS R | 0.50 | 0.86 |
| aMCC L | 0.032 | 0.61 |
| aMCC R | 0.11 | 0.83 |
| Auditory association cortex L | 0.41 | 0.86 |
| Auditory association cortex R | 0.61 | 0.86 |
| Caudate L | 0.22 | 0.83 |
| Caudate R | 0.026 | 0.61 |

| **Variables** | $\mathbf{p_{unc}}$ | $\mathbf{q_{FDR}}$ |
| --- | --- | --- |
| dlPFC L | 0.93 | 0.99 |
| dlPFC R | 0.90 | 0.99 |
| dmPFC L | 0.96 | 0.99 |
| dmPFC R | 0.60 | 0.86 |
| FP L | 0.53 | 0.86 |
| FP R | 0.68 | 0.92 |
| GP L | 0.76 | 0.96 |
| GP R | 0.083 | 0.79 |
| IPL L | 0.21 | 0.83 |
| IPL R | 0.29 | 0.83 |
| Middle temporal gyrus L | 0.16 | 0.83 |
| Middle temporal gyrus R | 0.21 | 0.83 |
| PCC/Precuneus L | 0.32 | 0.83 |
| PCC/Precuneus R | 0.98 | 0.99 |
| pINS L | 0.52 | 0.86 |
| pINS R | 0.99 | 0.99 |
| Premotor cortex L | 0.38 | 0.85 |
| Premotor cortex R | 0.27 | 0.83 |
| M1 L | 0.60 | 0.86 |
| M1 R | 0.58 | 0.86 |
| S1 L | 0.32 | 0.83 |
| S1 R | 0.98 | 0.99 |
| Somatomotor paracentral cortex L | 0.34 | 0.83 |
| Somatomotor paracentral cortex R | 0.54 | 0.86 |
| SPL L | 0.49 | 0.86 |
| SPL R | 0.35 | 0.83 |
| TPOJ L | 0.72 | 0.94 |
| TPOJ R | 0.33 | 0.83 |
| Thalamus L | 0.98 | 0.99 |
| Thalamus R | 0.052 | 0.66 |
| Char path length nodal | | |
| aINS L | 0.65 | 0.95 |
| aINS R | 0.37 | 0.95 |
| aMCC L | 0.92 | 0.97 |
| aMCC R | 0.33 | 0.95 |
| Auditory association cortex L | 0.62 | 0.95 |
| Auditory association cortex R | 0.72 | 0.95 |
| Caudate L | 0.62 | 0.95 |
| Caudate R | 0.49 | 0.95 |
| dlPFC L | 0.75 | 0.95 |
| dlPFC R | 0.91 | 0.97 |
| dmPFC L | 0.65 | 0.95 |
| dmPFC R | 0.84 | 0.97 |
| FP L | 0.79 | 0.95 |
| FP R | 0.80 | 0.95 |
| GP L | 0.80 | 0.95 |
| GP R | 0.44 | 0.95 |

| **Variables** | $\mathbf{p_{unc}}$ | $\mathbf{q_{FDR}}$ |
|---|---|---|
| IPL L | 0.53 | 0.95 |
| IPL R | 0.99 | 0.99 |
| Middle temporal gyrus L | 0.44 | 0.95 |
| Middle temporal gyrus R | 0.44 | 0.95 |
| PCC/Precuneus L | 0.25 | 0.95 |
| PCC/Precuneus R | 0.47 | 0.95 |
| pINS L | 0.91 | 0.97 |
| pINS R | 0.69 | 0.95 |
| Premotor cortex L | 0.31 | 0.95 |
| Premotor cortex R | 0.60 | 0.95 |
| M1 L | 0.73 | 0.95 |
| M1 R | 0.62 | 0.95 |
| S1 L | 0.64 | 0.95 |
| S1 R | 0.97 | 0.99 |
| Somatomotor paracentral cortex L | 0.48 | 0.95 |
| Somatomotor paracentral cortex R | 0.73 | 0.95 |
| SPL L | 0.47 | 0.95 |
| SPL R | 0.63 | 0.95 |
| TPOJ L | 0.21 | 0.95 |
| TPOJ R | 0.40 | 0.95 |
| Thalamus L | 0.46 | 0.95 |
| Thalamus R | 0.23 | 0.95 |

Group differences in the graph measures were evaluated with MANOVAs (with group as independent factor and density as repeated factor) corrected for multiple comparisons with Storey's positive FDR. aINS= anterior insula, aMCC= anterior mid-cingulate cortex, auditory association cortex, caudate, dlPFC= dorsal lateral prefrontal cortex, dmPFC= dorsal medial prefrontal cortex, FP= frontal pole, GP=globus pallidus, IPL= inferior parietal lobe, M1= primary motor cortex, PCC = posterior cingulate cortex, pINS= posterior insula, precuneus, premotor cortex, somatomotor paracentral cortex, SPL= superior parietal lobe, S1= primary somatosensory cortex, thalamus, TPOJ= temporal parietal occipital junction

**Supplemental Table 17. Group differences in total distribution volume ($V_T$), to index neuroinflammation, and $K_1$, the plasma-to-brain tracer influx parameter derived from the kinetic model.**

| **ROIs** | Adjusted for TSPO binding affinity | | | | | Adjusted for TSPO binding affinity and BMI | | | | |
|---|---|---|---|---|---|---|---|---|---|---|
| | **Statistics** | $\mathbf{p_{unc}}$ | $\mathbf{q_{FDR}}$ | **Effect size ($\eta p^2$)** | **Bayesian statistics (Bayes Factor 10)** | **Statistics** | $\mathbf{p_{unc}}$ | $\mathbf{q_{FDR}}$ | **Effect size ($\eta p^2$)** | **Bayesian statistics (Bayes Factor 10)** |
| $V_T$ ROI | | | | | | | | | | |
| Whole model | F(14,35)=1.82 | 0.076 | | 0.42 | | F(14,34)=1.73 | 0.094 | | 0.42 | |
| pINS L | F(1,48)=9.75 | 0.003 | **0.039** | 0.17 | 10.59 | F(1,47)=9.64 | 0.003 | **0.042** | 0.17 | 10.40 |
| pINS R | F(1,48)=7.11 | 0.010 | 0.068 | 0.13 | 4.30 | F(1,47)=6.02 | 0.018 | 0.12 | 0.11 | 3.97 |
| Tha L | F(1,48)=0.0 | 0.97 | 0.97 | <0.0001 | 0.28 | F(1,47)=0.10 | 0.76 | 0.83 | 0.002 | 0.30 |
| Tha R | F(1,48)=0.67 | 0.42 | 0.60 | 0.014 | 0.35 | F(1,47)=0.09 | 0.77 | 0.83 | 0.002 | 0.37 |
| Hipp L | F(1,48)=3.70 | 0.060 | 0.21 | 0.072 | 1.15 | F(1,47)=3.31 | 0.075 | 0.24 | 0.066 | 1.18 |
| Hipp R | F(1,48)=0.06 | 0.80 | 0.84 | 0.001 | 0.29 | F(1,47)=0.02 | 0.89 | 0.89 | 0.0004 | 0.32 |
| aINS L | F(1,48)=3.32 | 0.075 | 0.21 | 0.065 | 0.95 | F(1,47)=3.78 | 0.058 | 0.24 | 0.075 | 1.00 |
| aINS R | F(1,48)=2.00 | 0.16 | 0.35 | 0.040 | 0.60 | F(1,47)=2.12 | 0.15 | 0.39 | 0.043 | 0.62 |
| S1 L | F(1,48)=0.32 | 0.57 | 0.68 | 0.007 | 0.34 | F(1,47)=0.01 | 0.94 | 0.94 | 0.0001 | 0.36 |
| S1 R | F(1,48)=0.83 | 0.37 | 0.60 | 0.017 | 0.43 | F(1,47)=0.20 | 0.66 | 0.83 | 0.004 | 0.45 |
| aMCC L | F(1,48)=0.35 | 0.56 | 0.68 | 0.007 | 0.31 | F(1,47)=0.52 | 0.47 | 0.78 | 0.011 | 0.34 |
| aMCC R | F(1,48)=0.74 | 0.40 | 0.60 | 0.015 | 0.36 | F(1,47)=0.51 | 0.48 | 0.78 | 0.011 | 0.38 |
| sgACC L | F(1,48)=3.18 | 0.081 | 0.21 | 0.062 | 0.94 | F(1,47)=1.15 | 0.29 | 0.62 | 0.024 | 0.96 |
| sgACC R | F(1,48)=0.04 | 0.84 | 0.84 | 0.0008 | 0.29 | F(1,47)=0.17 | 0.68 | 0.83 | 0.004 | 0.31 |
| $K_1$ ROI | | | | | | | | | | |
| Whole model | F(14,35)=2.84 | **0.006** | | 0.53 | | F(14,34)=3.10 | **0.004** | | 0.56 | |
| pINS L | F(1,48)=12.82 | 0.0008 | **0.0008** | 0.21 | 29.20 | F(1,47)=11.28 | 0.002 | **0.002** | 0.19 | 25.12 |
| pINS R | F(1,48)=11.69 | 0.001 | **0.001** | 0.20 | 16.83 | F(1,47)=10.59 | 0.002 | **0.002** | 0.18 | 14.80 |
| Tha L | F(1,48)=5.65 | 0.022 | **0.022** | 0.11 | 2.14 | F(1,47)=4.56 | 0.038 | **0.038** | 0.088 | 2.08 |
| Tha R | F(1,48)=5.38 | 0.025 | **0.025** | 0.10 | 2.22 | F(1,47)=3.10 | 0.085 | 0.085 | 0.062 | 2.08 |
| Hipp L | F(1,48)=14.94 | 0.0003 | **0.0003** | 0.24 | 60.37 | F(1,47)=12.50 | 0.001 | **0.001** | 0.21 | 50.82 |
| Hipp R | F(1,48)=14.05 | 0.0005 | **0.0005** | 0.23 | 37.16 | F(1,47)=11.37 | 0.002 | **0.002** | 0.20 | 32.78 |

| **ROIs** | Adjusted for TSPO binding affinity | | | | | Adjusted for TSPO binding affinity and BMI | | | | |
|---|---|---|---|---|---|---|---|---|---|---|
| | **Statistics** | $\mathbf{p_{unc}}$ | $\mathbf{q_{FDR}}$ | **Effect size ($\eta p^2$)** | **Bayesian statistics (Bayes Factor 10)** | **Statistics** | $\mathbf{p_{unc}}$ | $\mathbf{q_{FDR}}$ | **Effect size ($\eta p^2$)** | **Bayesian statistics (Bayes Factor 10)** |
| $V_T$ ROI | | | | | | | | | | |
| aINS L | $F(1,48)=6.21$ | 0.016 | **0.016** | 0.12 | 2.46 | $F(1,47)=7.51$ | 0.009 | **0.009** | 0.14 | 2.42 |
| aINS R | $F(1,48)=4.36$ | 0.042 | **0.042** | 0.083 | 1.34 | $F(1,47)=4.09$ | 0.049 | **0.049** | 0.080 | 1.33 |
| S1 L | $F(1,48)=4.75$ | 0.034 | **0.034** | 0.09 | 1.53 | $F(1,47)=3.60$ | 0.064 | 0.064 | 0.071 | 1.60 |
| S1 R | $F(1,48)=7.09$ | 0.011 | **0.011** | 0.13 | 3.72 | $F(1,47)=5.46$ | 0.024 | **0.024** | 0.10 | 3.50 |
| aMCC L | $F(1,48)=10.11$ | 0.003 | **0.003** | 0.17 | 11.16 | $F(1,47)=8.09$ | 0.007 | **0.007** | 0.15 | 10.39 |
| aMCC R | $F(1,48)=12.28$ | 0.001 | **0.001** | 0.20 | 23.10 | $F(1,47)=12.36$ | 0.001 | **0.001** | 0.21 | 19.68 |
| sgACC L | $F(1,48)=4.71$ | 0.035 | **0.035** | 0.089 | 1.51 | $F(1,47)=4.02$ | 0.051 | **0.051** | 0.079 | 1.43 |
| sgACC R | $F(1,48)=3.44$ | 0.070 | 0.070 | 0.067 | 0.95 | $F(1,47)=2.66$ | 0.11 | 0.11 | 0.054 | 0.94 |

Group differences were evaluated with frequentist MANOVA and follow-up ANOVAs, and Bayesian ANOVAs, adjusted for TSPO binding affinity, without and with additional adjustment for BMI. Models were not adjusted for physical activity, as these data were not available for the 19 historical healthy participants. Frequentist results were corrected for multiple comparisons with Storey's positive FDR. aINS= anterior insula, aMCC= anterior midcingulate cortex, Hipp= hippocampus, pINS= posterior insula, sgACC= subgenual anterior cingulate cortex, S1= primary somatosensory cortex, Tha= thalamus

**Supplemental Table 18. Variable Importance in Prediction (VIP) scores, model weights, and loadings from three Partial Least Squares-Discriminant Analysis (PLS-DA) models for the regions of interest (ROIs): one for total distribution volume ($V_T$) adjusted for translocator protein (TSPO) binding affinity, one for $K_1$ adjusted for TSPO binding affinity, and one for $K_1$ adjusted for TSPO binding affinity and BMI.**

| **Variables** | Adjusted for TSPO binding affinity | | | | | | | Adjusted for TSPO binding affinity and BMI | | | | | | |
|---|---|---|---|---|---|---|---|---|---|---|---|---|---|---|
| | VT ROI | | | | | | | | | | | | | |
| **X variable** | **VIP coefficient** | **X loadings LV1** | **X loadings LV2** | **X loadings LV3** | **Mean weight** | **Standardized weights (stability Z)** | **Sign stability** | | | | | | | |
| aMCC_L | 0.73 | -4.88 | 3.53 | -0.34 | 0.068 | 1.33 | 0.88 | | | | | | | |
| aMCC_R | 0.38 | -3.83 | 1.92 | -1.22 | 0.013 | 0.30 | 0.64 | | | | | | | |
| sgACC_L | 0.62 | -5.23 | 0.77 | 0.27 | -0.025 | -0.59 | 0.75 | | | | | | | |
| sgACC_R | 0.47 | -1.32 | 1.77 | -1.66 | 0.061 | 1.24 | 0.89 | | | | | | | |
| pINS_L | 1.71 | -5.90 | -0.88 | -1.03 | -0.19 | -2.51 | 1.00 | | | | | | | |
| pINS_R | 1.65 | -5.50 | 0.85 | -2.18 | -0.18 | -2.21 | 1.00 | | | | | | | |
| Tha_L | 1.18 | -4.00 | 3.15 | 2.47 | 0.13 | 2.00 | 0.95 | | | | | | | |
| Tha_R | 1.28 | -6.14 | 1.37 | 1.39 | 0.13 | 1.37 | 0.91 | | | | | | | |
| Hipp_L | 0.89 | -5.54 | 0.46 | -0.44 | -0.078 | -1.94 | 0.99 | | | | | | | |
| Hipp_R | 0.98 | -1.60 | 4.59 | -1.24 | 0.086 | 1.59 | 0.93 | | | | | | | |
| aINS_L | 0.72 | -5.91 | 1.19 | -0.21 | -0.051 | -1.02 | 0.87 | | | | | | | |
| aINS_R | 0.41 | -3.65 | 1.84 | -1.91 | -0.022 | -0.44 | 0.69 | | | | | | | |
| S1_L | 1.01 | 1.80 | 2.91 | -5.05 | -0.006 | -0.12 | 0.50 | | | | | | | |
| S1_R | 0.76 | 2.11 | 2.49 | -4.86 | 0.069 | 1.82 | 0.99 | | | | | | | |
| | K1 ROI | | | | | | | | | | | | | |
| **X variable** | **VIP coefficient** | **X loadings LV1** | **X loadings LV2** | **X loadings LV3** | **Mean weight** | **Standardized weights (stability Z)** | **Sign stability** | **VIP coefficient** | **X loadings LV1** | **X loadings LV2** | **X loadings LV3** | **Mean weight** | **Standardized weights (stability Z)** | **Sign stability** |
| pINS_L | 1.07 | -6.63 | -0.98 | -0.20 | -0.18 | -2.05 | 1.00 | 1.07 | -6.62 | -1.09 | -0.15 | -1.74 | 1.00 | -0.06 |

| **Variables** | Adjusted for TSPO binding affinity | | | | | | | Adjusted for TSPO binding affinity and BMI | | | | | | |
|---|---|---|---|---|---|---|---|---|---|---|---|---|---|---|
| | VT ROI | | | | | | | | | | | | | |
| **X variable** | **VIP coefficient** | **X loadings LV1** | **X loadings LV2** | **X loadings LV3** | **Mean weight** | **Standardized weights (stability Z)** | **Sign stability** | | | | | | | |
| pINS_R | 0.94 | -6.69 | -1.28 | 0.44 | -0.11 | -1.49 | 0.96 | 0.96 | -6.68 | -1.32 | -0.095 | -1.32 | 0.97 | 0.62 |
| Tha_L | 1.05 | -6.35 | 0.25 | 1.43 | 0.13 | 1.34 | 0.84 | 0.99 | -6.33 | 0.48 | 0.11 | 1.24 | 0.76 | 1.23 |
| Tha_R | 0.98 | -6.47 | -0.09 | 0.89 | 0.12 | 1.09 | 0.77 | 1.14 | -6.46 | 0.50 | 0.16 | 1.33 | 0.76 | 0.90 |
| Hipp_L | 1.25 | -6.56 | -1.23 | 0.34 | -0.24 | -2.02 | 1.00 | 1.23 | -6.55 | -1.16 | -0.22 | -1.51 | 1.00 | 0.50 |
| Hipp_R | 1.11 | -6.29 | -2.01 | 1.57 | -0.11 | -1.42 | 0.95 | 1.09 | -6.28 | -1.85 | -0.068 | -1.08 | 0.92 | 1.92 |
| aINS_L | 0.59 | -6.57 | 0.38 | -0.91 | 0.002 | 0.031 | 0.46 | 0.63 | -6.58 | 0.12 | -0.019 | -0.29 | 0.73 | -0.95 |
| aINS_R | 0.73 | -6.49 | 1.24 | -0.61 | 0.12 | 1.31 | 0.85 | 0.70 | -6.50 | 1.25 | 0.089 | 1.11 | 0.75 | -0.75 |
| S1_L | 1.24 | -6.35 | 1.98 | 0.46 | 0.22 | 1.81 | 0.87 | 1.10 | -6.40 | 1.66 | 0.17 | 1.36 | 0.77 | 0.27 |
| S1_R | 0.71 | -6.80 | 0.52 | 0.79 | 0.054 | 0.79 | 0.75 | 0.71 | -6.80 | 0.55 | 0.051 | 0.81 | 0.71 | 0.73 |
| aMCC_L | 1.17 | -6.59 | 0.61 | -1.45 | -0.17 | -1.52 | 0.99 | 1.11 | -6.59 | 0.51 | -0.13 | -1.37 | 1.00 | -1.44 |
| aMCC_R | 0.92 | -6.65 | 0.54 | -0.54 | -0.14 | -1.21 | 0.97 | 1.03 | -6.66 | 0.28 | -0.15 | -1.30 | 1.00 | -0.59 |
| sgACC_L | 1.03 | -5.59 | 1.43 | -2.66 | -0.063 | -0.82 | 0.84 | 1.10 | -5.59 | 1.35 | -0.059 | -0.84 | 0.87 | -2.90 |
| sgACC_R | 0.97 | -5.86 | 2.00 | 0.18 | 0.14 | 1.56 | 0.86 | 0.93 | -5.89 | 1.76 | 0.12 | 1.29 | 0.76 | 0.22 |

Models were not adjusted for physical activity, as these data were not available for the 19 historical healthy participants. VIP indicates variable importance in the final fitted model (higher = more important). X loadings are the loadings of each ROI on the latent variable (LV). Mean weights are the mean $\beta$ across outer cross-validation runs. Standardized weights (mean $\beta$/SD $\beta$) are the robustness of the effect across cross-validated runs. Sign stability is the proportion of runs with the same sign as the mean. The inner cross-validation loop selected three LVs in each model. Variance explained by each LV in X (ROI estimates) and Y (group membership). $V_T$ model. LV1 explained 39.4% of the variance in X and 13.6% in Y; LV2, 10.6% and 19.7%; LV3, 10.4% and 6.9%. $K_1$ model. LV1, 82.7% and 18.6%; LV2, 3% and 26.1%; LV3, 2.5% and 8.1%. $K_1$ model adjusted for TSPO binding affinity and BMI. LV1, 82.7% and 14.6%; LV2, 2.6% and 23.4%; LV3, 2.8% and 5.9%. aINS= anterior insula, aMCC= anterior midcingulate cortex, Hipp= hippocampus, pINS= posterior insula, sgACC= subgenual anterior cingulate cortex, S1= primary somatosensory cortex, Tha= thalamus

**Supplemental Table 19. Group differences in main and exploratory metabolites assessed with magnetic resonance spectroscopy (MRS).**

| Variables | Statistics | $P_{unc}$ | $q_{FDR}$ | Effect size ($\eta p^2$) | Bayesian statistics (Bayes factor 10) |
| --- | --- | --- | --- | --- | --- |
| MRS main metabolites | | | | | |
| MI | $F(1,130) = 0.14$ | 0.71 | 0.71 | 0.001 | 0.23 |
| tCho | $F(1,130) = 2.46$ | 0.12 | 0.24 | 0.019 | 0.55 |
| MRS exploratory metabolites | | | | | |
| Glx | $F(1,130) = 0.46$ | 0.50 | 0.50 | 0.004 | 0.24 |
| tNAA | $F(1,130) = 3.91$ | 0.05 | 0.05 | 0.029 | 1.01 |

Group differences were evaluated with frequentist and Bayesian ANOVAs adjusted for scanner type. Frequentist results were corrected for multiple comparisons using Storey's positive FDR. MI = Myo-inositol:water, tCho = total choline:water, Glx = glutamate/glutamine:water, tNAA = total N-acetylaspartate:water

**Supplemental Table 20. Associations between peripheral inflammatory and neuroinflammatory markers in ME/CFS (MRS: n = 87, TSPO-PET: n = 30) and healthy participants (MRS: n = 46).**

| **Variables** | Not adjusted for BMI and physical activity | | | Adjusted for BMI and physical activity |
|---|---|---|---|---|
| | **Statistics** | **β** | $\mathbf{p_{unc}}$ | |
| IFN-γ and MI in ME/CFS participants (n = 87) vs. healthy participants (n = 46) | | | | |
| Model effects | | | | |
| Group | $F(1,128) = 0.36$ | 0.054 | 0.55 | |
| IFN-γ | $F(1,128) = 0.32$ | -0.052 | 0.57 | |
| Group x IFN-γ | $F(1,128) = 1.93$ | -0.13 | 0.17 | |
| IL-6 and MI in ME/CFS participants (n = 87) vs. healthy participants (n = 46) | | | | |
| Model effects | | | | |
| Group | $F(1,128) = 0.11$ | 0.030 | 0.74 | |
| IL-6 | $F(1,128) = 0.019$ | -0.012 | 0.89 | |
| Group x IL-6 | $F(1,128) = 1.95$ | -0.12 | 0.17 | |
| TNF-α and MI in ME/CFS participants (n = 87) vs. healthy participants (n = 46) | | | | |
| Model effects | | | | |
| Group | $F(1,128) = 0.090$ | 0.027 | 0.76 | |
| TNF-α | $F(1,128) = 0.29$ | -0.049 | 0.59 | |
| Group x TNF-α | $F(1,128) = 0.27$ | -0.047 | 0.61 | |
| hsCRP and MI in ME/CFS participants (n = 87) vs. healthy participants (n = 46) | | | | |
| Model effects | | | | |
| Group | $F(1,128) = 0.15$ | 0.033 | 0.70 | |
| hsCRP | $F(1,128) = 2.63$ | 0.14 | 0.11 | |
| Group x hsCRP | $F(1,128) = 4.11$ | -0.18 | **0.045** | $F(1,126) = 3.50$, $β = -0.17$, $p = 0.064$ |

| **Variables** | Not adjusted for BMI and physical activity | | | Adjusted for BMI and physical activity |
|---|---|---|---|---|
| | **Statistics** | **β** | $\mathbf{p_{unc}}$ | |
| IFN-γ and MI in ME/CFS participants (n = 87) vs. healthy participants (n = 46) | | | | |
| Within group effects | | | | |
| ME/CFS participants | $F(1,84) = 9.28$ | 0.30 | **0.003** | $F(1,82) = 6.74$, $β = 0.28$, $p = \mathbf{0.011}$ |
| Healthy participants | $F(1,43) = 0.047$ | -0.033 | 0.83 | $F(1,41) = 0.041$, $β = -0.032$, $p = 0.84$ |
| IFN-γ and tCho in ME/CFS participants (n = 87) vs. healthy participants (n = 46) | | | | |
| Model effects | | | | |
| Group | $F(1,128) = 2.15$ | 0.11 | 0.15 | |
| IFN-γ | $F(1,128) = 0.31$ | 0.044 | 0.58 | |
| Group x IFN-γ | $F(1,128) = 1.90$ | -0.11 | 0.17 | |
| IL-6 and tCho in ME/CFS participants (n = 87) vs. healthy participants (n = 46) | | | | |
| Model effects | | | | |
| Group | $F(1,128) = 1.89$ | 0.11 | 0.17 | |
| IL-6 | $F(1,128) = 0.62$ | -0.062 | 0.43 | |
| Group x IL-6 | $F(1,128) = 0.067$ | 0.020 | 0.80 | |
| TNF-α and tCho in ME/CFS participants (n = 87) vs. healthy participants (n = 46) | | | | |
| Model effects | | | | |
| Group | $F(1,128) = 2.03$ | 0.11 | 0.16 | |
| TNF-α | $F(1,128) = 0.23$ | -0.038 | 0.63 | |
| Group x TNF-α | $F(1,128) = 0.73$ | 0.067 | 0.39 | |
| hsCRP and tCho in ME/CFS participants (n = 87) vs. healthy participants (n = 46) | | | | |
| Model effects | | | | |
| Group | $F(1,128) = 2.52$ | 0.12 | 0.12 | |

| **Variables** | Not adjusted for BMI and physical activity | | | Adjusted for BMI and physical activity |
| --- | --- | --- | --- | --- |
| | **Statistics** | **β** | $\mathbf{p_{unc}}$ | |
| IFN-γ and MI in ME/CFS participants (n = 87) vs. healthy participants (n = 46) | | | | |
| hsCRP | $F(1,128) = 0.62$ | -0.06 | 0.43 | |
| Group x hsCRP | $F(1,128) = 2.97$ | -0.13 | 0.087 | |
| IFN-γ and $V_T$ in ME/CFS participants (n = 30) | | | | |
| Model effects $V_T$ LC1 | | | | |
| IFN-γ | $F(1,27) = 0.41$ | 0.097 | 0.53 | |
| Model effects $V_T$ LC2 | | | | |
| IFN-γ | $F(1,27) = 0.56$ | -0.14 | 0.46 | |
| IL-6 and $V_T$ in ME/CFS participants (n = 30) | | | | |
| Model effects $V_T$ LC1 | | | | |
| IL-6 | $F(1,27) = 1.06$ | -0.15 | 0.31 | |
| Model effects $V_T$ LC2 | | | | |
| IL-6 | $F(1,27) = 0.017$ | 0.025 | 0.90 | |
| TNF-α and $V_T$ in ME/CFS participants (n = 30) | | | | |
| Model effects $V_T$ LC1 | | | | |
| TNF-α | $F(1,27) = 0.003$ | 0.009 | 0.95 | |
| Model effects $V_T$ LC2 | | | | |
| TNF-α | $F(1,27) = 0.24$ | -0.094 | 0.63 | |
| hsCRP and $V_T$ in ME/CFS participants (n = 30) | | | | |

| **Variables** | Not adjusted for BMI and physical activity | | | Adjusted for BMI and physical activity |
|---|---|---|---|---|
| | **Statistics** | **β** | $\mathbf{p_{unc}}$ | |
| IFN-γ and MI in ME/CFS participants (n = 87) vs. healthy participants (n = 46) | | | | |
| Model effects $V_T$ LC1 | | | | |
| hsCRP | $F(1,27) = 0.12$ | 0.058 | 0.73 | |
| Model effects $V_T$ LC2 | | | | |
| hsCRP | $F(1,27) = 8.75$ | 0.54 | **0.006** | $F(1,25) = 5.67$; $β = 0.48$; p = **0.025** |
| IFN-γ and $K_1$ in ME/CFS participants (n = 30) | | | | |
| Model effects $K_1$ LC 1 | | | | |
| IFN-γ | $F(1,27) = 0.051$ | 0.040 | 0.82 | |
| IL-6 and $K_1$ in ME/CFS participants (n = 30) | | | | |
| Model effects $K_1$ LC 1 | | | | |
| IL-6 | $F(1,27) = 0.089$ | -0.05 | 0.77 | |
| TNF-α and $K_1$ in ME/CFS participants (n = 30) | | | | |
| Model effects $K_1$ LC 1 | | | | |
| TNF-α | $F(1,27) = 2.03$ | 0.24 | 0.17 | |
| hsCRP and $K_1$ in ME/CFS participants (n = 30) | | | | |
| Model effects $K_1$ LC 1 | | | | |
| hsCRP | $F(1,27) = 1.10$ | 0.20 | 0.30 | |

Associations were evaluated with linear regression analyses. Additional explanatory models were adjusted for BMI and physical activity. For the association between $K_1$ and hsCRP, a Bayes factor was computed to quantify evidence for the null hypothesis ($BF_{10} = 0.21$). hsCRP = high-sensitivity C-reactive protein, IFN-γ= interferon-γ, IL-6= interleukin-6, TNF-α= tumor necrosis factor-α, MRS = magnetic resonance spectroscopy, tCho = total choline, MI = myo-inositol, TSPO-PET = translocator protein-positron emission tomography, $V_T$ = total distribution volume, LC = latent construct, $K_1$ = plasma-to-brain tracer influx parameter, β = standardized regression coefficient

**Supplemental Table 21. Comparisons of the demographic distributions between ME/CFS participants who met and those who did not meet the 2015 Institute of Medicine (IOM) criteria.**

| Participant characteristics | Bayesian statistics (Bayes factor 10) | Frequentist statistics (p statistics) | Effect size |
| --- | --- | --- | --- |
| Age (years ) | 0.38 | 0.25 | |
| BMI ($kg/m^2$ ) | 0.21 | 0.98 | |
| Sex | | 0.52 | |
| Education degree | | 0.64 | |
| Working status | | 0.15 | |
| Economic status | | **0.003** | V = 0.37 |
| Current smokers | | 0.39 | |
| Does intentional physical activity (self-reported) | | 0.73 | |
| Self-reported physical activity (h/week ) | 0.78 | 0.12 | |
| Self-reported sitting down (h/week ) | 0.27 | 0.48 | |
| Self-reported lying down (h/week ) | 0.44 | 0.092 | |
| 2010 ACR diagnosis Fibromyalgia | | 0.11 | |
| Rome IV diagnosis IBS | | 0.77 | |
| ME/CFS cases in family (self-reported) | | 0.27 | |
| ME/CFS start symptoms in general (#months ago ) | 1.05 | 0.060 | |
| ME/CFS start fatigue (#months ago ) | 0.82 | 0.083 | |
| CFS symptom initiation (gradually or acute) | | 0.11 | |
| TSPO polymorphism (only for PET subgroup) | | 0.82 | |
| Alcohol units/day | 0.25 | 0.55 | |
| Smoking present units/day | 0.36 | 0.28 | |
| Smokers in the past (n(%)) | | 0.95 | |
| Smoking past duration (years ) | 0.22 | 0.78 | |
| Smoking past units/day | 0.26 | 0.47 | |
| Number of SARS-CoV-2 infections | | 0.85 | |
| Vaccination number | | 0.71 | |
| Has had COVID-19 in the past | | 0.72 | |
| **COVID-19 follow-up (% of subjects who have had COVID)** | | | |
| Symptoms related to COVID-19 | | 0.71 | |
| COVID-19 severity of first infection | | 0.80 | |

Bayesian ANOVAs were only performed on continuous variables. ACR = American College of Rheumatology, IBS = irritable bowel syndrome, TSPO = translocator protein

**Supplemental Table 22. Comparison of the MINI results between ME/CFS participants who met and those who did not meet the 2015 Institute of Medicine (IOM) criteria.**

| MINI diagnostics | Bayesian statistics (Bayes factor 10) | Frequentist statistics (p statistics) |
|---|---|---|
| (Secondary) Depressive Episode Current | | 0.70 |
| Depressive Episode Past - Single | | 0.37 |
| Depressive Episode Past - Recurrent | | 0.075 |
| Manic/Hypomanic Episode Current | | > 0.99 |
| Manic/Hypomanic Episode Past | | > 0.99 |
| Social Anxiety Disorder (SAD) | | 0.70 |
| Social Anxiety Disorder (SAD) - Performance only | | 0.34 |
| Panic Disorder (PD) Current | | 0.34 |
| Panic Disorder (PD) Past | | 0.86 |
| Panic Attacks without Panic Disorder (PD) | | 0.33 |
| Agoraphobia | | 0.17 |
| Generalized Anxiety Disorder (GAD) | | 0.53 |
| Obsessive Compulsive Disorder (OCD) | | 0.17 |
| Post-Traumatic Stress Disorder (PTSD) with delayed expression | | 0.58 |
| Post-Traumatic Stress Disorder (PTSD) with dissociative symptoms | | > 0.99 |
| Acute Stress Disorder (ASD) | | 0.16 |
| Attention-Deficit/Hyper Activity Disorder (ADHD) - Combined presentation | | 0.29 |
| Attention-Deficit/Hyper Activity Disorder (ADHD) - Predominantly inattentive presentation | | 0.62 |
| Attention-Deficit/Hyper Activity Disorder (ADHD) - Predominantly hyperactive/impulsive presentation | | > 0.99 |
| Anorexia Nervosa - Restricting Type | | 0.34 |
| Anorexia Nervosa - Binge eating/purging type | | > 0.99 |
| Bulimia Nervosa | | > 0.99 |
| Alcohol Use Disorder - In sustained remission | | 0.17 |
| Psychotic Disorders | | > 0.99 |

Bayesian ANOVAs were not performed on count data.

**Supplemental Table 23. Comparison of the symptom and health questionnaire data between the ME/CFS participants who met and those who did not meet the 2015 Institute of Medicine (IOM) criteria.**

| Questionnaires | Bayesian statistics (Bayes factor 10) | Frequentist statistics (p statistics) | Effect size ($\eta p^2$) |
| --- | --- | --- | --- |
| GAD-7 | 0.27 | 0.48 | |
| PHQ-9 | 1.3 | 0.04 | |
| PHQ-15 | 0.57 | 0.14 | |
| CTQ Total | 0.22 | 0.78 | |
| PANAS Negative Affect | 0.81 | 0.08 | |
| PANAS Positive Affect | 0.31 | 0.35 | |
| FMPS Total | 0.31 | 0.36 | |
| FMPS Worry about error | 0.22 | 0.74 | |
| FMPS Personal standards | 0.22 | 0.88 | |
| FMPS Expectations | 0.26 | 0.50 | |
| FMPS Critic Parents | 0.43 | 0.21 | |
| FMPS Doubts | 0.25 | 0.52 | |
| FMPS Organisation | 0.21 | 0.95 | |
| ISAQ F1 | 0.75 | 0.91 | |
| ISAQ F2 | 0.21 | 0.093 | |
| SF36 Sum Physic | 2.42 | **0.023** | 0.050 |
| SF36 Sum Emo | 12.68 | **0.002** | 0.083 |
| CIS-20 Total | 4.14 | **0.011** | 0.061 |
| CIS-20 Subjective Fatigue | 2.615 | **0.018** | 0.052 |
| CIS-20 Concentration | 1.9 | **0.027** | 0.046 |
| CIS-20 Motivation | 0.42 | 0.22 | |
| CIS-20 Physical Activity | 1.04 | 0.060 | |
| Trauma Score | 0.95 | 0.068 | |
| Trauma impact/score | 0.88 | 0.077 | |
| NCP-q | 0.22 | 0.74 | |

Frequentist and Bayesian ANOVAs were applied. CIS-20=Checklist Individual Strength-20, CTQ=Childhood Trauma Questionnaire, FMPS=Frost Multidimensional Perfectionism Scale, GAD-7=Generalized Anxiety Disorder-7, ISAQ= Interoceptive Sensitivity and Attention Questionnaire, NCP-q= Need for Controllability and Predictability questionnaire, PANAS= Positive and Negative Affect Schedule, PHQ-9= Patient Health Questionnaire-9, PHQ-15=Patient Health Questionnaire-15, SF-36=36-Item Short Form Health Survey, TEC=Traumatic Experience Checklist

**Supplemental Table 24. Differences in laboratory and ambulatory cognitive and physical fatigue measures between ME/CFS participants who met and those who did not meet the 2015 Institute of Medicine (IOM) criteria.**

| Variables | Bayesian statistics (Bayes factor 10) | Frequentist statistics (p statistics) | Effect size ($\eta p^2$) |
| --- | --- | --- | --- |
| Laboratory-based cognitive fatigue measures | | | |
| Diagnosis | 0.23 | 0.058 | |
| Diagnosis x time | 0.013 | 0.38 | |
| Laboratory-based physical fatigue measures | | | |
| Diagnosis | 3.21 | **0.009** | 0.065 |
| Diagnosis x time | 0.021 | 0.95 | |
| Ambulatory cognitive fatigue measures | | | |
| Diagnosis | 0.4 | 0.66 | |
| Diagnosis x time | 0.023 | 0.40 | |
| Ambulatory physical fatigue measures | | | |
| Diagnosis | 0.58 | 0.13 | |
| Diagnosis x time | 0.001 | 0.55 | |

Frequentist analyses were performed with marginal linear mixed model analyses, and Bayesian analyses with repeated-measures ANOVAs.

**Supplemental Table 25. Differences in the systemic inflammatory outcomes at T1, T2, and T3 and the general health blood results between ME/CFS participants who met and those who did not meet the 2015 Institute of Medicine (IOM) criteria.**

| Variables | Bayesian statistics (Bayes factor 10) | Frequentist statistics (p statistics) | $q_{FDR}$ | Effect size ($\eta p^2$) |
| --- | --- | --- | --- | --- |
| Baseline (T1) | | | | |
| Whole model | | 0.65 | | |
| hsCRP | 0.22 | 0.79 | 0.79 | |
| IFN-γ | 0.29 | 0.41 | 0.65 | |
| IL-10 | 0.36 | 0.27 | 0.65 | |
| IL-6 | 0.72 | 0.10 | 0.65 | |
| IL-8 | 0.25 | 0.54 | 0.65 | |
| TNF-α | 0.25 | 0.56 | 0.65 | |
| TGF-β1 | 0.25 | 0.53 | 0.65 | |
| Post scanning (T2) | | | | |
| Whole model | | 0.56 | | |
| hsCRP | 0.49 | 0.18 | 0.60 | |
| IFN-γ | 0.93 | 0.073 | 0.51 | |
| IL-10 | 0.25 | 0.60 | 0.89 | |
| IL-6 | 0.22 | 0.94 | 0.96 | |
| IL-8 | 0.39 | 0.26 | 0.60 | |
| TNF-α | 0.24 | 0.64 | 0.89 | |
| TGF-β1 | 0.22 | 0.96 | 0.96 | |
| Post ECG, MAST, and fatigue induction (T3) | | | | |
| Whole model | | 0.18 | | |
| hsCRP | 0.22 | 0.82 | 0.91 | |
| IFN-γ | 1.65 | **0.033** | 0.23 | 0.044 |
| IL-10 | 0.22 | 0.90 | 0.91 | |
| IL-6 | 0.30 | 0.40 | 0.73 | |
| IL-8 | 0.29 | 0.42 | 0.73 | |
| TNF-α | 0.44 | 0.21 | 0.73 | |

| **Variables** | **Bayesian statistics (Bayes factor 10)** | **Frequentist statistics (p statistics)** | **$q_{FDR}$** | **Effect size ($\eta p^2$)** |
|---|---|---|---|---|
| TGF-β1 | 0.22 | 0.77 | 0.91 | |
| General health markers | | | | |
| Whole model | | 0.27 | | |
| Neutrophil/lymphocyte ratio (number/L) | 0.51 | 0.16 | 0.90 | |
| Platelet/lymphocyte ratio (%) | 0.32 | 0.34 | 0.90 | |
| Blood glucose (mg/dL) | 0.22 | 0.87 | 0.90 | |
| Antibody-synthesizing lymphocytes (number) | 0.36 | 0.28 | 0.90 | |
| Reactive lymphocytes (number) | 0.22 | 0.95 | 0.95 | |
| Basophils (number/L) | 0.23 | 0.69 | 0.90 | |
| Eosinophils (number/L) | 0.52 | 0.16 | 0.90 | |
| Lymphocytes (number/L) | 0.82 | 0.084 | 0.87 | |
| Monocytes (number/L) | 0.42 | 0.22 | 0.90 | |
| Neutrophils (number/L) | 0.22 | 0.87 | 0.90 | |
| Immature granulocytes (number) | 0.22 | 0.83 | 0.90 | |
| Albumin (g/L) | 0.26 | 0.52 | 0.90 | |
| Erythrocyte sedimentation rate (mm/h) | 0.22 | 0.83 | 0.90 | |
| Creatine kinase (U/L) | 0.30 | 0.38 | 0.90 | |
| Alpha 1-globulin (g/L) | 0.23 | 0.74 | 0.90 | |
| Alpha 2-globulin (g/L) | 0.27 | 0.47 | 0.90 | |
| Beta-globulin (g/L) | 0.32 | 0.34 | 0.90 | |
| Gamma-globulin (g/L) | 0.25 | 0.54 | 0.90 | |
| Ferritin (µg/L) | 0.23 | 0.72 | 0.90 | |
| HDL-Cholesterol (mg/dL) | 5.38 | **0.008** | 0.24 | 0.068 |
| Hemoglobin (g/dL) | 0.22 | 0.78 | 0.90 | |
| LDL-Cholesterol (mg/dL) | 0.22 | 0.83 | 0.90 | |
| Neutrophil Granularity Intensity (SI) | 0.44 | 0.20 | 0.90 | |
| Neutrophil-Reactive Index (FI) | 0.26 | 0.51 | 0.90 | |

| **Variables** | **Bayesian statistics (Bayes factor 10)** | **Frequentist statistics (p statistics)** | **$q_{FDR}$** | **Effect size ($\eta p^2$)** |
| --- | --- | --- | --- | --- |
| Non-HDL-Cholesterol (mg/dL) | 0.25 | 0.56 | 0.90 | |
| Plateletcrit (%) | 0.30 | 0.40 | 0.90 | |
| Triglycerides (mg/dL) | 0.90 | 0.074 | 0.87 | |
| Urea (mg/dL) | 0.23 | 0.72 | 0.90 | |
| Vitamin B12 (ng/L) | 0.23 | 0.67 | 0.90 | |
| White blood cell count (number/L) | 0.38 | 0.26 | 0.90 | |
| Hematocrit | 0.25 | 0.56 | 0.90 | |

Frequentist statistics were performed with four one-way MANOVAs and follow-up ANOVAs with Storey's positive FDR correction. Bayesian analyses were performed with ANOVAs. hsCRP=high-sensitivity C-reactive protein

**Supplemental Table 26. Group differences in self-reported stress, pain, and discomfort ratings and salivary cortisol levels during the Maastricht Acute Stress Test (MAST), in ambulatory self-reported stress levels, and in autonomic variables between participants who met and those who did not meet the 2015 Institute of Medicine (IOM) criteria.**

| Variables | Bayesian statistics (Bayes factor 10) | Frequentist statistics (p statistics) | $q_{FDR}$ |
| --- | --- | --- | --- |
| Self-reported stress MAST | | | |
| Diagnosis | 0.69 | 0.65 | |
| Diagnosis x Time | 2.42 | **0.043** | |
| Cortisol response MAST | | | |
| Diagnosis | 0.36 | 0.58 | |
| Diagnosis x Time | 0.26 | 0.27 | |
| Ambulatory self-reported stress measures | | | |
| Diagnosis | 0.37 | 0.30 | |
| Diagnosis x Time | 2.23 x 10^(-4) | 0.055 | |
| HR, HRV baseline | | | |
| HR | 0.22 | 0.94 | 0.94 |
| HRV | 0.22 | 0.81 | 0.94 |
| HR during PASAT | | | |
| Diagnosis | 0.46 | 0.23 | |
| Diagnosis x Time | 0.19 | 0.96 | |
| HRV during PASAT | | | |
| Diagnosis | 0.45 | 0.60 | |
| Diagnosis x Time | 0.054 | 0.17 | |

Baseline heart rate (HR) and heart rate variability (HRV) measures were analyzed with ANOVAs in both frequentist and Bayesian analyses. Other variables were analyzed with marginal linear mixed model analyses (frequentist) and repeated-measures ANOVAs (Bayesian). PASAT = Paced Auditory Serial Addition Test

**Supplemental Table 27. Differences in negative affect (NA) measured during the Montreal Imaging Stress Task (MIST) between ME/CFS participants who met and those who did not meet the 2015 Institute of Medicine (IOM) criteria.**

| Variables | Bayesian statistics (Bayes factor 10) | Frequentist statistics (p statistics) |
| --- | --- | --- |
| MIST NA | | |
| Diagnosis | 0.29 | 0.84 |
| Diagnosis x time | 0.17 | 0.33 |

Frequentist analyses were performed with marginal linear mixed model analyses and Bayesian analyses with repeated-measures ANOVAs. Analyses were adjusted for scanner type.

**Supplemental Table 28. Differences in the individual region of interest (ROI)-based analyses comparing stress-related brain activity during the Montreal Imaging Stress Task (MIST) between ME/CFS participants who met and those who did not meet the 2015 Institute of Medicine (IOM) criteria.**

| ROI area | Bayesian statistics (Bayes factor 10) | $p_{unc}$ | $q_{FDR}$ | Effect size (Cohen's d) |
| --- | --- | --- | --- | --- |
| Whole model | | 0.93 | | |
| Amygdala left | 0.73 | 0.57 | 0.95 | 0.14 |
| Amygdala right | 0.26 | 0.51 | 0.95 | -0.17 |
| Thalamus left | 0.18 | 0.95 | 0.95 | 0.017 |
| Thalamus right | 0.25 | 0.54 | 0.95 | 0.16 |
| anterior insula left | 0.14 | 0.74 | 0.95 | -0.084 |
| anterior insula right | 0.17 | 0.89 | 0.95 | 0.035 |
| IFG/vlPFC left | 0.46 | 0.36 | 0.95 | -0.23 |
| IFG/vlPFC right | 0.21 | 0.65 | 0.95 | -0.12 |

Statistical significance was evaluated with a one-way MANOVA and ROI-based ANOVAs. Storey's positive FDR correction was applied on the ANOVA outcomes. Bayesian analyses were performed with ANOVAs. All analyses were adjusted for scanner type.

**Supplemental Table 29. Results of the Bayesian statistics ($BF_{10} > 10$) for the whole-brain, voxel-wise general linear model (GLM) analysis across all gray matter voxels, comparing stress-related brain activity during the Montreal Imaging Stress Task (MIST) between ME/CFS participants who met and those who did not meet the 2015 IOM criteria.**

Positive Effects

| Region | Volume | MNI coordinates (X Y Z) | | | Max 2lnBF | max $BF_{10}$ | Atlas label | Coverage by label (%) | Atlas regions covered | Region index |
|---|---|---|---|---|---|---|---|---|---|---|
| Ctx_8C_R | 280 | 48 | 16 | 36 | 8.7515 | 79.501 | Area 8C (Right) | 80 | 0 | 7 |
| Ctx_IP2_L | 200 | -35 | -59 | 40 | 10.657 | 206.09 | Area IntraParietal 2 (Left) | 64 | 0 | 8 |
| Ctx_LO2_R | 120 | 42 | -87 | 4 | 8.2449 | 61.711 | Area Lateral Occipital 2 (Right) | 60 | 0 | 5 |
| Ctx_TE2p_R | 136 | 52 | -29 | -27 | 9.1651 | 97.764 | Area TE2 posterior (Right) | 94 | 0 | 3 |
| Ctx_TGd_L | 296 | -31 | 12 | -29 | 12.769 | 592.56 | Area TG dorsal (Left) | 92 | 0 | 2 |
| Ctx_24dd_L | 448 | -9 | -21 | 52 | 19.869 | 20627 | Dorsal Area 24d (Left) | 86 | 0 | 9 |
| Thal_PuI_R | 376 | 22 | -31 | 4 | 13.903 | 1044.9 | Pulvinar_inferior_(right) | 36 | 1 | 6 |
| Cblm_VIIIb_L | 136 | -13 | -51 | -57 | 11.624 | 334.36 | Region 20 from SUIT_Cerebellum_MNI152NLin2009cAsym | 65 | 0 | 1 |
| Ctx_V3_L | 328 | -25 | -101 | 2 | 8.3471 | 64.945 | third visual area (Left) | 34 | 0 | 4 |

All analyses were adjusted for scanner type.

**Supplemental Table 30. Differences in total distribution volume ($V_T$) and $K_1$ between ME/CFS participants who met and who did not meet the 2015 Institute of Medicine (IOM) criteria.**

| Variables | Bayesian statistics (Bayes factor 10) | Frequentist statistics (p statistics) | $q_{FDR}$ |
| --- | --- | --- | --- |
| $V_T$ ROI | | | |
| Whole model | | 0.24 | |
| pINS L | 0.37 | 0.69 | 0.88 |
| pINS R | 0.80 | 0.21 | 0.75 |
| Tha L | 0.39 | 0.62 | 0.88 |
| Tha R | 0.34 | 0.88 | 0.92 |
| Hipp L | 0.35 | 0.92 | 0.92 |
| Hipp R | 0.43 | 0.55 | 0.88 |
| aINS L | 0.39 | 0.64 | 0.88 |
| aINS R | 0.86 | 0.14 | 0.75 |
| S1 L | 0.84 | 0.10 | 0.75 |
| S1 R | 0.34 | 0.65 | 0.88 |
| aMCC L | 0.35 | 0.62 | 0.88 |
| aMCC R | 1.72 | 0.20 | 0.75 |
| sgACC L | 0.50 | 0.35 | 0.88 |
| sgACC R | 0.39 | 0.85 | 0.92 |
| $K_1$ ROI | | | |
| Whole model | | 0.26 | |
| pINS L | 0.42 | 0.52 | 0.99 |
| pINS R | 0.33 | 0.96 | 0.99 |
| Tha L | 0.35 | 0.83 | 0.99 |
| Tha R | 0.38 | 0.97 | 0.99 |
| Hipp L | 0.89 | 0.21 | 0.99 |
| Hipp R | 0.52 | 0.50 | 0.99 |
| aINS L | 0.29 | 0.84 | 0.99 |
| aINS R | 0.40 | 0.44 | 0.99 |
| S1 L | 0.33 | 0.59 | 0.99 |
| S1 R | 0.33 | 0.99 | 0.99 |
| aMCC L | 0.37 | 0.83 | 0.99 |
| aMCC R | 0.33 | 0.92 | 0.99 |
| sgACC L | 0.79 | 0.16 | 0.99 |
| sgACC R | 0.33 | 0.77 | 0.99 |

Frequentist statistics were performed with MANOVA and follow-up ANOVAs, adjusted for translocator protein (TSPO) binding affinity and corrected for multiple comparisons with Storey's positive FDR. Bayesian analyses were performed with ANOVAs adjusted for TSPO binding affinity. aINS= anterior insula, aMCC= anterior midcingulate cortex, Hipp= hippocampus, pINS= posterior insula, sgACC= subgenual anterior cingulate cortex, S1= primary somatosensory cortex, Tha= thalamus

**Supplemental Table 31. Group differences between ME/CFS participants who met and who did not meet the 2015 Institute of Medicine (IOM) criteria in the main and exploratory metabolites assessed with magnetic resonance spectroscopy (MRS).**

| **Variables** | **Bayesian statistics (Bayes factor 10)** | **Frequentist statistics (p statistics)** | $\mathbf{q_{FDR}}$ |
| --- | --- | --- | --- |
| Main metabolites | | | |
| MI | 0.33 | 0.31 | 0.31 |
| tCho | 0.61 | 0.18 | 0.31 |
| Exploratory metabolites | | | |
| tNAA | 0.24 | 0.72 | 0.78 |
| Glx | 0.27 | 0.78 | 0.78 |

Group differences were evaluated with frequentist and Bayesian ANOVAs, adjusted for scanner type. MI = Myo-inositol, tCho = total choline, Glx = glutamate/glutamine, tNAA = total N-acetylaspartate

### STROBE Statement—Checklist of items that should be included in reports of *case-control studies*

| | Item No | Recommendation |
|---|---|---|
| **Title and abstract** | 1 | (*a*) Indicate the study’s design with a commonly used term in the title or the abstract |
| | | (*b*) Provide in the abstract an informative and balanced summary of what was done and what was found |
| **Introduction** | | |
| Background/rationale | 2 | Explain the scientific background and rationale for the investigation being reported |
| Objectives | 3 | State specific objectives, including any prespecified hypotheses |
| **Methods** | | |
| Study design | 4 | Present key elements of study design early in the paper |
| Setting | 5 | Describe the setting, locations, and relevant dates, including periods of recruitment, exposure, follow-up, and data collection |
| Participants | 6 | (*a*) Give the eligibility criteria, and the sources and methods of case ascertainment and control selection. Give the rationale for the choice of cases and controls |
| | | (*b*) For matched studies, give matching criteria and the number of controls per case |
| Variables | 7 | Clearly define all outcomes, exposures, predictors, potential confounders, and effect modifiers. Give diagnostic criteria, if applicable |
| Data sources/ measurement | 8* | For each variable of interest, give sources of data and details of methods of assessment (measurement). Describe comparability of assessment methods if there is more than one group |
| Bias | 9 | Describe any efforts to address potential sources of bias |
| Study size | 10 | Explain how the study size was arrived at |
| Quantitative variables | 11 | Explain how quantitative variables were handled in the analyses. If applicable, describe which groupings were chosen and why |
| Statistical methods | 12 | (*a*) Describe all statistical methods, including those used to control for confounding |
| | | (*b*) Describe any methods used to examine subgroups and interactions |
| | | (*c*) Explain how missing data were addressed |
| | | (*d*) If applicable, explain how matching of cases and controls was addressed |
| | | (*e*) Describe any sensitivity analyses |
| **Results** | | |
| Participants | 13* | (a) Report numbers of individuals at each stage of study—eg numbers potentially eligible, examined for eligibility, confirmed eligible, included in the study, completing follow-up, and analysed |
| | | (b) Give reasons for non-participation at each stage |
| | | (c) Consider use of a flow diagram |
| Descriptive data | 14* | (a) Give characteristics of study participants (eg demographic, clinical, social) and information on exposures and potential confounders |
| | | (b) Indicate number of participants with missing data for each variable of interest |
| Outcome data | 15* | Report numbers in each exposure category, or summary measures of exposure |
| Main results | 16 | (*a*) Give unadjusted estimates and, if applicable, confounder-adjusted estimates and their precision (eg, 95% confidence interval). Make clear which confounders were adjusted for and why they were included |
| | | (*b*) Report category boundaries when continuous variables were categorized |
| | | (*c*) If relevant, consider translating estimates of relative risk into absolute risk for a meaningful time period |
| Other analyses | 17 | Report other analyses done—eg analyses of subgroups and interactions, and sensitivity analyses |
| **Discussion** | | |
| Key results | 18 | Summarise key results with reference to study objectives |
| Limitations | 19 | Discuss limitations of the study, taking into account sources of potential bias or imprecision. Discuss both direction and magnitude of any potential bias |
| Interpretation | 20 | Give a cautious overall interpretation of results considering objectives, limitations, multiplicity of analyses, results from similar studies, and other relevant evidence |
| Generalisability | 21 | Discuss the generalisability (external validity) of the study results |
| **Other information** | | |
| Funding | 22 | Give the source of funding and the role of the funders for the present study and, if applicable, for the original study on which the present article is based |

*Give information separately for cases and controls.

**Note:** An Explanation and Elaboration article discusses each checklist item and gives methodological background and published examples of transparent reporting. The STROBE checklist is best used in conjunction with this article (freely available on the Web sites of PLoS Medicine at http://www.plosmedicine.org/, Annals of Internal Medicine at http://www.annals.org/, and Epidemiology at http://www.epidem.com/). Information on the STROBE Initiative is available at http://www.strobe-statement.org.

Not applicable: item 12d, healthy participants were frequency-matched to the sex, age, and education distributions of ME/CFS participants (no individual matching); item 16c, no risk estimates were computed.
